# Anthropometric age acceleration, sociodemographic and cardiometabolic determinants of aging in Mexican adults: A prospective analysis of 146,000 participants

**DOI:** 10.64898/2026.12.21.26371193

**Authors:** Carlos A. Fermín-Martínez, Jerónimo Perezalonso-Espinosa, Juan Pablo Díaz-Sánchez, Sara García-González, Karime Berenice Carrillo-Herrera, Leslie Alitzel Cabrera Quintana, Neftali Eduardo Antonio-Villa, Luis Miguel Gutiérrez-Robledo, Jacqueline A. Seiglie, Carmen García-Peña, Pablo Kuri-Morales, Roberto Tapia-Conyer, Jaime Berumen, Jesus Alegre-Díaz, Diego Aguilar-Ramirez, Omar Yaxmehen Bello-Chavolla

**Author notes:** CORRESPONDENCE: Omar Yaxmehen Bello-Chavolla. Research Division. Instituto Nacional de Geriatría. Anillo Perif. 2767, San Jerónimo Lídice, La Magdalena Contreras, 10200, Mexico City, Mexico., Diego Aguilar-Ramirez. Clinical Trial Service Unit and Epidemiological Studies Unit, Nuffield Department of Population Health, University of Oxford, Oxford, UK. Joint Last authorship (Jesus Alegre-Díaz, Diego Aguilar-Ramirez, Omar Yaxmehen Bello-Chavolla).

## Abstract

**BACKGROUND:** Developing accessible metrics to capture biological age (BA) beyond chronological age (CA) is imperative to identify factors influencing accelerated aging.

**AIMS:** To assess the predictive value of age acceleration for mortality and long-term health outcomes and to identify factors associated with age acceleration among Mexican adults.

**METHODS:** We analyzed data from 146,820 adults from Mexico City recruited in 1998-2004, and 7,346 survivors resurveyed in 2015-2019. We used AnthropoAgeAccel as an anthropometry-based proxy of age acceleration. Cox models were used to evaluate the association of AnthropoAgeAccel with mortality, along its added predictive value. Logistic models were used to assess odds of new-onset chronic disease and cognitive impairment at resurvey. Mixed models were used to explore factors associated with age acceleration.

**FINDINGS:** AnthropoAgeAccel was associated with all-cause mortality (HR 1.14 [95%CI 1.13-1.15]). Compared with CA, it improved mortality risk discrimination (C-statistic 0.760 [0.757-0.764] without vs. 0.764 [0.760-0.768] with AnthropoAgeAccel) and reclassification (NRI 0.16 [0.14-0.18]). AnthropoAgeAccel was most informative for hepatobiliary and respiratory mortality. Baseline AnthropoAgeAccel was linked to higher odds of new-onset hypertension, diabetes, cardiovascular, lung, kidney disease and cognitive impairment at resurvey. Living in marginalized areas, lower education, lower physical activity, longer sleep, prediabetes, diabetes and hypertension correlated with age acceleration. Persistently accelerated aging after 15 years increased subsequent mortality risk (HR 1.68 [1.42-2.00]).

**CONCLUSION:** AnthropoAgeAccel improves risk prediction beyond CA and is linked to mortality, chronic diseases and cognitive impairment in Mexican adults. Social disadvantage and cardiometabolic burden accelerate anthropometric aging. AnthropoAgeAccel is a promising BA marker to monitor individual- and population-level aging in Mexico.

## INTRODUCTION

Aging is a heterogeneous process that occurs at different rates across various human organs and systems^1^. Understanding biological and structural factors that shape aging heterogeneity is essential to uncover mechanisms linking aging to disease and mortality risk and to develop strategies aimed at extending human health span^2^. Assessment of biological age (BA) is an approach to understand differences in aging beyond chronological age (CA)^3^. Models calculating BA, often called BA clocks, have been developed to capture physiological decline and predict adverse age-related outcomes. Recent models leverage high-level multi-omic data to produce more refined, often organ or system-specific BA predictions^4–6^. Despite their growing potential as aging biomarkers, their high cost and complexity limit widespread use, particularly in low-resource settings such as Mexico^7,8^. Developing and benchmarking promising scalable BA clocks should be a primary focus of aging research^9,10^. Our group developed and validated AnthropoAge and AnthropoAgeAccel as BA metrics based on simple anthropometric measures^11,12^, representing a low-cost and practical alternative for BA assessment in the Mexican population, in which high rates of obesity, metabolic disease and social disparities warrant a large-scale characterization of biological aging.

Here, we aimed to evaluate the association between AnthropoAgeAccel and all-cause and cause-specific mortality in Mexican adults, as well as its added predictive value for correctly discriminating and reclassifying mortality risk beyond CA and conventional anthropometry. We also sought to explore whether baseline AnthropoAgeAccel is associated with the subsequent presence of cognitive impairment and chronic disease, and to identify socioeconomic, lifestyle and cardiometabolic characteristics associated with age acceleration. Lastly, we aimed to characterize how long-term shifts in accelerated aging impact body composition and mortality risk.

## METHODS

### Study design

We analyzed data from the Mexico City Prospective Study (MCPS)^13,14^, which recruited men and women aged ≥35 years residing in two contiguous Mexico City boroughs, Coyoacán and Iztapalapa, between 1998 and 2004. All participants provided written informed consent, and procedures were approved by the scientific and ethics committees of the Mexican Ministry of Health, the Mexican National Council for Science and Technology, and the University of Oxford, UK. This report adheres to the Strengthening the Reporting of Observational Studies in Epidemiology (STROBE) statement for observational studies.

### Data collection

All baseline assessments were conducted at participants’ homes, including an electronic questionnaire administered by trained nurses to collect sociodemographic, health-related, and lifestyle information. Standing height (in centimeters [cm]), weight (in kilograms [kg]), waist circumference (WC, cm), hip circumference (HC, cm), and sitting blood pressure (BP, in millimeters of mercury [mmHg]) were measured in all participants with calibrated instruments following standardized protocols. Body Mass Index (BMI) was calculated by dividing weight (kg) by squared height in meters, while the Waist-to-Height Ratio (WHtR) by dividing WC (cm) by height (cm). A non-fasting venous blood sample was collected, stored at 4 °C, separated into plasma and buffy coat aliquots, and kept for long-term storage at -150 °C. Hemoglobin A1c (HbA1c) levels were measured through a validated high-performance liquid chromatography method on HA-8180 analyzers, with calibrators traceable to International Federation of Clinical Chemistry standards^15,16^.

A follow-up survey was conducted between 2015 and 2019, including 10,143 surviving participants. This resurvey included a repeat health questionnaire, physical measurements and blood sample collection following the same procedures described above. Additional assessments comprised whole-body bioelectrical impedance analysis (BIA) with a Tanita SC-240MA body composition analyzer, and cognitive assessment using the Mini-Mental State Examination in Latin American Spanish (MMSE)^17^.

### Biological Aging Estimation using AnthropoAge and AnthropoAgeAccel

We previously developed AnthropoAge as an anthropometry-based BA metric by adapting methods described by Levine et al.^3^ AnthropoAge was trained in NHANES-III by leveraging sex-specific non-linear associations of anthropometric measures with 10-year all-cause mortality risk using Gompertz regressions^11^. A simplified version, S-AnthropoAge (hereafter referred to as AnthropoAge), uses race/ethnicity (Non-Hispanic White, Non-Hispanic Black, Hispanic/Latino, and Other), CA, BMI and WHtR to predict sex-specific mortality risk. Here, all participants were classified as Hispanic/Latino. The rationale, derivation and complete formulas for AnthropoAge are described in detail in the **Supplementary Methods**.

Because BA and CA are strongly correlated, we derived AnthropoAgeAccel, a CA-independent BA measure, by using residuals from a model regressing AnthropoAge on CA. This metric represents the difference between an individual’s BA and the BA expected for their CA, expressed in years. AnthropoAgeAccel can be interpreted as a metric of age acceleration, with values >0 indicating accelerated aging and values <0 delayed or normative aging. AnthropoAge and AnthropoAgeAccel have been validated to predict new-onset of disease, functional and cognitive decline, frailty, and all-cause and cause-specific mortality across diverse populations^12,18,19^. To facilitate their use, AnthropoAge and AnthropoAgeAccel can be estimated using the *AnthropoAgeR* R package (https://github.com/oyaxbell/AnthropoAgeR), and an online ShinyApp calculator (https://bellolab.shinyapps.io/anthropoage/).

#### Body composition at resurvey

We used anthropometric measures and whole-body BIA at resurvey to assess body composition through the following indicators: BMI, WHtR, waist-hip ratio (WHR, WC divided by HC), fat mass (kg), fat percentage (%), lean mass (kg), muscle mass (kg), bone mass (kg), water percentage (%), visceral fat index (VFI, obtained from the body composition analyzer), fat mass index (FMI, fat mass divided by squared height [kg/m^2^]), lean mass index (LMI, lean mass divided by squared height [kg/m^2^]), and the fat-to-muscle mass ratio (FMR, fat divided by muscle mass), which have been associated to mortality risk^20,21^.

### Socioeconomic status

We used education level, district of residence, and a social development index (SDI) to assess socioeconomic status (SES). Education was categorized as no formal education, primary (elementary school), secondary (middle school and high school) or tertiary education (university and postgraduate studies). District of residence includes Iztapalapa and Coyoacán, with the latter being the wealthier district. Mexico City’s SDI (2010) was obtained based on each participant’s block of residence, and measures quality and space of housing, access to health and social security, education, imperishable goods, adequate access to sanitation services (water supply, drainage), and power supply. SDI was classified as very low (<0.7), low (0.7-0.8), medium (0.8-0.9) or high (>0.9)^22,23^.

### Mortality follow-up

Participants were followed for cause-specific mortality using probabilistic linkage based on name, age, and sex, to the Mexican Epidemiological and Statistical Deaths System, an electronic death registry administered by the Ministry of Health. Causes of death on certificates are coded according to the International Classification of Diseases, Tenth Revision (ICD-10), and reviewed by clinicians blinded to baseline data to recode the underlying cause when necessary. Participant deaths were followed until September 30^th^, 2022, and classified as cardiovascular, renal, acute diabetic crisis, hepatobiliary, respiratory (including respiratory infections), infective (excluding respiratory infections), neoplastic, ill-defined/other, and external causes. Full ICD-10 codes for individual causes of death are reported in **Supplementary Table 1**.

### Statistical analyses

#### Study population

We calculated AnthropoAge and AnthropoAgeAccel in participants aged 35-99 years old with complete anthropometry and within the 0.1-99.9 sex-specific percentiles of height, weight, WC, BMI and WHtR to avoid extreme values. For mortality analyses, we further excluded participants with missing follow-up and covariates. For resurvey analyses, we excluded participants with missing bioimpedance and missing or extreme anthropometry at resurvey (**Supplementary Figures 1-2**). Analyses were conducted using R software version 4.5.1. A two-sided *p-value* <0.05 was considered evidence against the null hypothesis.

#### AnthropoAgeAccel and mortality risk

To evaluate the association of AnthropoAgeAccel with risk of all-cause and cause-specific mortality, we used sex-stratified Cox proportional hazard models adjusted for CA, district of residence, education level, SDI, alcohol consumption (never, former [not in the last year], current), smoking (never, former [quit ≥3 years ago], current), physical activity (none, <3 times/week, ≥3 times/week) and number of self-reported comorbidities (diabetes, hypertension, heart attack, stroke, peripheral artery disease, chronic kidney disease, cirrhosis, peptic ulcer, emphysema, asthma, and cancer). Results are reported as hazard ratios (HR) with 95% confidence intervals (95%CI) per 1-standard deviation (SD) higher AnthropoAgeAccel, equivalent to about 2.7 years higher BA than expected.

#### Added predictive value of AnthropoAgeAccel

To assess the extent to which AnthropoAgeAccel improves prediction of all-cause mortality beyond CA, we compared two nested Cox models: 1) model including CA, district of residence, education, SDI, smoking, alcohol consumption, physical activity and number of comorbidities, and 2) model adding AnthropoAgeAccel. We compared model discrimination using apparent Uno’s C-statistics, which account for right-censoring through inverse probability of censoring weighting^24^. Model fit was compared with the likelihood ratio test (LRT). The ability of the metric to correctly reclassify mortality risk was assessed with the continuous net reclassification improvement (NRI) adjusted for censoring (*nricens* R package^25,26^), 95%CIs were derived with bootstrap resampling (b=200). In sensitivity analyses, we tested whether AnthropoAgeAccel improves prediction over anthropometric measures in models with vs without AnthropoAgeAccel adjusted for BMI, WHtR, and WHR. Moreover, CA-, sex-, adiposity-, and SES-stratified discrimination estimates are shown.

#### AnthropoAgeAccel and health outcomes at resurvey

To understand whether accelerated aging was associated with the odds of future health outcomes, we related baseline AnthropoAgeAccel to the presence of self-reported chronic disease at resurvey, approximately 15 years later. We studied associations with hypertension, diabetes, cardiovascular disease, chronic kidney disease, cirrhosis, chronic respiratory disease, and cancer using logistic regression models adjusted for baseline CA, sex, SES and lifestyle. For each disease, analyses were restricted to participants free of each condition at baseline, with sensitivity analyses including these participants. Adjusted logistic models were also used to study sex-specific associations between baseline AnthropoAgeAccel and cognitive impairment at resurvey, defined as MMSE ≤24 based on previous validations in Latin American Spanish in Mexico City^17,27^. Analyses were restricted to participants aged 50-99 years, with a MMSE score >0, test duration between 1-30 minutes, with at least primary education^17,27^. Results are presented as odds ratios (OR) with 95%CI per 1-SD increase in AnthropoAgeAccel. Finally, we examined cross-sectional associations of MMSE scores and accelerated aging at resurvey, comparing these patterns against conventional adiposity measures.

#### Factors associated with AnthropoAgeAccel

To identify which socioeconomic, lifestyle, and cardiometabolic factors are associated with AnthropoAgeAccel, we fitted a linear mixed-effects model using measures from participants evaluated at both interviews. The outcome was AnthropoAgeAccel measured at each assessment. Models included a random intercept for participant ID to account for repeated measures, and years since baseline as a fixed effect to account for variations in time between interviews. Predictors included CA, sex, district of residence, education level, SDI category, smoking, alcohol consumption, hours slept per night (<6 hours, 6-8 hours, >8 hours), physical activity, diabetes category, hypertension category, and presence of other comorbidities. Diabetes categories included normoglycemia, prediabetes (HbA1c ≥6.0 and <6.5%, without prior diabetes diagnosis^28^), and diabetes (prior diagnosis or HbA1c ≥6.5%), further classified into treated or untreated based on self-reported use of glucose-lowering drugs. Hypertension categories included normal BP and hypertension (prior diagnosis, systolic BP ≥140 mmHg or diastolic BP ≥90 mmHg), further classified into treated or untreated based on anti-hypertensive drug use^29^. Sex, district, and SDI were treated as fixed variables, while the rest were time-varying factors measured concurrently with the outcome.

Results are presented as β coefficients (95%CIs), which represent the adjusted difference in expected AnthropoAgeAccel associated with each factor across interviews. To assess whether associations varied over time, we tested multiplicative interaction terms between significant predictors and time since baseline. As a sensitivity analysis, we fitted linear models with AnthropoAgeAccel at resurvey as the outcome and baseline AnthropoAgeAccel and risk factors as predictors to evaluate prospective associations among those starting with similar BA. Cross-sectional models in the baseline sample (n=142,984) and logistic mixed-effects models for accelerated aging were also included as sensitivity analyses to confirm observed associations (**Supplementary Methods**).

#### AnthropoAgeAccel status across assessments and subsequent mortality

To study shifts in AnthropoAgeAccel status between interviews and their impact on subsequent mortality risk and body composition profiles, we classified participants according to the presence of accelerated aging at baseline and resurvey into four groups: N-to-N (non-accelerated at both assessments), A-to-N (accelerated only at baseline), N-to-A (accelerated only at resurvey), A-to-A (accelerated at both assessments). Because AnthropoAgeAccel is calculated independently in each interview, shifts in accelerated aging status can be interpreted as relative changes compared to the contemporary population. Adjusted Cox models were used to assess subsequent mortality across groups (N-to-N as reference). BIA-measured body composition variables were also compared across groups.

## RESULTS

### Study population

Out of 159,517 MCPS participants recruited at baseline, we analyzed data from 146,820 participants with complete data. For resurvey analyses, among 10,143 resurveyed participants, we explored associations with age acceleration and studied the effect of AnthropoAgeAccel changes on body composition and mortality among 7,346 participants with complete data. Detailed overviews of participant selection for baseline and resurvey interviews are available in **Supplementary Figures 1-2**. Baseline participants were primarily women (67.2%) with a median age of 50 years, median AnthropoAge of 49 years, and median AnthropoAgeAccel of -0.31 years. **Figure 1** shows sex-specific distributions of baseline AnthropoAgeAccel and associations with anthropometric measures. Full outlines of baseline and resurvey populations are provided in **Table 1** and **Supplementary Table 2**.

**Figure 1.**
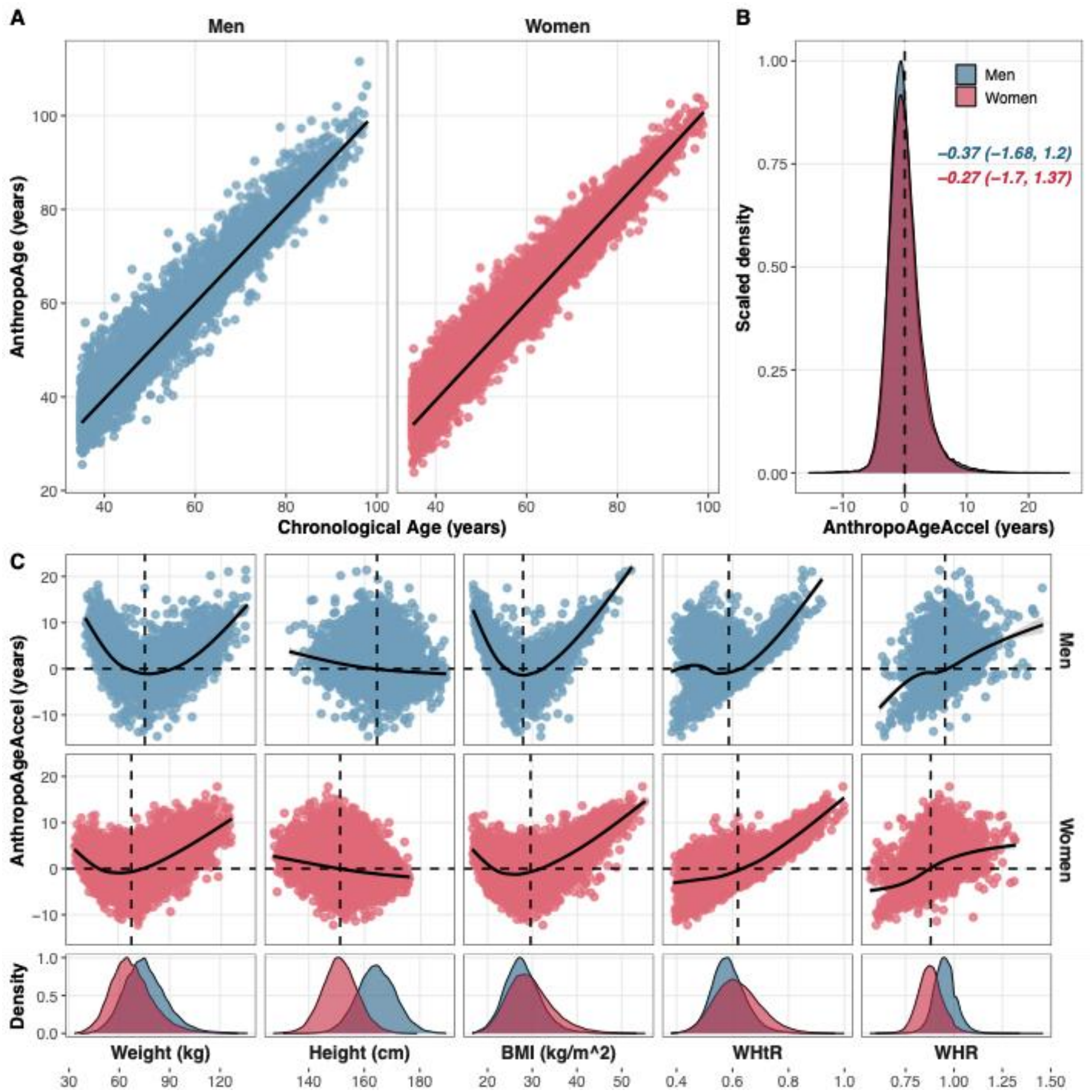
Sex-specific characterization of AnthropoAge and AnthropoAgeAccel. **A.** Sex-specific association between CA and AnthropoAge. Anthropometric age acceleration (AnthropoAgeAccel) can be conceptualized as the vertical distance from the regression line to each data point (from predicted to observed AnthropoAge); points above or below the line correspond to individuals with accelerated or non-accelerated aging, respectively. **B.** Sex-specific distribution of AnthropoAgeAccel. Labels represent median with interquartile range, values >0 indicate accelerated aging, while values ≤0, non-accelerated aging. **C.** Sex-specific distributions and non-linear associations between anthropometric measures and AnthropoAgeAccel. Vertical dotted lines indicate the mean value of each anthropometric variable, while horizontal dotted lines indicate AnthropoAgeAccel = 0.

**Table 1.** Baseline population characteristics by AnthropoAgeAccel status. Median (IQR) or percentages are shown for the overall population, and for those with non-accelerated (AnthropoAgeAccel ≤0) and accelerated aging (AnthropoAgeAccel >0).

| **Characteristic** | **Overall**<br>N = 146,820 | **Non-Accelerated**<br>N = 81,434 | **Accelerated**<br>N = 65,386 |
|---|---|---|---|
| **Chronological Age (years)** | 50 (42, 61) | 50 (42, 61) | 50 (42, 62) |
| **AnthropoAge (years)** | 49 (41, 61) | 48 (39, 59) | 52 (43, 64) |
| **AnthropoAgeAccel (years)** | -0.31 (-1.69, 1.31) | -1.53 (-2.49, -0.76) | 1.55 (0.68, 2.99) |
| **Anthropometry** |  |  |  |
| Height (cm) | 155 (149, 162) | 156 (150, 163) | 153 (148, 160) |
| Weight (kg) | 69 (61, 78) | 68 (61, 76) | 71 (61, 82) |
| Waist circumference (cm) | 94 (87, 101) | 90 (84, 95) | 101 (93, 108) |
| Hip circumference (cm) | 103 (98, 110) | 102 (97, 106) | 107 (99, 116) |
| Body Mass Index (kg/m<sup>2</sup>) | 28.4 (25.6, 31.7) | 27.7 (25.6, 29.9) | 30.4 (25.6, 34.5) |
| Waist-to-Height Ratio | 0.60 (0.55, 0.65) | 0.57 (0.54, 0.61) | 0.66 (0.60, 0.70) |
| Waist-Hip Ratio | 0.90 (0.85, 0.95) | 0.88 (0.83, 0.93) | 0.93 (0.89, 0.98) |
| **Demographic data** |  |  |  |
| Women | 67.2% | 66.2% | 68.3% |
| Iztapalapa residents | 60.8% | 58.1% | 64.3% |
| **Education level** |  |  |  |
| No formal education | 13.2% | 10.5% | 16.4% |
| Primary | 47.3% | 45.0% | 50.0% |
| Secondary | 24.4% | 26.5% | 21.8% |
| Tertiary | 15.2% | 17.9% | 11.7% |
| **Social Development Index<sup>1</sup>** |  |  |  |
| Very low | 28.9% | 26.7% | 31.7% |
| Low | 42.5% | 42.0% | 43.1% |
| Medium | 15.6% | 16.1% | 15.0% |
| High | 13.0% | 15.2% | 10.2% |
| **Smoking status** |  |  |  |
| Never | 49.1% | 47.6% | 50.9% |
| Former | 19.8% | 20.3% | 19.3% |
| Current | 31.1% | 32.1% | 29.8% |
| **Alcohol consumption** |  |  |  |
| Never | 20.0% | 18.6% | 21.9% |
| Former | 5.8% | 6.2% | 5.3% |
| Current | 74.2% | 75.3% | 72.9% |
| **Leisure-time physical activity** |  |  |  |
| None | 77.8% | 73.6% | 83.1% |
| < 3 times/week | 7.7% | 9.0% | 6.2% |
| ≥ 3 times/week | 14.5% | 17.5% | 10.7% |
| **Hours slept per night** |  |  |  |
| <6 h | 9.8% | 9.6% | 10.1% |
| 6-8 h | 78.5% | 79.7% | 77.0% |
| >8 h | 11.7% | 10.7% | 12.9% |
| **Diabetes categories<sup>2</sup>** |  |  |  |
| Normoglycemia | 75.5% | 80.0% | 69.9% |
| Prediabetes (IEC) | 5.7% | 4.5% | 7.1% |
| Treated diabetes | 11.1% | 9.4% | 13.2% |
| Untreated diabetes | 7.8% | 6.1% | 9.9% |
| **Hypertension categories<sup>3</sup>** |  |  |  |
| No hypertension | 60.1% | 63.6% | 55.8% |
| Treated hypertension | 15.1% | 13.5% | 17.0% |
| Untreated hypertension | 24.8% | 22.9% | 27.2% |
| **Other diseases<sup>4</sup>** | 12.9% | 12.8% | 12.9% |
| **Follow-up time (years)** | 19.9 (18.5, 21.3) | 20.1 (19.2, 21.4) | 19.6 (18.3, 21.1) |
| **Mortality** | 29,098 (19.8%) | 14,234 (17.5%) | 14,864 (22.7%) |

**<sup>1</sup>**Social development index was divided into four groups following the suggested classification from Mexico City’s government: very low (<0.7), low (0.7-0.8), medium (0.8-0.9) and high (>0.9).
**<sup>2</sup>**Prediabetes is defined as hemoglobin A1c values ≥6.0 and <6.5%, without prior diabetes diagnosis. Diabetes is defined as those with prior diagnosis or with A1c values ≥6.5%, these participants were further classified into treated or untreated based on their self-reported use of any glucose-lowering drug.
**<sup>3</sup>**Hypertension was defined as those with prior diagnosis, systolic blood pressure ≥140 mmHg or diastolic blood pressure ≥90 mmHg, these participants were further classified into treated or untreated based on their self-reported use of any anti-hypertensive drug.
**<sup>4</sup>**Other diseases (apart from diabetes and hypertension) include previous self-reported medical diagnosis of emphysema, asthma, hearth attack, angina, stroke, chronic kidney disease, peptic ulcer, cirrhosis, peripheral artery disease, and any cancer.

### AnthropoAgeAccel and mortality risk

Among 146,820 participants, we observed 29,098 all-cause deaths (19.8%) over a median follow-up of 19.9 years (IQR 18.5-21.3), with higher mortality in participants with accelerated compared to non-accelerated aging (**Table 1**). After adjusting for covariates, 1-SD increases in AnthropoAgeAccel were independently associated with increased all-cause mortality risk (HR 1.14 [95%CI 1.13-1.15]). We found associations with cardiovascular, renal, acute diabetic, hepatobiliary, respiratory, infective, neoplastic, and other/ill-defined deaths (**Figure 2**, **Supplementary Table 3**). Strongest associations were observed for respiratory (HR 1.22 [95%CI 1.19-1.25]) and hepatobiliary (HR 1.21 [1.16-1.27]) mortality. More specific associations included deaths related to ischemic heart disease, cerebrovascular, thromboembolic, chronic obstructive pulmonary disease (COPD), pneumonia, pancreatic and hepatobiliary cancer (**Supplementary Figures 3-5**). We observed stronger estimates at younger compared to older ages (**Supplementary Figure 6**). The association of AnthropoAgeAccel on mortality risk was approximately linear in most cases, except for renal, hepatobiliary and respiratory deaths (**Supplementary Figure 7**).

**Figure 2.**
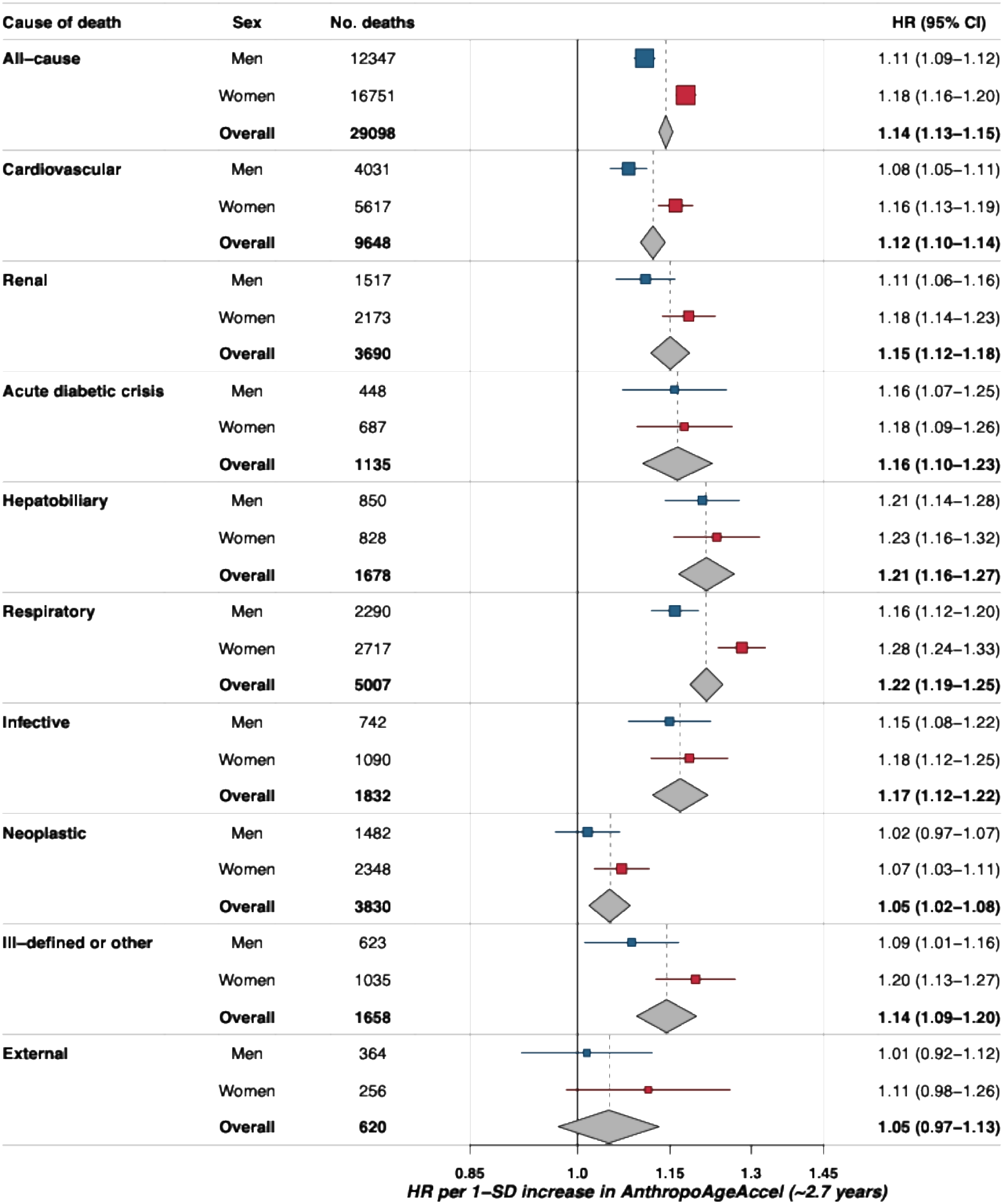
AnthropoAgeAccel and cause-specific mortality risk. Association between AnthropoAgeAccel and cause-specific mortality risk. Results are shown as hazard ratios (HR) with 95% confidence intervals per 1-SD increases in AnthropoAgeAccel (∼2.7 years) for the overall population and for men and women separately. Cox models were stratified by sex and adjusted for CA, district of residence, education level, social development index, alcohol consumption, smoking, physical activity and number of comorbidities. The area of each box is inversely proportional to the width of the confidence interval. Respiratory causes of death include respiratory infections, while infective causes of death exclude them.

### Added predictive value of AnthropoAgeAccel

We assessed whether adding AnthropoAgeAccel improved predictive performance over CA, SES, lifestyle and comorbidities (n=146,820). For all-cause mortality, adding AnthropoAgeAccel translated to modest absolute improvements in discrimination (delta C-statistic=0.004) and risk reclassification (NRI=0.16 [95%CI 0.14-0.18]). AnthropoAgeAccel improved performance in all but external causes of death, particularly for hepatobiliary (delta C-statistic=0.013, NRI=0.25 [0.18-0.31]) and respiratory (delta C-statistic=0.008, NRI=0.25 [0.21-0.31]) mortality, while neoplastic deaths showed only marginal improvements. Risk reclassification improvements were driven largely by non-events (**Table 2**). Sex- and adjustment-specific LRT are shown in **Supplementary Table 4**, including WHR adjustments that did not nullify AnthropoAgeAccel’s predictive value. Discriminatory improvements by AnthropoAgeAccel were more prominent in younger participants (delta C-statistic 0.046 for 35-42 years vs. 0.004 for >60 years), and with higher education (delta C-statistic 0.018 for secondary education vs. 0.002 for none) (**Supplementary Figure 8**), and superior to that provided by traditional adiposity metrics (BMI, WHtR, WHR) over different periods of time (**Supplementary Figure 9**).

**Table 2.** Added predictive performance of AnthropoAgeAccel for cause-specific mortality. Results from sex-stratified Cox models adjusted for district, education, SDI, smoking, drinking, physical activity and comorbidities (baseline model). ’CA alone’ refers to a model with chronological age (CA) as the only additional predictor, while ‘CA + AAA’ has both CA and AnthropoAgeAccel (AAA).

| **Cause of death** | **Uno's C-statistic<sup>1</sup>** |  | **Likelihood ratio test<sup>2</sup>** |  | **Continuous NRI<sup>3</sup>** |  |  |
|  | **Baseline model + CA alone** | **Baseline model + CA + AAA** | **χ<sup>2</sup>** | **p-value** | **Overall** | **Events (+)** | **Non-events (-)** |
|---|---|---|---|---|---|---|---|
| ***All-cause*** | 0.760<br>(0.757–0.764) | 0.764<br>(0.760–0.768) | 569.79 | 6.2E-126 | 0.16<br>(0.14, 0.18) | -0.02<br>(-0.04, -0.01) | 0.18<br>(0.18, 0.19) |
| ***Cardiovascular*** | 0.814<br>(0.807–0.820) | 0.817<br>(0.811–0.823) | 136.51 | 1.5E-31 | 0.13<br>(0.10, 0.16) | -0.03<br>(-0.06, -0.00) | 0.16<br>(0.16, 0.17) |
| ***Renal*** | 0.782<br>(0.769–0.796) | 0.786<br>(0.773–0.799) | 82.27 | 1.2E-19 | 0.13<br>(0.09, 0.17) | -0.08<br>(-0.12, -0.04) | 0.21<br>(0.21, 0.22) |
| ***Acute diabetic crisis*** | 0.786<br>(0.766–0.805) | 0.791<br>(0.772–0.809) | 29.55 | 5.4E-08 | 0.22<br>(0.11, 0.30) | 0.01<br>(-0.10, 0.09) | 0.21<br>(0.21, 0.22) |
| ***Hepatobiliary*** | 0.680<br>(0.666–0.695) | 0.693<br>(0.679–0.707) | 74.58 | 5.8E-18 | 0.25<br>(0.18, 0.31) | 0.02<br>(-0.05, 0.08) | 0.23<br>(0.23, 0.24) |
| ***Respiratory*** | 0.719<br>(0.709–0.729) | 0.727<br>(0.717–0.737) | 218.37 | 2.1E-49 | 0.25<br>(0.21, 0.31) | 0.04<br>(-0.01, 0.09) | 0.21<br>(0.21, 0.22) |
| ***Infective*** | 0.767<br>(0.752–0.783) | 0.769<br>(0.754–0.785) | 49.20 | 2.3E-12 | 0.23<br>(0.16, 0.30) | 0.04<br>(-0.04, 0.11) | 0.19<br>(0.19, 0.20) |
| ***Neoplastic*** | 0.680<br>(0.667–0.692) | 0.680<br>(0.668–0.693) | 9.01 | 0.003 | 0.10<br>(0.05, 0.15) | -0.03<br>(-0.09, 0.01) | 0.13<br>(0.13, 0.14) |
| ***Ill-defined or other*** | 0.765<br>(0.751–0.778) | 0.768<br>(0.754–0.781) | 32.14 | 1.4E-08 | 0.14<br>(0.07, 0.21) | -0.03<br>(-0.09, 0.04) | 0.17<br>(0.16, 0.17) |
| ***External*** | 0.686<br>(0.663–0.709) | 0.686<br>(0.663–0.710) | 1.43 | 0.232 | 0.02<br>(-0.07, 0.10) | -0.13<br>(-0.22, -0.05) | 0.15<br>(0.14, 0.16) |

**<sup>1</sup>**The C-statistic (C-index or concordance) is the probability that a subject who died earlier has a higher estimated risk than a subject who survived for longer; Uno’s C-statistic accounts for right-censoring. The closer the C-statistic to 1, the better the model is to discriminate subjects at higher risk. Apparent C-statistics (not corrected for optimism) were calculated, as our metric was originally developed in an external population.
<sup>2</sup>The likelihood ratio test compares the goodness of fit of two nested models (CA alone vs CA + AAA). Larger log-likelihood ratios (χ<sup>2</sup>, with 1 degree of freedom) indicate a greater improvement in the goodness of fit for models that contain AnthropoAgeAccel.
<sup>3</sup>Net Reclassification Improvement (NRI) evaluates whether adding AAA to CA improves the model’s ability to assign participants to more appropriate 10-year mortality risk levels. The events NRI (+) is calculated in participants who died within 10 years, while the non-events NRI (-) is calculated in those who survived up to that point. The overall NRI is the sum of these two components. For events, an improvement means the new model assigns them a higher predicted risk; for non-events, it means they get assigned a lower predicted risk. For example, adding AAA to CA resulted in a net improvement of 16% in all-cause mortality risk reclassification, driven by improved reclassification of participants who survived (NRI 18%) rather than those who died (NRI -2%).

### AnthropoAgeAccel and health outcomes at resurvey

Next, we investigated the association between baseline AnthropoAgeAccel (per 1-SD increase) and chronic health conditions at resurvey (n=7,346). AnthropoAgeAccel was linked to higher odds of a new diagnosis of hypertension, diabetes, cardiovascular disease, chronic kidney disease, cirrhosis, and chronic respiratory disease at resurvey among participants free of each respective disease at baseline, ORs ranged from 1.12 for hypertension to 1.39 for diabetes (**Supplementary Table 5**). We tested associations in those with disease at baseline and observed similar results (**Supplementary Table 6**).

Baseline AnthropoAgeAccel was also associated with cognitive impairment at resurvey (OR 1.15 [1.08-1.23]). Results were broadly similar in men and women (**Supplementary Table 6**). When examining cross-sectional associations with MMSE scores, higher resurvey AnthropoAgeAccel was linked to low scores regardless of sex (**Supplementary Figure 10**), and AnthropoAgeAccel>0 was better to separate low vs. high scores across age groups compared to traditional measures of excess adiposity like BMI, WHtR and BIA-measured fat mass (**Supplementary Figure 11**).

### Factors associated with AnthropoAgeAccel

Among surviving participants at resurvey (n=7,346), male sex, district of residence, long sleep duration, prediabetes, diabetes and hypertension were associated with increased AnthropoAgeAccel, while higher education, SDI and physical activity levels were associated with lower values. Strongest associations with higher AnthropoAgeAccel were observed in untreated diabetes (β=0.61 [95%CI 0.44-0.78]) and prediabetes (β=0.54 [0.37-0.72]) compared to normoglycemia and Iztapalapa (β=0.39 [0.29-0.50]) compared to Coyoacán residents. Strongest associations with lower AnthropoAgeAccel were found in tertiary (β=-0.92 [-1.13, -0.71]) and secondary (β=-0.79 [-0.96, -0.61]) education compared to none and high (β=-0.67 [-0.99, -0.36]) compared to very low SDI (**Table 3**). Results were broadly similar using AnthropoAgeAccel>0 (**Supplementary Table 7**). We repeated linear models cross-sectionally in the baseline population (n=142,984) and confirmed AnthropoAgeAccel association with socioeconomic factors, exercise and cardiometabolic disease (**Supplementary Table 8, Supplementary Figure 12**). Although not included in regression models due to reduced data availability, lower income and lack of social security appear to also be associated with increased AnthropoAgeAccel (**Supplementary Figure 13**). Negative time-interactions with prediabetes (β=-0.035), diabetes (β=-0.027) and hypertension (β=-0.028) suggest that the magnitude of association between these conditions and AnthropoAgeAccel may diminish over time (**Figure 3**), consistent with **Supplementary Table 9,** where prediabetes and diabetes adjusted for baseline AnthropoAgeAccel predicted lower resurvey AnthropoAgeAccel.

**Figure 3.**
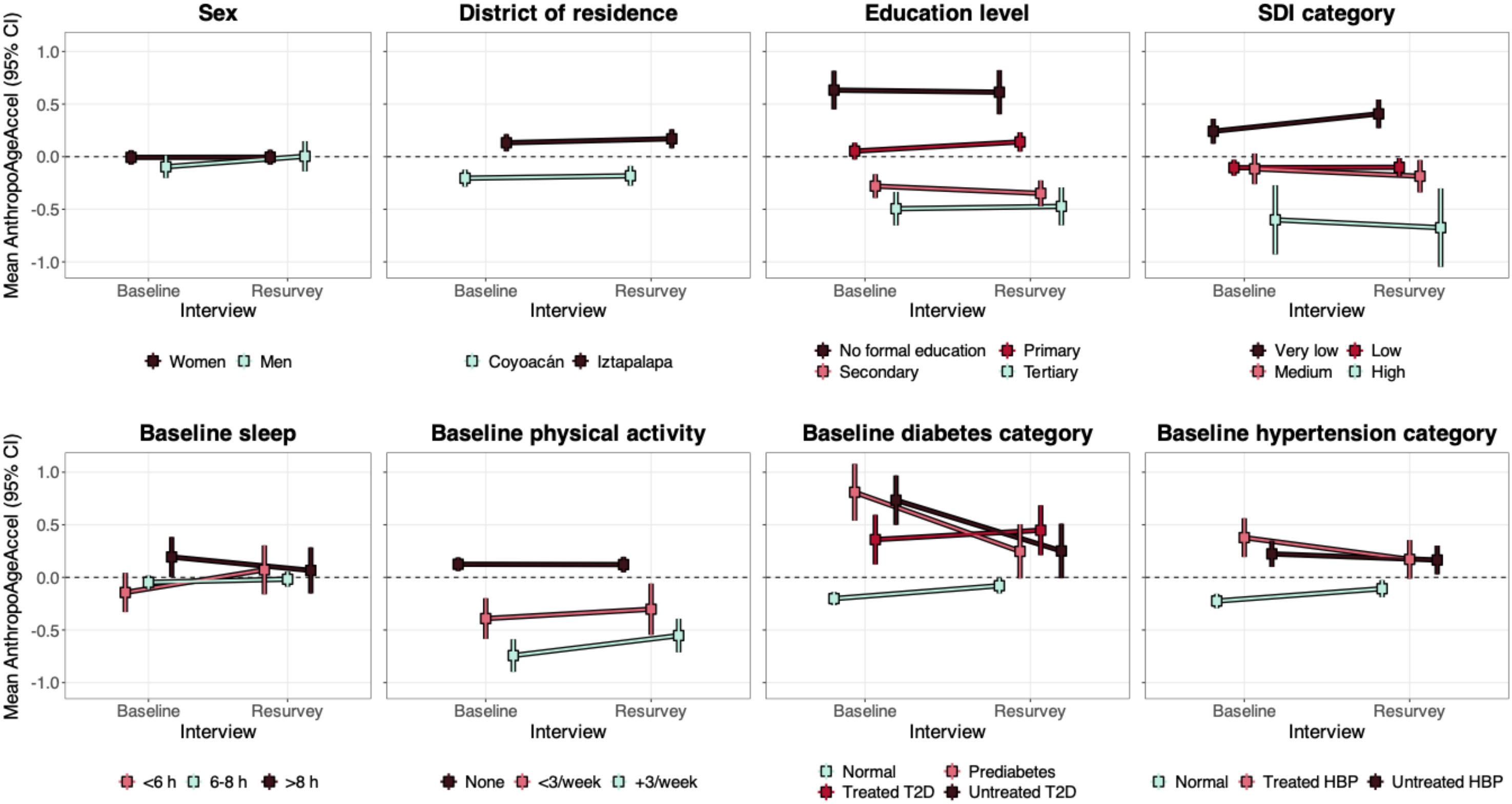
Change in AnthropoAgeAccel predictors over time. Changes in mean AnthropoAgeAccel values (95% CI) from baseline to resurvey, across sex, district, education, SDI, baseline sleep duration, baseline physical activity, baseline diabetes and baseline hypertension category. Dotted lines represent AnthropoAgeAccel = 0. We tested predictor × time interactions for significant predictors from **Table 3**. The following terms were significant at p < 0.01: *age × time (β = 0.001, p = 5.7E-05), prediabetes × time (β = -0.035, p = 9.2E-04), treated diabetes × time (β = -0.022, p = 0.003), untreated diabetes × time (β = -0.027, p = 0.007), treated hypertension × time (β = -0.028, p = 1.5E-05)*. Negative interaction terms point to an attenuation in the magnitude of association over time. For instance, the association between prediabetes and AnthropoAgeAccel was *β = 0.804* at time 0 (baseline) but was reduced with each year (*β = -0.035* per year), reaching *β = 0.274* by year 15 (resurvey); the average association over this period was *β = 0.54* (estimate without including time interaction).

**Table 3.**
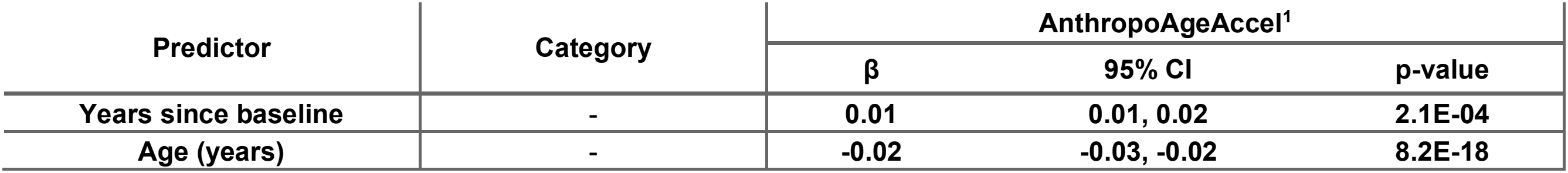
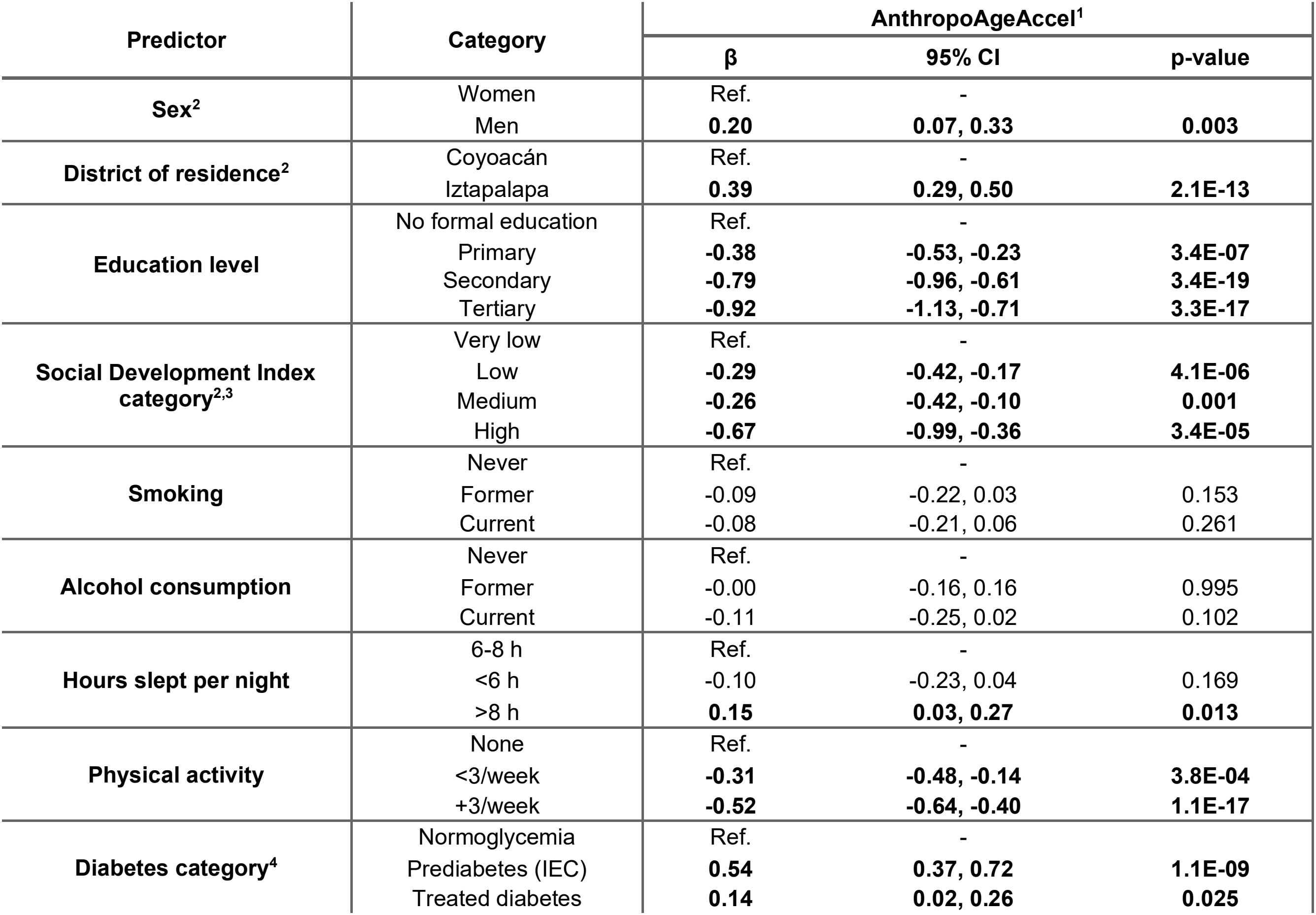
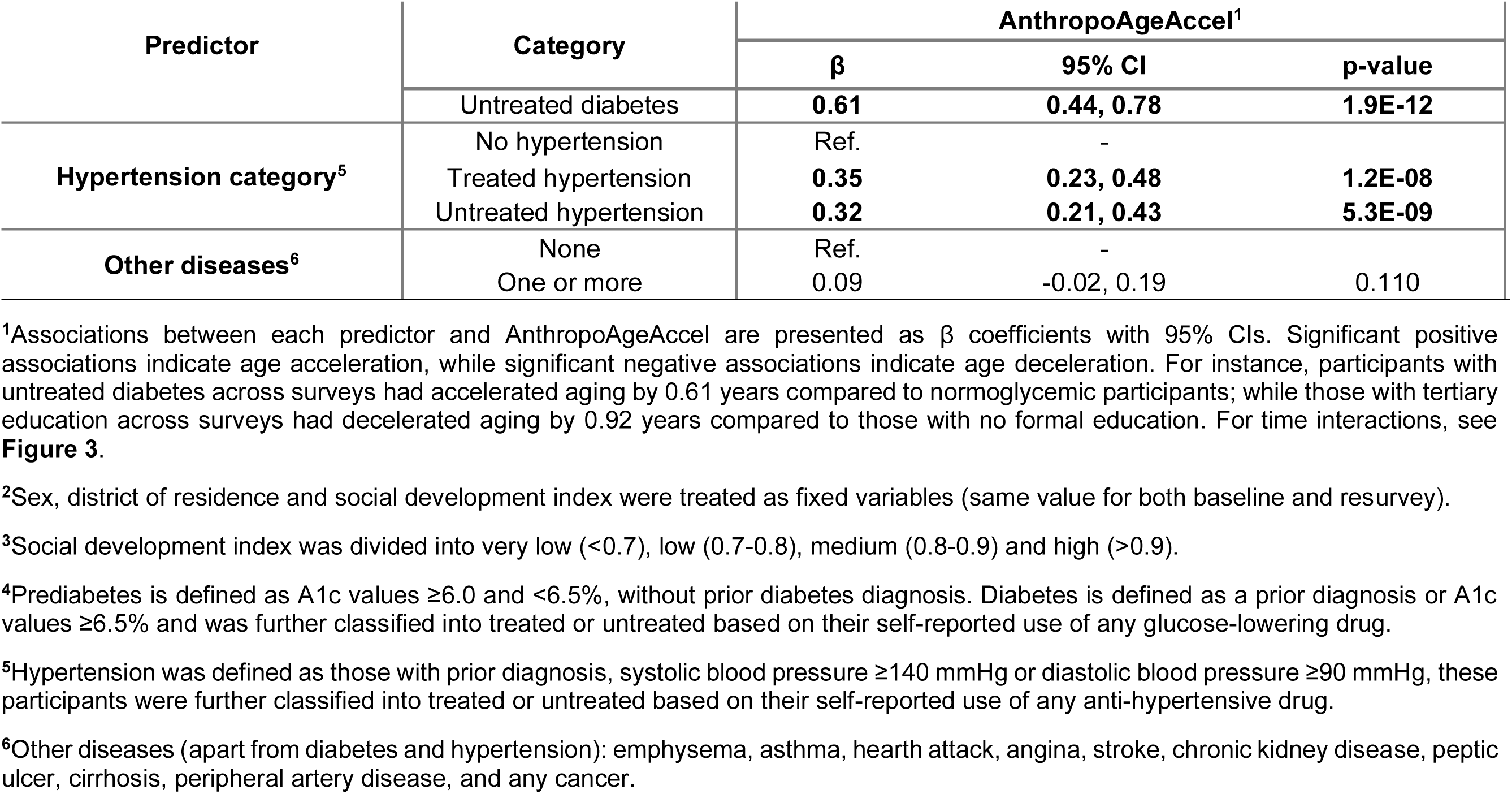
Associations with AnthropoAgeAccel across repeated assessments. Results from a mixed-effects linear model with AnthropoAgeAccel as the outcome, performed among 7,346 participants with complete information in at least one interview (baseline or resurvey). A random effect for subject ID was used to account for repeated measurements. Significant positive associations are shown in red and significant negative associations in green.

| **Predictor** | **Category** | **AnthropoAgeAccel<sup>1</sup>** |  |  |
|  |  | **β** | **95% CI** | **p-value** |
|---|---|---|---|---|
| **Years since baseline** | - | **0.01** | **0.01, 0.02** | **2.1E-04** |
| **Age (years)** | - | **-0.02** | **-0.03, -0.02** | **8.2E-18** |
| **Predictor** | **Category** | **AnthropoAgeAccel<sup>1</sup>** |  |  |
|  |  | **β** | **95% CI** | **p-value** |
| **Sex<sup>2</sup>** | Women | Ref. | - |  |
|  | Men | **0.20** | **0.07, 0.33** | **0.003** |
| **District of residence<sup>2</sup>** | Coyoacán | Ref. | - |  |
|  | Iztapalapa | **0.39** | **0.29, 0.50** | **2.1E-13** |
| **Education level** | No formal education | Ref. | - |  |
|  | Primary | **-0.38** | **-0.53, -0.23** | **3.4E-07** |
|  | Secondary | **-0.79** | **-0.96, -0.61** | **3.4E-19** |
|  | Tertiary | **-0.92** | **-1.13, -0.71** | **3.3E-17** |
| **Social Development Index category<sup>2,3</sup>** | Very low | Ref. | - |  |
|  | Low | **-0.29** | **-0.42, -0.17** | **4.1E-06** |
|  | Medium | **-0.26** | **-0.42, -0.10** | **0.001** |
|  | High | **-0.67** | **-0.99, -0.36** | **3.4E-05** |
| **Smoking** | Never | Ref. | - |  |
|  | Former | -0.09 | -0.22, 0.03 | 0.153 |
|  | Current | -0.08 | -0.21, 0.06 | 0.261 |
| **Alcohol consumption** | Never | Ref. | - |  |
|  | Former | -0.00 | -0.16, 0.16 | 0.995 |
|  | Current | -0.11 | -0.25, 0.02 | 0.102 |
| **Hours slept per night** | 6-8 h | Ref. | - |  |
|  | <6 h | -0.10 | -0.23, 0.04 | 0.169 |
|  | >8 h | **0.15** | **0.03, 0.27** | **0.013** |
| **Physical activity** | None | Ref. | - |  |
|  | <3/week | **-0.31** | **-0.48, -0.14** | **3.8E-04** |
|  | +3/week | **-0.52** | **-0.64, -0.40** | **1.1E-17** |
| **Diabetes category<sup>4</sup>** | Normoglycemia | Ref. | - |  |
|  | Prediabetes (IEC) | **0.54** | **0.37, 0.72** | **1.1E-09** |
|  | Treated diabetes | **0.14** | **0.02, 0.26** | **0.025** |
| **Predictor** | **Category** | **AnthropoAgeAccel<sup>1</sup>** |  |  |
|  |  | **β** | **95% CI** | **p-value** |
|  | Untreated diabetes | **0.61** | **0.44, 0.78** | **1.9E-12** |
| **Hypertension category<sup>5</sup>** | No hypertension | Ref. | - |  |
|  | Treated hypertension | **0.35** | **0.23, 0.48** | **1.2E-08** |
|  | Untreated hypertension | **0.32** | **0.21, 0.43** | **5.3E-09** |
| **Other diseases<sup>6</sup>** | None | Ref. | - |  |
|  | One or more | 0.09 | -0.02, 0.19 | 0.110 |

**<sup>1</sup>**Associations between each predictor and AnthropoAgeAccel are presented as β coefficients with 95% CIs. Significant positive associations indicate age acceleration, while significant negative associations indicate age deceleration. For instance, participants with untreated diabetes across surveys had accelerated aging by 0.61 years compared to normoglycemic participants; while those with tertiary education across surveys had decelerated aging by 0.92 years compared to those with no formal education. For time interactions, see **Figure 3**.
**<sup>2</sup>**Sex, district of residence and social development index were treated as fixed variables (same value for both baseline and resurvey).
**<sup>3</sup>**Social development index was divided into very low (<0.7), low (0.7-0.8), medium (0.8-0.9) and high (>0.9).
**<sup>4</sup>**Prediabetes is defined as A1c values ≥6.0 and <6.5%, without prior diabetes diagnosis. Diabetes is defined as a prior diagnosis or A1c values ≥6.5% and was further classified into treated or untreated based on their self-reported use of any glucose-lowering drug.
**<sup>5</sup>**Hypertension was defined as those with prior diagnosis, systolic blood pressure ≥140 mmHg or diastolic blood pressure ≥90 mmHg, these participants were further classified into treated or untreated based on their self-reported use of any anti-hypertensive drug.
**<sup>6</sup>**Other diseases (apart from diabetes and hypertension): emphysema, asthma, hearth attack, angina, stroke, chronic kidney disease, peptic ulcer, cirrhosis, peripheral artery disease, and any cancer.

### AnthropoAgeAccel status across assessments and subsequent mortality

We characterized shifts in AnthropoAgeAccel status (accelerated vs. non-accelerated) between baseline and resurvey, and how this impacts subsequent mortality risk and body composition (n=7,346). Most participants had delayed aging in both assessments (**N-to-N**; 39% women, 43% men), followed by those persistently accelerated (**A-to-A**; 29% women, 25% men), accelerated only at baseline (**A-to-N**; 16% women, 17% men), and accelerated only at resurvey (**N-to-A**; 16% women, 15% men). AnthropoAgeAccel showed moderate correlation (men r=0.39, women r=0.49) between baseline and resurvey (**Supplementary Figure 14**). Among 833 deaths in 7,346 surviving participants, over a median 5.22 years of follow-up after resurvey (IQR 4.24-6.35 years), we found higher all-cause mortality risk for A-to-N (HR 1.35 [95%CI 1.10-1.66]), N-to-A (1.26 [1.03-1.55]), and A-to-A (1.68, [1.42-2.00]) groups, compared to the N-to-N group, with stronger associations in women than in men (**Figure 4**). Finally, we studied sex-specific differences in BIA-measured body composition across subgroups. Compared to women in the N-to-N group, A-to-A group had higher weight, fat, muscle and bone mass, whereas N-to-A group showed lower weight and lower muscle and bone mass. Among men, A-to-A group displayed higher abdominal fat, shorter height and lower muscle and bone mass, while N-to-A group showed lower weight, fat, muscle and bone mass (**Figure 4**, **Supplementary Table 10**). When assessing individual relationships with body composition, baseline AnthropoAgeAccel showed positive linear associations with all measures but height and lean mass, while resurvey AnthropoAgeAccel displayed complex, non-linear associations (**Supplementary Figures 15-16**).

**Figure 4.**
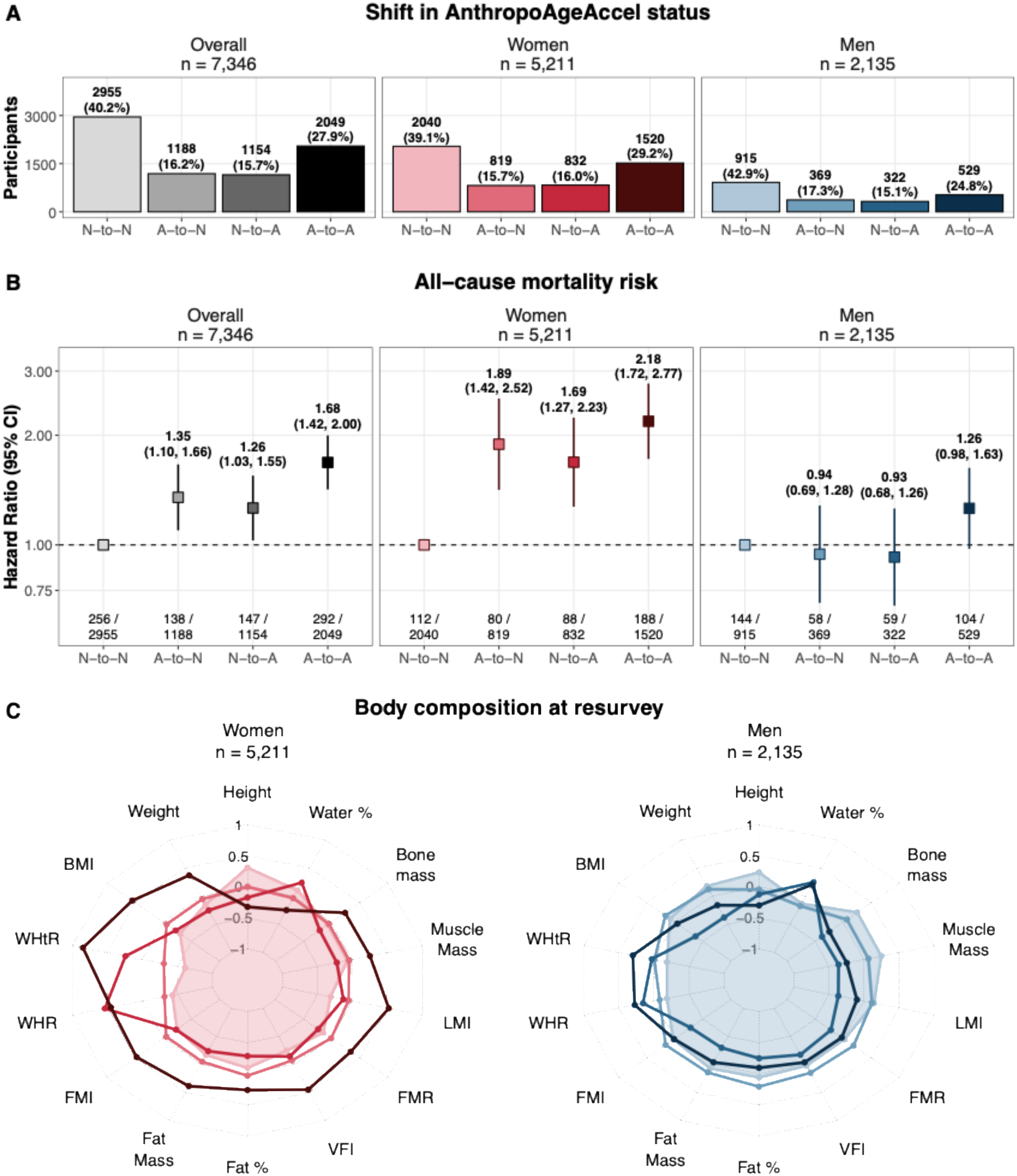
Changes in AnthropoAgeAccel over time and their associated body composition patterns and mortality risk. **A.** Distribution of baseline-to-resurvey AnthropoAgeAccel groups, by sex: 1) Non-Accelerated at both interviews (N-to-N), 2) Accelerated at baseline only (A-to-N), 3) Accelerated at resurvey only (N-to-A), and 4) Accelerated at both interviews (A-to-A). **B.** Association between baseline-to-resurvey AnthropoAgeAccel groups and all-cause mortality. Results from adjusted Cox models are shown as HR (95% CI) above each point; numbers at the bottom represent the number of events and participants in each group. **C.** Sex-stratified spider-plots showing BIA body composition at resurvey according to baseline-to-resurvey AnthropoAgeAccel groups (same color gradients as in panels A-B). Scaled means are shown, raw means can be found in **Supplementary Table 10**. BMI: Body Mass Index, WHtR: Waist-to-Height Ratio, WHR: Waist-Hip Ratio, FMI: Fat Mass Index, VFI: Visceral Fat Index, FMR: Fat-to-Muscle Ratio, LMI: Lean Mass Index

## DISCUSSION

This prospective analysis of 146,000 Mexican adults followed for over 20 years, with 7,300 surviving participants, is the largest epidemiological characterization of biological aging in Mexico to date. We found strong associations between AnthropoAgeAccel-estimated age acceleration and cause-specific mortality, with particularly prominent results among hepatobiliary and pulmonary mortality. AnthropoAgeAccel showed additional predictive value beyond CA and well-established risk factors, although the improvements were modest. Furthermore, baseline AnthropoAgeAccel was linked to a higher likelihood of self-reported new diagnoses of chronic diseases and cognitive impairment approximately 15 years later, with strongest associations observed for type 2 diabetes and chronic respiratory disease. We identified sex, marginalization, education level, sleep duration, physical activity and cardiometabolic disease as factors influencing age acceleration. Finally, persistently accelerated aging over a 15-year follow-up determined unique body composition profiles and was linked to higher mortality risk, particularly in women.

### Mortality risk and health outcomes

AnthropoAgeAccel showed strong associations with cause-specific mortality among Mexican adults, independent of CA, SES, lifestyle and comorbidities. Regarding predictive performance, we observed modest improvements in risk discrimination beyond CA, similar to previous BA measures based on routine data^30^. More advanced and organ-specific BA models display greater predictive value^4,31,32^. However, their high cost and complexity may hinder their use in underrepresented populations like Mexico, while more scalable measures like AnthropoAge and AnthropoAgeAccel represent promising tools in this regard.

Strongest associations and predictive improvements with AnthropoAgeAccel were observed for hepatobiliary, pulmonary and, to a lesser extent, acute diabetes-related deaths. Reverse causation likely plays a role in these results, particularly in participants dying during earlier follow-up, as our metric likely captures disease-induced changes in body composition. Increased fat and lower muscle mass predict worse outcomes in lung disease^33,34^, and COPD is often associated with muscle wasting^35^. This can be explained by mechanical interference in ventilatory function and reduced respiratory muscle strength, but also by systemic inflammation in obesity and sarcopenia^36^. Likewise, body composition plays a critical role in metabolic processes resulting in intra-hepatic fat accumulation and impaired liver function^37^, leading to increased hepatobiliary mortality^20^. We also identified hepatic and pancreatic cancer mortality associations, consistent with studies where sarcopenia and visceral fat predicted decreased survival in patients diagnosed with these cancers^38,39^. Notably, AnthropoAgeAccel showed better discrimination in younger compared to older adults. This could reflect progressive accumulation of comorbidities and selective survival in longer-lived individuals, producing a plateau in death risk and similar aging phenotypes in older, surviving participants, while body composition deviations can better inform adverse outcomes and aging trajectories in younger and middle-aged adults^40,41^.

AnthropoAgeAccel independently predicted the odds of a new diagnosis of diabetes, hypertension, cardiovascular disease, chronic kidney disease, cirrhosis and chronic respiratory disease diagnosis 15 years later in participants who were initially disease-free, consistent with studies linking adipose- and musculoskeletal-BA clocks to chronic disease^4–6^. Strongest associations were observed for diabetes and pulmonary disease, similar to cause-specific mortality correlates. Notably, the role of reverse causation is likely less relevant after 15 years, and AnthropoAgeAccel may be able to identify the risk of future disease at earlier stages.

AnthropoAgeAccel predicted cognitive impairment 15 years later independently of well-recognized dementia risk factors like education, smoking and alcohol intake, but a complete exploration of how they modify or confound this relationship is necessary^42,43^. Adiposity strongly associates with cognitive decline, with body composition changes often appearing over a decade before the onset of dementia^42^. AnthropoAgeAccel appears to better separate low vs. high MMSE scores compared to conventional obesity indicators, supporting the value of our metric beyond CA and excess adiposity. Overall, these results support the framework that individual BA clocks evaluate distinct, but interconnected, underlying processes and are not interchangeable constructs of BA^44^. Our anthropometry-based metric consistently captures respiratory and metabolic dysfunction leading to disease and mortality across populations^11,12^. However, comprehensive functional and biological validations of AnthropoAge are needed to better understand the mechanisms behind these associations.

### Factors associated with AnthropoAgeAccel

Living in socially deprived areas, lower income, longer sleep duration and cardiometabolic disease were linked to increased AnthropoAgeAccel, while higher education and physical activity were related to lower values. Overall, we add to existing evidence by demonstrating that socioeconomic, lifestyle and cardiometabolic factors are associated with an anthropometry-based BA measure across interviews 15 years apart in Mexican population.

The relevance of structural inequalities and the social exposome to health and aging has been extensively studied^45,46^, including reports from Mexico and Latin America^22,43,47^, a region with pronounced social disparities. Although research has mainly focused on its influence on brain aging and dementia risk, social disadvantage may also impact other aging domains through cardiometabolic and immune dysregulations^48^.

Regarding lifestyle factors, physical activity has been linked to delayed BA^6,49,50^, and aerobic and strength training attenuate the hallmarks of aging and prevent physiological decline in multiple body systems^51^. Previous reports also link shorter and longer sleep to increased mortality and organ-specific aging^52,53^. Direct mechanisms such as systemic inflammation have been explored^54^, but longer sleep could also reflect physical deterioration and poorer mental health caused by underlying conditions sharing pathways with aging biology^53^. Conversely, despite the relevance of smoking and alcohol to mortality risk^55,56^, BA associations are heterogeneous. Epigenetic clocks correlate with smoking through shared DNA methylation signatures^57^, while organ-specific clocks show distinct effects depending on the assessed organ^6,58^. We found no consistent correlates with smoking/alcohol intake apart from isolated protective signals in sensitivity analyses, likely reflecting reverse causation.

Finally, AnthropoAgeAccel correlated with prediabetes, diabetes and hypertension, which are among the most prevalent^29,59^ and relevant risk factors for mortality in Mexico^28,60,61^. Stronger associations for prediabetes and untreated diabetes may reflect the disproportionate effect of uncontrolled diabetes on body composition^62^. Associations for treated hypertension could be explained by underlying heart conditions in participants using blood pressure-lowering drugs. Additionally, the magnitude of association with prediabetes, diabetes and hypertension appears to be attenuated over time; that is, the association seems stronger at baseline but weaker at resurvey. This is most likely related to survivorship bias and accumulation of additional risk factors, making the relevance of these conditions to adverse body composition profiles less clear in surviving, older participants.

### Shifts in accelerated aging status

Individuals who had accelerated aging on at least one assessment exhibited increased mortality risk during post-resurvey follow-up. This was accompanied by unique body composition profiles, which could inform how the aging process results in specific fat- and lean-mass distributions that in turn influence mortality^63^ (e.g., women with increased weight and overall adiposity, but also those who were slimmer at the expense of muscle and bone mass showed increased mortality). These associations were only present in women, which could be attributed to a reduced male sample size. However, shifts in AnthropoAgeAccel status produced more pronounced body composition deviations in women; thus, these results could also provide evidence on how sexual dimorphisms shape aging trajectories^11,63,64^.

### Strengths and limitations

The most prominent strength of our study is its large scale and prolonged follow-up, which we used to characterize the association and predictive value of AnthropoAgeAccel to cause-specific mortality. Additionally, by leveraging data from resurveyed participants we were able to study the long-term health effects of anthropometric aging, as well as to demonstrate its consistent association with a myriad of exposures linked to accelerated aging. By using a simple, accessible and previously validated anthropometry-based aging marker, we were able to study a population in which the concept of BA and aging clocks has not properly been evaluated. However, some limitations also need to be addressed to properly interpret our results. First, analyses were conducted in an urban setting from only two Mexico City districts, which is not representative of the overall Mexican population. Second, we lacked more precise methods for measuring body composition and the data needed to calculate other BA clocks for comparison with our metric. Despite this, AnthropoAgeAccel seems to offer moderate but meaningful predictive improvement over CA and conventional body measures alone. Third, analyses from the resurvey are subject to survivorship bias, as results are conditional on individuals surviving and participating in the resurvey after a prolonged period of time. We also were unable to properly measure incidence of chronic disease due to the lack of linked medical records. Fourth, when exploring risk factors for accelerated aging, we could not assess additional variables like mental health and social isolation, as well as the timing, duration and cumulative burden of available factors. Due to the smaller male sample, sex-stratified analyses at resurvey were also restricted and we did not explore interactions between predictors (e.g., SES has been linked to higher physical activity levels)^65^. Finally, because only two assessments were available, changes in AnthropoAgeAccel should not be interpreted as absolute individual aging trajectories, but as variations across interviews in mortality risk relative to the contemporary study population. Future studies investigating additional sex-specific associations and leveraging nationally representative data from Mexico and Latin America should be conducted to show how age acceleration varies across geographical regions with their own historical, political, and sociocultural contexts.

## Conclusion

AnthropoAgeAccel represents an accessible, low-cost and reliable anthropometry-based surrogate of biological aging that predicts cause-specific mortality, is associated with long-term chronic disease and cognitive impairment, captures socioeconomic, lifestyle and cardiometabolic exposures influencing the aging process and identifies unique body composition profiles in Mexican adults. Future studies leveraging nationally-representative data, characterizing the biological pathways linking AnthropoAgeAccel to disease and mortality, and assessing its utility as and endpoint in controlled settings are necessary to further demonstrate its potential to guide and evaluate the efficacy of strategies aimed at preventing age-related health deterioration, particularly in settings of limited resources.

## ACKNOWLEDGMENTS

This project was registered and approved by the Research Committee at Instituto Nacional de Geriatría, project number DI-PI-004-2024, and was supported by a grant provided by the Mexican Secretariat of Science, Humanities, Technology and Innovation (SECIHTI), project number CBF2023-2024-467. C.A.F.M., J.P.E., and J.P.D.S. are enrolled at the PECEM Program of the Faculty of Medicine at UNAM and are supported by SECIHTI. The authors thank the participants for their willingness to take part in this prospective study.

## AUTHOR CONTRIBUTIONS

Establishing the cohort: P.K.M., R.T.C., J.B., and J.A.D. Obtaining funding: P.K.M., R.T.C., J.B., J.A.D., and O.Y.B.C. Analysis and interpretation of data: C.A.F.M., J.P.E., J.P.D.S., N.E.A.V., L.M.G.R., J.A.S., C.G.P., D.A.R., O.Y.B.C. Statistical analysis: C.A.F.M., D.A.R., O.Y.B.C. Drafting first version of manuscript: C.A.F.M., S.G.G., K.B.C.H., L.A.C.Q, D.A.R., O.Y.B.C. Supervision or mentorship: J.A.S., C.G.P., D.A.R., O.Y.B.C. All authors have seen and approved the final version and agreed to its publication. Each author contributed important intellectual content during manuscript drafting or revision and accepts accountability for the overall work by ensuring that questions pertaining to the accuracy or integrity of any portion of the work are appropriately investigated and resolved.

## DATA AVAILABILITY

Data from the Mexico City Prospective Study are available to bona fide researchers. The study’s Data and Sample Sharing policy is available in English and Spanish at https://www.ctsu.ox.ac.uk/research/mcps. Available data can be examined in detail through the study’s Data Showcase (https://datashare.ndph.ox.ac.uk/mexico/). Code is available for reproducibility of results at https://github.com/oyaxbell/anthropoage_mcps.

