## Supplementary Material for "Anthropometric age acceleration, sociodemographic and cardiometabolic determinants of aging in Mexican adults: A prospective analysis of 146,000 participants"


#### TABLE OF CONTENTS



##### 1) *SUPPLEMENTARY METHODS*

AnthropoAge and AnthropoAgeAccel calculation ... 3
Models for associations with AnthropoAgeAccel ... 6
Self-reported monthly income ... 8
Health service provider ... 9
References ... 9

##### 2) *SUPPLEMENTARY TABLES*

TABLE S1. ICD-10 codes for underlying causes of death ... 11
TABLE S2. Baseline and resurvey population characteristics (n = 7,346) ... 13
TABLE S3. AnthropoAgeAccel mortality risk estimates by sex and level of adjustment ... 15
TABLE S4. AnthropoAgeAccel added value by sex and level of adjustment ... 17
TABLE S5. New-onset of diseases at resurvey ... 18
TABLE S6. Prevalent diseases at resurvey ... 19
TABLE S7. Associations with accelerated aging (mixed logistic, n = 7,346) ... 20
TABLE S8. Associations with baseline AnthropoAgeAccel (cross-sectional, n = 142,984) ... 21
TABLE S9. Associations with resurvey AnthropoAgeAccel (prospective, n = 7,297) ... 22
TABLE S10. Resurvey body composition across AnthropoAgeAccel groups (N = 7,346) ... 23

##### 3) *SUPPLEMENTARY FIGURES*

FIGURE S1. Flowchart of MCPS baseline cohort. ... 24
FIGURE S2. Flowchart of MCPS resurvey cohort. ... 25
FIGURE S3. Risk estimates for cardiovascular causes of death ... 26
FIGURE S4. Risk estimates for hepatobiliary and respiratory causes of death ... 27
FIGURE S5. Risk estimates for neoplastic causes of death ... 28

FIGURE S6. Mortality risk estimates stratified by baseline age ... 29
FIGURE S7. Non-linear associations with mortality risk ... 30
FIGURE S8. Predictive performance by subgroups ... 31
FIGURE S9. Time-dependent discrimination of AnthropoAgeAccel ... 32
FIGURE S10. MMSE by AnthropoAge and AnthropoAgeAccel quintiles ... 33
FIGURE S11. MMSE by accelerated aging and adiposity markers ... 34
FIGURE S12. Factors associated with AnthropoAgeAccel at baseline ... 35
FIGURE S13. AnthropoAgeAccel association with income and health care provider ... 36
FIGURE S14. Correlation between baseline and resurvey AnthropoAgeAccel ... 37
FIGURE S15. Baseline AnthropoAgeAccel vs Resurvey body composition ... 38
FIGURE S16. Resurvey body composition vs Resurvey AnthropoAgeAccel ... 39

### SUPPLEMENTARY METHODS

#### 1 AnthropoAge and AnthropoAgeAccel calculation

Anthropometric Age (AnthropoAge) was developed to predict 10-year all-cause mortality using anthropometric data, given the evidence regarding age-related changes in body composition, and adverse outcomes linked to unfavorable body composition phenotypes at older ages (e.g., sarcopenia, sarcopenic obesity, frailty) (1–3).

We used data from the U.S. National Health and Examination Survey (NHANES) to develop AnthropoAge based on the work by Levine et al. (4), which uses parametric proportional hazards models following the Gompertz distribution. We used the *flexsurv* R package (5) to fit two Gompertz models:

1. Using only chronological age (CA) as the predictor.
2. Using CA and anthropometric measurements.

The best anthropometric measurements, as well as their non-linear transformations, where selected through minimization of the Bayesian Information Criterion (BIC). For the simplified version of this metric, we only used weight, height, and waist circumference.

Models were stratified by sex, and the second model uses race/ethnicity in the shape parameter of the distribution (Non-Hispanic White, Non-Hispanic Black, Hispanic/Latino, Other, as coded in NHANES). To obtain an estimate of biological age (BA) in age units, we assumed the cumulative distribution functions (CDF’s) of each model to be approximately equal, thus:

$$CDF(120, age_i) \approx \mathrm{CDF}(120, xb_i)$$

Where:

- $age_i$ is the linear combination of coefficients from the Gompertz model including only CA.
- $xb_i$ the linear combination coefficients from the model including both CA and anthropometric measurements.

The solution to this equation is the i-th individual’s AnthropoAge, which is implied to be a function of the CDF at 120 months for the linear combination of anthropometric measurements (i.e., the risk of dying within the next 10 years predicted by CA and anthropometric measurements), expressed in units of age.

$$\mathrm{AnthropoAge} = \frac{\ln\left(-\frac{\ln(1 - \mathrm{M})}{\gamma_0^{-1}(\mathrm{e}^{\gamma_0 \mathrm{t}} - 1)}\right) - \beta_0}{\beta_1}, \quad t > 0$$

Where:

- t is the follow-up time in months.
- γ0 (shape), β0 (rate), β1 (beta coefficient for CA), are the parameters of the Gompertz regression using only CA as a predictor (model 1).

| Sex | $\gamma_0$ | $\beta_0$ | $\beta_1$ |
| --- | --- | --- | --- |
| Men | **0.00585** | **-11.28580** | **0.07811** |
| Women | **0.00736** | **-12.39100** | **0.08600** |

- M = $CDF_2(120, xb_i)$, the CDF of the model that uses CA and anthropometric measurements as predictors (model 2).

$$CDF_2(120, xb_i) = 1 - \mathrm{e}^{-(\mathrm{e}^{(\mathrm{xb})} \gamma_j^{-1} (\mathrm{e}^{\gamma_j \mathrm{t}} - 1))}$$

  - γj = shape for each j-race/ethnicity.
  - $xb_i$ = combination of rate + CA + body mass index (BMI, log-transformed, 2 orthogonal polynomial [OP] degrees) + waist to height ratio (WHtR, cubic root-transformed).

| **Sex** | ***Shape $\gamma_j$*** | ***xb*** | |
| --- | --- | --- | --- |
| | | ***Parameter*** | ***Coefficient*** |
| Men | ▪ NH White: +0.00605<br>▪ NH Black: +0.00098<br>▪ **Hispanic/Latino: -0.00009**<br>▪ Other: -0.00440 | Rate | **-19.0818** |
| | | CA | **0.0733** |
| | | BMI (OP,1) | **-26.6759** |
| | | BMI (OP,2) | **12.3235** |
| | | WHtR | **9.7851** |
| Women | ▪ NH White: +0.00772<br>▪ NH Black: +0.00039<br>▪ **Hispanic/Latino: -0.00079**<br>▪ Other: -0.00255 | Rate | **-19.2580** |
| | | CA | **0.0818** |
| | | BMI (OP,1) | **-20.8035** |
| | | BMI (OP,2) | **9.2458** |
| | | WHtR | **8.5259** |

**For this work, we used the formulas for Hispanic/Latino men and women:**

$$AnthropoAge_{Men} = \frac{ln\left(-\frac{ln(1 - M)}{(\mathbf{0.00585})^{-1}(exp(\mathbf{0.00585} \times 120) - 1)}\right) - (\mathbf{-11.2858})}{\mathbf{0.0781}}$$

$$AnthropoAge_{Women} = \frac{ln\left(-\frac{ln(1 - M)}{(\mathbf{0.00736})^{-1}(exp(\mathbf{0.00736} \times 120) - 1)}\right) - (\mathbf{-12.391})}{\mathbf{0.086}}$$

Where $M = 1 - \exp\{-\exp(xb)\ [exp(\gamma_j \times 120) - 1]/\gamma_j\}$:

- <u>Men</u>: $\gamma_j = \mathbf{-0.00009}$ for Mexican/Hispanic populations, and $xb = \mathbf{-19.0818} + \mathbf{0.0733} \times CA - \mathbf{26.6759} \times P_1(\ln(BMI)) + \mathbf{12.3235} \times P_2(\ln(BMI)) + \mathbf{9.7851} \times \text{WHtR}^{1/3}$
- <u>Women</u>: $\gamma_j = \mathbf{-0.00079}$ for Mexican/Hispanic populations, and $xb = \mathbf{-19.258} + \mathbf{0.0818} \times CA - \mathbf{20.8035} \times P_1(\ln(BMI)) + \mathbf{9.2458} \times P_2(\ln(BMI)) + \mathbf{8.5259} \times \text{WHtR}^{1/3}$
- $P_1(x), P_2(x)$ correspond to the first and second orthogonal polynomials of $x$, which were used to model log-transformed BMI with the *poly* R function.

The detailed procedures to arrive to the final formula are described elsewhere (6).

Next, Anthropometric Age Acceleration (AnthropoAgeAccel) was calculated as a metric of age acceleration by obtaining the residuals from sex-stratified simple linear regression models with biological age (AnthropoAge) as the outcome and CA as the predictor.

$$AnthropoAge_i = \beta_0 + \beta_1 CA_i + \varepsilon_i$$

$$AnthropoAgeAccel_i = \varepsilon_i = AnthropoAge_i - (\beta_0 + \beta_1 CA_i)$$

Where:

- $AnthropoAge_i$ is the observed AnthropoAge of the $i - th$ individual.
- $(\beta_0 + \beta_1 CA_i)$ is the biological age predicted by the CA of the $i - th$ individual
- $AnthropoAgeAccel_i$ is the residual of the $i - th$ individual, reflecting the difference in years between an individual’s AnthropoAge vs. the AnthropoAge expected for their CA.

**Interpretation:** A value of 1 indicates a biological age 1 year higher than what would be expected for an individual of the same chronological age, while a value of -1, a biological age 1 year lower than what would be expected, thus:

- AnthropoAgeAccel >0 indicates accelerated aging.
- AnthropoAgeAccel ≤0 indicates non-accelerated (decelerated or delayed) aging.

These metrics were trained in NHANES-III and internally validated in NHANES-IV for all-cause and cause-specific mortality. They have since been thoroughly validated in diverse populations (the U.S., Mexico, China, England, Costa Rica, India) and for multiple outcomes (new-onset of functional decline and age-related diseases, cognitive decline, frailty, mortality risk) (7–9).

#### 2 Models for associations with AnthropoAgeAccel

To leverage information from both baseline and resurvey, we used the following modelling approaches:

##### a) Mixed-effects linear model (main analysis)

This model was performed in 7,346 participants with complete AnthropoAgeAccel at both baseline and resurvey, and with available predictors in at least one of the interviews. *The purpose of this model was to assess predictors of AnthropoAgeAccel across baseline and resurvey and to explore variations in these effects over time through time interactions*.

The model includes a random intercept for subject ID to account for repeated measurements across baseline and resurvey.

$$Y_{ij} = (\beta_0 + u_j) + \beta_1 X_{1ij} + \beta_2 X_{2ij} + \cdots + \beta_p X_{pij} + \varepsilon_{ij}$$

Where:

- $Y_{ij}$ is the AnthropoAgeAccel for the $i-th$ measurement of the $j-th$ individual.
- $\beta_0$ is the overall (common) intercept for all individuals.
- $u_j$ is the individual-level random intercept, which accounts for intra-subject correlation.
- $X_{1ij}$, $X_{2ij}$ … $X_{pij}$ are the $i-th$ measurements of the $j-th$ individual for the following $p$ predictors:
  - ***Follow-up time*** (years).
  - ***Age*** (years).
  - ***Sex***: women (reference) and men.
  - ***District of residence***: Coyoacán (reference) and Iztapalapa.
  - ***Education level***: no formal education (reference), primary, secondary, tertiary.
  - ***Social development index***: very low (reference), low, medium, high.
  - ***Smoking***: never (reference), former, current.
  - ***Alcohol consumption***: never (reference), former, current.
  - ***Sleep duration per night***: 6-8 hours (reference), <6 hours, >8 hours.
  - ***Physical activity level***: none (reference), <3 times/week, ≥3 times/week.
  - ***Diabetes category***: normoglycemia (reference), prediabetes, treated T2D, untreated T2D.
  - ***Hypertension category***: no hypertension (reference), treated HT, untreated HT.
  - ***Other comorbidities***: none (reference), ≥1.
- $\beta_1$, $\beta_2$ … $\beta_p$ are the effect estimates associated with each predictor.
- $\varepsilon_{ij}$ is the random error for the $i-th$ measurement of the $j-th$ individual.

Whenever multiplicative interactions are included:

$$Y_{ij} = (\beta_0 + u_j) + \beta_1 X_{1ij} + \beta_2 X_{2ij} + \cdots + \beta_p X_{pij} + \beta_{p+1}(X_{1ij} * X_{2ij}) + \varepsilon_{ij}$$

Where:

- $\beta_{p+1}$ is the effect estimate associated with the multiplicative interaction.
- $X_{1ij}$ and $X_{2ij}$ are the interacting variables (usually follow-up time with another predictor).

The results of this model are available in **Table 3**. This model was replicated as a mixed-effects logistic model for accelerated aging (AnthropoAgeAccel > 0) prediction in **Supplementary Table 7**. These models were conducted using the *lme4 (10)*, *lmerTest* (11) and *glmmTMB* (12) R packages.

##### b) Conventional linear model

This model was performed in 142,984 participants with complete AnthropoAgeAccel and predictors at baseline (no resurvey information was used). *The purpose of this model was to replicate mixed-models in a cross-sectional setting to leverage the larger baseline sample size.*

$$Y_i = \beta_0 + \beta_1 X_{1i} + \cdots + \beta_p X_{pi} + \varepsilon_i$$

The predictors assessed in this model are the same as in the previous two, apart from follow-up time. This model was included as a sensitivity analysis in **Supplementary Table 8**.

##### c) Baseline-adjusted linear model

This model was performed in 7,297 participants with complete AnthropoAgeAccel at both baseline and resurvey, and with complete predictors at baseline. *The purpose of this model was to assess baseline predictors of resurvey AnthropoAgeAccel, conditional on baseline AnthropoAgeAccel (i.e., among those with similar values of baseline AnthropoAgeAccel)*.

$${Y_i}_{resurvey} = {Y_i}_{baseline} + \beta_0 + \beta_1 {X_{1i}}_{baseline} + \cdots + \beta_p {X_{pi}}_{baseline} + \varepsilon_i$$

Where:

- ${Y_i}_{resurvey}$ is AnthropoAgeAccel at resurvey for the $i-th$ individual.
- ${Y_i}_{baseline}$ is AnthropoAgeAccel at baseline for the $i-th$ individual.
- ${X_{1i}}_{baseline} \ldots {X_{pi}}_{baseline}$ are the predictors (same as above) at baseline for the $i-th$ individual.
- $\beta_1 \ldots \beta_p$ are the effect estimates associated with each baseline predictor.
- $\varepsilon_{ij}$ is the random error for the $i-th$ individual.

This model was included as a sensitivity analysis in **Supplementary Table 9**.

#### 3 Self-reported monthly income

Self-reported individual monthly income (Mexican pesos, MXN) was obtained from all participants at baseline and resurvey. We did not include this variable in the main analysis because ~64% of women reported no income ($0 MXN) at baseline. However, we provide a visualization of associations between self-reported monthly income and AnthropoAgeAccel in **Supplementary Figure 13**.

##### Inflation adjustment

For longitudinal associations, monthly income was adjusted for inflation to enable comparisons between baseline and resurvey, scaling all salaries to their 2024-equivalent values (latest information available). This adjustment was based on the Consumer Price Index (CPI), an indicator that measures the average change over time in the prices paid by urban households for a fixed basket of goods & services (13,14). We used the *WDI* R package to access 1998-2024 Mexican CPI values (15).

In our data, we set the 2024 CPI (184.4) as the reference and calculated a yearly correction factor by dividing 184.4 by each year’s CPI. We then multiplied monthly salaries by this correction factor to obtain inflation-adjusted incomes, as shown in the following table:

| **Year** | | **CPI** | **Correction factor** $(184.4/CPI)$ | **Average monthly income (MXN)** | |
| --- | --- | --- | --- | --- | --- |
| | | | | **Unadjusted** | **Inflation-adjusted** *(Unadjusted × correction)* |
| **Baseline** | 1998 | 49.60 | 3.72 | 980.25 | 3,646.53 |
| | 1999 | 57.82 | 3.19 | 1,227.71 | 3,916.39 |
| | 2000 | 63.31 | 2.91 | 1,550.54 | 4,512.07 |
| | 2001 | 67.34 | 2.74 | 1,688.43 | 4,626.30 |
| | 2002 | 70.73 | 2.61 | 1,225.93 | 3,199.68 |
| | 2003 | 73.95 | 2.49 | 1,240.76 | 3,089.49 |
| **Resurvey** | 2015 | 77.42 | 2.38 | 1,541.89 | 3,669.70 |
| | 2016 | 119.41 | 1.54 | 3,418.12 | 5,263.90 |
| | 2017 | 122.78 | 1.50 | 2,580.09 | 3,870.14 |
| | 2018 | 130.20 | 1.42 | 3,361.51 | 4,773.34 |
| | 2019 | 136.58 | 1.35 | 3,117.29 | 4,208.34 |

For reference, $1,500 MXN were approximately equal to $150 USD in 1998, while $5,575 MXN were approximately equal to $300 USD in 2024.

Inflation-adjusted incomes were divided into the following categories: ***<5,575 MXN, 5,575-11,150 MXN, 11,150-16,725 MXN, ≥16,725 MXN*** (1998-equivalent: <1,500, 1,500-3,000, 3,000-4,500, ≥4,500 MXN). We plotted these categories against mean AnthropoAgeAccel (**Supplementary Fig. 13**). ***Participants who reported having no income (~64% of women) were omitted from the visualization.***

#### 4 Health service provider

In addition to other sociodemographic data, participants were also asked about their main health service provider. We did not use this variable as a socioeconomic status indicator in the main analyses because it was only asked of residents of Iztapalapa district at baseline (fully available at resurvey). However, we provide a visualization of cross-sectional and longitudinal associations between health service provider and AnthropoAgeAccel in **Supplementary Figure 13**.

Health care provider categories: Secretariat of Health (SSA), Mexican Social Security Institute (IMSS), Institute for Social Security and Services for State Workers (ISSSTE), Secretariat of National Defense (SEDENA), Secretariat of the Navy (SEMAR, formerly known as SECMAR), PEMEX (Mexican state-owned petroleum corporation), National Institute of Indigenous Peoples (INPI, formerly known as INI), private physician, medic dispensaries, or other. At resurvey, the category ‘Seguro Popular’ was added.

The Mexican health system is comprised of public and private sectors, and the public sector is further divided into contributory (social security) and non-contributory institutions (16). We grouped health care providers into the following categories:

- **Private** (*private physician)*. Completely funded by users, whether through private physicians or private health insurance companies.
- **Public contributory** (*IMSS*, *ISSSTE*, *SEDENA*, *SEMAR*, *PEMEX*). Comprised of institutions that provide health services to their workers. They are funded by contributions from the employer, the workers and the federal government.
- **Public non-contributory** (*SSA* and *INPI* at baseline; *SSA*, *INPI* and *Seguro Popular* at resurvey). Completely funded by the government, comprised of institutions that provide healthcare coverage to all individuals without insurance or social security, such as informal workers. The National Commission of Social Protection in Health, better known as *Seguro Popular* (People’s Health Insurance) was created in 2003 and replaced by *INSABI* (National Institute of Health for Welfare) in 2019, and by *IMSS-Bienestar* in 2023 (17,18).
- **Other** (*other* or *medic dispensaries*). ***This category was omitted due to limited sample size***. Medic dispensaries are community health facilities that offer basic medical care and medications for free or at a very low cost, designed to provide healthcare to vulnerable populations. They include non-profit, charitable, or religious organizations and low-cost private models (19).

### SUPPLEMENTARY TABLES

#### TABLE S1. ICD-10 codes for underlying causes of death

| ***Underlying cause of death*** | ***ICD-10 codes (and number of deaths)*** |
| --- | --- |
| ***Cardiac*** *(n=7052)* | *I011 (1), I018 (1), I050 (6), I051 (2), I059 (28), I060 (1), I069 (3), I070 (1), I071 (5), I079 (2), I080 (6), I081 (1), I091 (2), I099 (23), I110 (307), I119 (56), I200 (5), I209 (9), I210 (33), I211 (21), I212 (1), I213 (3), I214 (1), I219 (5135), I220 (2), I221 (1), I229 (1), I248 (4), I249 (96), I251 (144), I252 (1), I255 (3), I258 (18), I259 (298), I270 (10), I272 (5), I279 (25), I289 (2), I301 (1), I309 (1), I318 (1), I319 (1), I330 (8), I340 (6), I348 (1), I349 (1), I350 (24), I351 (3), I358 (5), I359 (2), I38X (18), I420 (19), I421 (1), I426 (2), I429 (3), I441 (1), I442 (14), I443 (10), I453 (1), I458 (1), I459 (1), I460 (1), I461 (1), I469 (17), I471 (7), I472 (5), I482 (1), I489 (16), I48X (21), I490 (18), I499 (40), I500 (141), I501 (21), I509 (251), I515 (2), I517 (2), I518 (4), I519 (13), Q210 (1), Q213 (1), Q231 (1), Q238 (1), Q248 (2), R570 (97)* |
| ***Cerebrovascular*** *(n=1988)* | *F019 (12), G459 (1), I600 (3), I602 (1), I608 (3), I609 (126), I610 (1), I612 (3), I614 (4), I615 (3), I618 (1), I619 (449), I620 (15), I629 (10), I633 (8), I634 (56), I635 (27), I638 (3), I639 (204), I64X (279), I652 (1), I669 (10), I671 (16), I672 (4), I673 (1), I674 (10), I678 (271), I679 (336), I690 (2), I691 (2), I693 (18), I694 (27), I698 (81)* |
| ***Other vascular*** *(n=608)* | *E105 (1), E115 (58), E145 (52), I260 (3), I269 (148), I702 (1), I709 (5), I710 (4), I712 (1), I713 (8), I714 (9), I718 (3), I719 (2), I720 (1), I729 (2), I731 (1), I739 (11), I740 (1), I741 (1), I743 (1), I771 (37), I776 (2), I779 (2), I802 (10), I803 (6), I822 (1), I828 (2), I829 (6), I830 (1), I872 (13), I879 (1), I888 (1), I890 (1), I99X (7), K550 (175), K551 (1), K552 (3), K559 (25), K761 (1)* |
| ***Renal*** *(n=3690)* | *E102 (12), E112 (1319), E122 (1), E142 (525), I120 (296), I129 (3), I130 (6), I131 (3), I132 (42), I139 (2), N002 (1), N009 (16), N039 (46), N049 (2), N059 (15), N10X (3), N119 (1), N12X (14), N133 (2), N139 (2), N142 (1), N151 (19), N170 (2), N179 (195), N180 (21), N185 (41), N189 (415), N19X (117), N200 (8), N201 (1), N202 (2), N281 (1), N289 (8), N300 (1), N309 (3), N390 (539), Q612 (1), Q613 (2), Q619 (1), Y841 (1)* |
| ***Acute diabetic crisis*** *(n=1135)* | *E100 (5), E101 (4), E110 (357), E111 (381), E120 (1), E121 (2), E140 (196), E141 (168), E162 (21)* |
| ***Hepatobiliary*** *(n=1678)* | *B162 (1), B169 (4), B171 (34), B181 (3), B182 (23), B189 (1), B190 (2), B199 (2), D134 (1), D136 (1), I81X (1), I850 (20), I859 (7), I864 (1), K563 (1), K701 (22), K703 (213), K704 (30), K709 (24), K711 (2), K716 (1), K720 (19), K721 (102), K729 (304), K739 (3), K740 (1), K742 (1), K743 (2), K744 (1), K745 (3), K746 (455), K750 (28), K754 (4), K759 (2), K760 (3), K764 (1), K766 (19), K767 (23), K768 (1), K769 (22), K800 (9), K801 (14), K802 (5), K803 (11), K804 (1), K805 (4), K810 (38), K811 (9), K818 (1), K819 (10), K820 (3), K821 (2), K822 (3), K823 (2), K828 (1), K829 (11), K830 (42), K831 (4), K839 (1), K851 (3), K852 (4), K858 (8), K859 (63), K85X (32), K861 (5), K868 (3), Q447 (1)* |
| ***Respiratory*** *(including respiratory infections) (n=5007)* | *A150 (1), A162 (12), A165 (1), A169 (2), B206 (2), B440 (1), B441 (1), B909 (1), E840 (1), E848 (1), J039 (1), J069 (2), J09 (3), J09X (1), J100 (2), J110 (1), J111 (1), J129 (7), J13X (1), J150 (1), J151 (3), J152 (2), J157 (2), J159 (95), J180 (177), J181 (116), J182 (7), J188 (2), J189 (1475), J209 (18), J22X (51), J348 (1), J399 (1), J40X (5), J42X (57), J439 (118), J440 (435), J441 (10), J448 (25), J449 (608), J459 (26), J46X (3), J47X (2), J60X (1), J64X (9), J65X (1), J677 (2), J679 (2), J690 (3), J80X (11), J81X (13), J841 (166), J848 (1), J849 (13), J850 (2), J852 (2), J869 (11), J90X (10), J939 (2), J942 (1), J948 (1), J949 (1), J960 (14), J961 (4), J969 (10), J980 (2), J981 (2), J984 (41), J985 (5), J988 (21), J989 (3), Q311 (1), U071 (877), U072 (492), U099 (1)* |
| ***Infective*** *(excluding respiratory infections) (n=1832)* | *A047 (6), A060 (1), A090 (45), A099 (86), A09X (22), A170 (3), A180 (1), A181 (2), A182 (1), A183 (1), A199 (4), A415 (1), A418 (1), A419 (369), A480 (1), A483 (1), A498 (1), A810 (2), A86X (2), B200 (1), B201 (1), B207 (4), B208 (9), B210 (2), B212 (1), B218 (1), B227 (1), B238 (7), B24X (5), B259 (1), B373 (1), B377 (1), B451 (1), B462 (1), B465 (2), B690 (2), B699 (1), B948 (2), B99X (1), G009 (5), G039 (5), G042 (2), G049 (10), G060 (2), H440 (1), H664 (1), H669 (1), K052 (1), K223 (3), K228 (2), K251 (5), K252 (2), K254 (38), K255 (22), K256 (5), K259 (20), K264 (17), K265 (10), K266 (1), K269 (5), K272 (1), K274 (7), K275 (4), K290 (19), K291 (4), K292 (1), K295 (10), K296 (3), K297 (9), K318 (19), K352 (10), K353 (6), K358 (7), K359 (2), K37X (8), K572 (4), K573 (4), K578 (18), K579 (35), K610 (7), K611 (1), K612 (1), K650 (41), K658 (6), K659 (111), K920 (81), K921 (7), K922 (331), L020 (1), L021 (5), L022 (9), L023 (4), L024 (2), L029 (1), L031 (11), L032 (1), L038 (1), L039 (7), L088 (2), L089 (85), L892 (1), L899 (44), L89X (10), L984 (26), M009 (3), M600 (2), M725 (1), M726 (25), M798 (46), M869 (3), N410 (1), N498 (11), N499 (1), N719 (5), N739 (3), N764 (1), N768 (1), R572 (9)* |

| ***Underlying cause of death*** | ***ICD-10 codes (and number of deaths)*** |
| --- | --- |
| ***Neoplastic*** *(n=3830)* | *C009 (1), C01X (1), C029 (19), C049 (1), C050 (1), C059 (1), C069 (3), C07X (7), C089 (1), C099 (2), C109 (4), C119 (4), C139 (1), C140 (8), C142 (1), C159 (35), C160 (5), C163 (1), C169 (337), C170 (18), C179 (2), C180 (1), C181 (1), C182 (4), C183 (1), C184 (2), C187 (4), C189 (201), C19X (9), C20X (33), C210 (3), C211 (1), C220 (92), C221 (47), C227 (1), C229 (188), C23X (52), C240 (16), C241 (11), C248 (3), C249 (28), C250 (39), C252 (1), C258 (1), C259 (181), C260 (3), C261 (2), C269 (4), C310 (1), C311 (1), C319 (1), C329 (27), C33X (3), C340 (1), C348 (1), C349 (270), C37X (1), C382 (1), C383 (2), C384 (3), C402 (3), C410 (1), C411 (1), C412 (4), C414 (1), C419 (10), C435 (1), C437 (2), C438 (1), C439 (28), C442 (1), C443 (2), C444 (3), C445 (1), C447 (3), C449 (21), C450 (2), C451 (2), C457 (2), C459 (8), C469 (1), C479 (1), C480 (14), C482 (8), C490 (2), C492 (4), C493 (1), C495 (2), C499 (26), C509 (328), C519 (12), C52X (2), C530 (1), C531 (2), C539 (173), C541 (35), C549 (2), C55X (15), C56X (143), C609 (2), C61X (275), C629 (3), C64X (131), C65X (1), C679 (55), C680 (4), C689 (1), C709 (2), C710 (22), C711 (1), C715 (1), C717 (2), C718 (3), C719 (56), C720 (1), C729 (1), C73X (50), C741 (1), C749 (1), C751 (2), C753 (1), C759 (3), C760 (17), C761 (1), C762 (10), C763 (4), C764 (1), C765 (3), C767 (1), C779 (1), C780 (11), C786 (9), C787 (18), C788 (3), C793 (3), C794 (3), C795 (1), C796 (1), C798 (7), C799 (1), C800 (49), C809 (38), C80X (5), C811 (1), C817 (1), C819 (16), C822 (1), C829 (2), C830 (1), C831 (1), C833 (22), C838 (1), C839 (4), C844 (1), C845 (5), C851 (2), C857 (2), C859 (85), C880 (2), C900 (69), C901 (1), C902 (1), C910 (29), C911 (7), C919 (5), C920 (43), C921 (11), C922 (1), C924 (1), C927 (4), C929 (6), C930 (1), C950 (2), C959 (7), C969 (1), C97X (2), D370 (1), D371 (6), D372 (1), D374 (10), D376 (18), D377 (13), D380 (2), D381 (11), D383 (2), D391 (5), D397 (1), D410 (2), D414 (2), D419 (1), D429 (1), D430 (22), D431 (2), D432 (3), D440 (2), D449 (1), D483 (1), D486 (1), D487 (12), D489 (3)* |
| ***Ill-defined*** *(n=671)* | *E86X (13), E870 (2), E872 (27), E874 (1), R040 (1), R048 (1), R092 (1), R100 (4), R11X (1), R13X (1), R190 (1), R31X (1), R54X (3), R568 (2), R571 (31), R578 (3), R579 (3), R58X (8), R630 (1), R64X (2), R688 (35), R69X (2), R91X (1), R99X (526)* |
| ***Other medical deaths*** *(n=987)* | *D181 (1), D27X (1), D320 (4), D329 (14), D352 (3), D369 (1), D420 (1), D464 (1), D467 (1), D469 (15), D471 (2), D472 (1), D474 (1), D479 (1), D529 (1), D530 (1), D539 (2), D589 (1), D594 (1), D619 (9), D62X (1), D649 (17), D65X (2), D682 (1), D691 (1), D693 (2), D694 (1), D695 (1), D696 (4), D699 (3), D70X (3), D733 (1), D739 (1), D762 (1), E035 (1), E039 (22), E049 (1), E055 (2), E059 (4), E065 (1), E116 (7), E119 (17), E129 (1), E146 (6), E149 (13), E230 (1), E249 (2), E271 (1), E279 (1), E43X (14), E440 (1), E46X (9), E500 (1), E509 (1), E660 (1), E725 (1), E806 (1), E835 (1), E871 (2), E875 (5), E876 (1), E878 (13), E889 (1), F03X (37), F09X (1), F102 (5), F182 (1), F209 (2), F322 (1), F329 (3), G10X (6), G112 (1), G121 (1), G122 (21), G20X (43), G219 (2), G231 (1), G300 (1), G301 (9), G309 (18), G310 (1), G312 (1), G319 (2), G35X (2), G379 (1), G403 (3), G406 (1), G409 (15), G419 (3), G439 (1), G473 (1), G589 (2), G603 (1), G610 (5), G700 (1), G709 (1), G710 (2), G712 (1), G809 (1), G822 (1), G919 (7), G931 (15), G934 (10), G935 (1), G936 (2), G937 (1), G938 (1), G939 (1), G958 (2), G959 (2), I10X (7), K039 (1), K088 (1), K102 (2), K137 (1), K20X (2), K219 (1), K220 (1), K222 (1), K311 (3), K316 (1), K319 (3), K389 (3), K400 (1), K403 (12), K404 (2), K409 (5), K413 (3), K419 (1), K420 (6), K421 (2), K429 (3), K430 (3), K439 (5), K440 (1), K449 (1), K460 (12), K461 (2), K469 (7), K509 (2), K513 (1), K519 (2), K529 (7), K560 (10), K562 (9), K564 (1), K566 (137), K567 (2), K593 (9), K628 (1), K630 (1), K631 (41), K632 (7), K635 (1), K638 (2), K639 (9), K661 (2), K669 (1), K909 (1), K914 (1), K918 (1), K931 (1), L100 (2), L108 (1), L109 (1), L511 (3), L512 (6), L905 (11), L921 (1), L958 (1), L97X (1), L988 (1), L989 (2), M050 (2), M068 (1), M069 (29), M100 (2), M109 (1), M139 (2), M165 (1), M199 (2), M259 (1), M300 (1), M311 (3), M313 (1), M319 (1), M321 (5), M329 (2), M331 (2), M340 (1), M348 (1), M349 (1), M350 (1), M469 (1), M471 (2), M623 (38), M799 (1), M809 (4), M819 (5), M844 (1), M993 (1), N40X (20), N823 (3), N859 (1), N939 (1), N948 (1), O622 (1), O720 (1)* |
| ***External*** *(accidents, violence) (n=620)* | *S068 (1), S720 (1), S729 (2), T07X (1), T874 (1), V011 (1), V029 (1), V031 (2), V041 (1), V049 (2), V051 (1), V059 (1), V093 (3), V099 (121), V149 (1), V182 (1), V209 (1), V299 (2), V439 (1), V489 (1), V494 (2), V496 (1), V499 (15), V580 (1), V581 (1), V719 (1), V785 (1), V799 (1), V878 (6), V892 (10), V899 (4), W018 (1), W040 (1), W050 (1), W060 (1), W100 (19), W101 (1), W104 (2), W105 (2), W108 (2), W126 (1), W130 (19), W134 (4), W135 (1), W138 (1), W139 (3), W170 (6), W172 (1), W174 (2), W176 (1), W178 (2), W179 (1), W18 (1), W180 (15), W181 (1), W184 (4), W188 (1), W189 (1), W190 (20), W194 (2), W195 (1), W198 (1), W199 (6), W200 (1), W206 (1), W228 (1), W250 (1), W314 (1), W340 (1), W370 (1), W557 (1), W704 (1), W744 (2), W748 (4), W769 (1), W780 (3), W789 (1), W799 (1), W808 (1), W849 (2), W87 (1), W871 (1), W878 (2), X09 (1), X090 (4), X094 (1), X099 (1), X219 (1), X314 (1), X360 (1), X440 (1), X449 (1), X459 (1), X470 (1), X53 (2), X530 (4), X539 (1), X590 (18), X594 (1), X598 (1), X599 (69), X650 (1), X680 (1), X700 (9), X702 (1), X708 (1), X740 (5), X780 (3), X800 (2), X840 (1), X841 (1), X910 (2), X912 (1), X914 (2), X950 (4), X954 (19), X955 (1), X959 (1), X990 (8), X994 (6), X999 (2), Y010 (1), Y018 (1), Y040 (1), Y044 (3), Y048 (1), Y084 (1), Y090 (2), Y094 (1), Y099 (2), Y14 (1), Y159 (1), Y200 (1), Y239 (1), Y240 (1), Y244 (3), Y245 (1), Y248 (1), Y249 (2), Y260 (2), Y280 (1), Y300 (1), Y330 (1), Y334 (2), Y338 (1), Y340 (7), Y344 (11), Y345 (1), Y346 (1), Y348 (4), Y349 (18), Y405 (1), Y579 (4), Y609 (1), Y834 (1), Y835 (1), Y838 (1), Y839 (8), Y846 (1), Y86X (3), Y899 (1)* |

#### TABLE S2. Baseline and resurvey population characteristics (n = 7,346)

Median (IQR) or percentages are shown. *Non-Accel: AnthropoAgeAccel ≤0; Accelerated: AnthropoAgeAccel >0.*

| **Total n = 7,346<br>Interviews = 13,974** | **Complete baseline data (n = 7,297)** | | | **Complete resurvey data (n = 6,677)** | | |
| --- | --- | --- | --- | --- | --- | --- |
| **Characteristic** | **Overall**<br>n = 7,297 | **Non-Accel**<br>n = 4,089 | **Accelerated**<br>n = 3,208 | **Overall**<br>n = 6,677 | **Non-Accel**<br>n = 3,762 | **Accelerated**<br>n = 2,915 |
| **Years since baseline**[1] | - | - | - | 15.2 (14.3, 18.2) | 15.3 (14.3, 18.3) | 14.9 (14.2, 17.8) |
| **Chronological Age (years)** | 49 (42, 58) | 50 (42, 58) | 49 (42, 58) | 65 (57, 73) | 65 (58, 73) | 65 (57, 74) |
| **AnthropoAge (years)** | 49 (41, 58) | 48 (40, 56) | 51 (43, 60) | 66 (58, 75) | 64 (57, 73) | 69 (60, 78) |
| **AnthropoAgeAccel (years)** | -0.33 (-1.69, 1.25) | -1.50 (-2.46, -0.74) | 1.51 (0.66, 2.95) | -0.37 (-1.78, 1.29) | -1.58 (-2.54, -0.76) | 1.59 (0.67, 3.05) |
| **Height (cm)** | 154 (149, 161) | 155 (150, 162) | 153 (148, 159) | 152 (148, 159) | 154 (149, 160) | 151 (146, 157) |
| **Weight (kg)** | 70 (62, 78) | 68 (61, 75) | 72 (63, 83) | 66 (58, 75) | 66 (59, 74) | 67 (56, 78) |
| **Waist Circumference (cm)** | 94 (87, 101) | 90 (84, 95) | 101 (94, 108) | 98 (91, 106) | 96 (90, 101) | 105 (95, 113) |
| **Hip Circumference (cm)** | 104 (98, 111) | 102 (98, 107) | 108 (100, 116) | 104 (98, 111) | 103 (98, 108) | 107 (98, 117) |
| **Body Mass Index ($kg/m^2$)** | 28.8 (26.1, 32.0) | 27.9 (25.9, 30.1) | 31.2 (26.6, 35.0) | 28.0 (25.1, 31.4) | 27.6 (25.4, 29.9) | 29.4 (23.9, 34.1) |
| **Waist-to-Height Ratio** | 0.60 (0.56, 0.65) | 0.58 (0.54, 0.61) | 0.66 (0.61, 0.70) | 0.64 (0.59, 0.69) | 0.62 (0.58, 0.65) | 0.70 (0.64, 0.75) |
| **Wasit-Hip Ratio** | 0.89 (0.85, 0.94) | 0.87 (0.83, 0.92) | 0.92 (0.88, 0.97) | 0.94 (0.90, 0.98) | 0.92 (0.89, 0.96) | 0.96 (0.92, 1.00) |
| **Women**[2] | 71.0% | 69.9% | 72.3% | 71.8% | 69.9% | 74.3% |
| **Iztapalapa residents**[2] | 50.9% | 48.8% | 53.7% | 51.5% | 48.8% | 55.0% |
| **Education level** | | | | | | |
| No formal education | 10.4% | 8.6% | 12.8% | 14.7% | 12.2% | 17.9% |
| Primary | 53.5% | 51.6% | 55.8% | 47.8% | 45.7% | 50.4% |
| Secondary | 24.3% | 26.1% | 21.9% | 30.7% | 34.5% | 26.0% |
| Tertiary | 11.9% | 13.7% | 9.5% | 6.8% | 7.6% | 5.8% |
| **Social Development Index**[2] | | | | | | |
| Very low | 25.7% | 23.3% | 28.7% | 25.8% | 23.0% | 29.4% |
| Low | 53.7% | 55.0% | 52.1% | 53.8% | 55.2% | 51.9% |
| Medium | 17.6% | 18.1% | 16.9% | 17.5% | 18.4% | 16.5% |
| High | 3.0% | 3.6% | 2.3% | 2.9% | 3.4% | 2.3% |
| **Smoking status** | | | | | | |
| Never | 53.4% | 51.8% | 55.4% | 51.2% | 49.1% | 53.9% |
| Former | 17.3% | 18.3% | 16.1% | 34.9% | 36.8% | 32.4% |
| Current | 29.3% | 29.8% | 28.5% | 13.9% | 14.0% | 13.8% |

| **Total n = 7,346<br>Interviews = 13,974** | **Complete baseline data (n = 7,297)** | | | **Complete resurvey data (n = 6,677)** | | |
| --- | --- | --- | --- | --- | --- | --- |
| **Characteristic** | **Overall**<br>n = 7,297 | **Non-Accel**<br>n = 4,089 | **Accelerated**<br>n = 3,208 | **Overall**<br>n = 6,677 | **Non-Accel**<br>n = 3,762 | **Accelerated**<br>n = 2,915 |
| **Alcohol consumption** | | | | | | |
| Never | 19.4% | 18.9% | 20.1% | 12.2% | 11.3% | 13.3% |
| Former | 5.9% | 6.1% | 5.6% | 34.7% | 33.4% | 36.5% |
| Current | 74.7% | 75.0% | 74.3% | 53.1% | 55.4% | 50.2% |
| **Physical activity** | | | | | | |
| None | 78.9% | 75.0% | 83.8% | 79.2% | 76.1% | 83.2% |
| <3/week | 7.3% | 8.1% | 6.2% | 5.3% | 5.6% | 4.9% |
| +3/week | 13.8% | 16.8% | 10.0% | 15.5% | 18.3% | 12.0% |
| **Hours slept per night** | | | | | | |
| <6 h | 8.6% | 9.0% | 7.9% | 12.4% | 12.6% | 12.0% |
| 6-8 h | 81.5% | 81.4% | 81.5% | 70.1% | 71.1% | 68.8% |
| >8 h | 10.0% | 9.6% | 10.5% | 17.6% | 16.3% | 19.2% |
| **Diabetes category**[3] | | | | | | |
| Normoglycemia | 79.9% | 83.6% | 75.1% | 57.6% | 60.2% | 54.2% |
| Prediabetes (IEC) | 5.9% | 4.4% | 7.9% | 5.9% | 5.8% | 5.9% |
| Treated diabetes | 7.1% | 6.5% | 8.0% | 30.4% | 28.4% | 33.0% |
| Untreated diabetes | 7.0% | 5.5% | 9.0% | 6.2% | 5.5% | 7.0% |
| **Hypertension category**[4] | | | | | | |
| No hypertension | 61.8% | 64.4% | 58.3% | 33.1% | 34.7% | 31.0% |
| Treated hypertension | 12.2% | 10.8% | 13.9% | 38.4% | 37.4% | 39.8% |
| Untreated hypertension | 26.1% | 24.7% | 27.8% | 28.5% | 27.9% | 29.3% |
| **Other diseases** | 13.4% | 13.8% | 12.8% | 24.9% | 23.9% | 26.1% |
| **Post-resurvey follow-up** | | | | | | |
| Follow-up time (years) | - | - | - | 5.2 (4.2, 6.3) | 5.1 (4.2, 6.2) | 5.3 (4.3, 6.5) |
| Mortality | - | - | - | 11.3% | 9.5% | 13.7% |

[1]Number of years elapsed from the baseline assessment in 1998-2004 to the resurvey assessment in 2015-2019.

[2]Sex, district of residence and SDI were treated as a fixed variables between baseline and resurvey (i.e., same value at both interviews).

[3]Prediabetes is defined as hemoglobin A1c values ≥6.0 and <6.5%, without prior diabetes diagnosis. Diabetes is defined as those with prior diagnosis or with A1c values ≥6.5%, these participants were further classified into treated or untreated based on their self-reported use of any glucose-lowering drug.

[4]Hypertension was defined as those with prior diagnosis, systolic blood pressure ≥140 mmHg or diastolic blood pressure ≥90 mmHg, these participants were further classified into treated or untreated based on their self-reported use of any anti-hypertensive drug.

#### TABLE S3. AnthropoAgeAccel mortality risk estimates by sex and level of adjustment

Hazard ratios with 95% CIs for each 1-SD increase in AnthropoAgeAccel. To facilitate comparisons across biological aging studies, we also show adjusted estimates for 1-year increases in AnthropoAgeAccel and for accelerated aging (AnthropoAgeAccel >0).

Separate estimates for the overall, male and female populations are shown (white, blue and red rows, respectively). We additionally adjusted for Waist-Hip Ratio as a sensitivity analysis; these models showed no evidence of multicollinearity (VIF < 5).

| | **AnthropoAgeAccel per 1-SD** | | | | **Per 1-year** | **Accelerated** |
|---|---|---|---|---|---|---|
| ***Cause*** | **Adjusted by: CA** | **+ SES, lifestyle[1,2]** | **+ Comorbidities[3]** | **+ Waist-Hip Ratio** | **+ Comorbidities[3]** | **+ Comorbidities[3]** |
| ***All-cause*** | 1.18 (1.17–1.19) | 1.16 (1.15–1.18) | 1.14 (1.13–1.15) | 1.13 (1.12–1.15) | 1.05 (1.05–1.06) | 1.25 (1.22–1.28) |
| | 1.13 (1.11–1.14) | 1.12 (1.10–1.13) | 1.11 (1.09–1.12) | 1.10 (1.08–1.12) | 1.04 (1.03–1.04) | 1.17 (1.13–1.22) |
| | 1.23 (1.22–1.25) | 1.21 (1.19–1.23) | 1.18 (1.16–1.20) | 1.18 (1.16–1.21) | 1.06 (1.06–1.07) | 1.30 (1.26–1.34) |
| ***Cardiovascular*** | 1.15 (1.13–1.17) | 1.14 (1.12–1.16) | 1.12 (1.10–1.14) | 1.11 (1.09–1.13) | 1.04 (1.04–1.05) | 1.19 (1.14–1.24) |
| | 1.10 (1.07–1.13) | 1.09 (1.06–1.12) | 1.08 (1.05–1.11) | 1.06 (1.03–1.10) | 1.03 (1.02–1.04) | 1.14 (1.07–1.21) |
| | 1.21 (1.18–1.24) | 1.19 (1.16–1.22) | 1.16 (1.13–1.19) | 1.19 (1.15–1.22) | 1.06 (1.05–1.07) | 1.22 (1.15–1.28) |
| ***Renal*** | 1.24 (1.21–1.28) | 1.20 (1.17–1.24) | 1.15 (1.12–1.18) | 1.13 (1.10–1.17) | 1.05 (1.04–1.07) | 1.32 (1.24–1.41) |
| | 1.15 (1.10–1.20) | 1.14 (1.09–1.19) | 1.11 (1.06–1.16) | 1.11 (1.06–1.17) | 1.04 (1.02–1.06) | 1.12 (1.01–1.24) |
| | 1.32 (1.27–1.38) | 1.26 (1.21–1.31) | 1.18 (1.14–1.23) | 1.15 (1.09–1.20) | 1.07 (1.05–1.08) | 1.48 (1.36–1.62) |
| ***Acute diabetic crisis*** | 1.25 (1.19–1.32) | 1.21 (1.15–1.28) | 1.16 (1.10–1.23) | 1.14 (1.08–1.21) | 1.06 (1.04–1.08) | 1.25 (1.11–1.41) |
| | 1.21 (1.12–1.31) | 1.19 (1.10–1.29) | 1.16 (1.07–1.25) | 1.17 (1.08–1.27) | 1.06 (1.03–1.09) | 1.23 (1.02–1.48) |
| | 1.30 (1.21–1.39) | 1.24 (1.16–1.33) | 1.18 (1.09–1.26) | 1.12 (1.03–1.22) | 1.06 (1.03–1.09) | 1.28 (1.10–1.49) |
| ***Hepatobiliary*** | 1.26 (1.21–1.31) | 1.23 (1.18–1.28) | 1.21 (1.16–1.27) | 1.16 (1.11–1.22) | 1.08 (1.06–1.09) | 1.49 (1.35–1.65) |
| | 1.24 (1.17–1.31) | 1.21 (1.15–1.28) | 1.21 (1.14–1.28) | 1.15 (1.08–1.22) | 1.07 (1.05–1.10) | 1.51 (1.32–1.73) |
| | 1.30 (1.22–1.38) | 1.26 (1.18–1.34) | 1.23 (1.16–1.32) | 1.21 (1.12–1.31) | 1.08 (1.06–1.11) | 1.49 (1.29–1.71) |

| | **AnthropoAgeAccel per 1-SD** | | | | **Per 1-year** | **Accelerated** |
|---|---|---|---|---|---|---|
| ***Cause*** | **Adjusted by: CA** | **+ SES, lifestyle[1,2]** | **+ Comorbidities[3]** | **+ Waist-Hip Ratio** | **+ Comorbidities[3]** | **+ Comorbidities[3]** |
| ***Respiratory*** | 1.24 (1.21–1.28) | 1.23 (1.20–1.26) | 1.22 (1.19–1.25) | 1.21 (1.18–1.24) | 1.08 (1.07–1.09) | 1.36 (1.29–1.44) |
| | 1.17 (1.13–1.22) | 1.16 (1.12–1.21) | 1.16 (1.12–1.20) | 1.15 (1.11–1.19) | 1.06 (1.04–1.07) | 1.26 (1.16–1.37) |
| | 1.33 (1.28–1.37) | 1.30 (1.25–1.35) | 1.28 (1.24–1.33) | 1.30 (1.25–1.36) | 1.10 (1.08–1.11) | 1.45 (1.34–1.57) |
| ***Infective*** | 1.21 (1.16–1.26) | 1.19 (1.14–1.24) | 1.17 (1.12–1.22) | 1.16 (1.11–1.22) | 1.06 (1.04–1.08) | 1.32 (1.20–1.44) |
| | 1.17 (1.10–1.25) | 1.16 (1.09–1.23) | 1.15 (1.08–1.22) | 1.15 (1.08–1.22) | 1.05 (1.03–1.08) | 1.29 (1.12–1.49) |
| | 1.25 (1.18–1.32) | 1.21 (1.15–1.29) | 1.18 (1.12–1.25) | 1.18 (1.10–1.26) | 1.07 (1.04–1.09) | 1.33 (1.18–1.50) |
| ***Neoplastic*** | 1.06 (1.02–1.09) | 1.05 (1.02–1.09) | 1.05 (1.02–1.08) | 1.05 (1.01–1.09) | 1.02 (1.01–1.03) | 1.07 (1.01–1.15) |
| | 1.02 (0.97–1.07) | 1.02 (0.97–1.07) | 1.02 (0.97–1.07) | 1.01 (0.96–1.06) | 1.01 (0.99–1.02) | 1.01 (0.91–1.13) |
| | 1.08 (1.04–1.12) | 1.08 (1.04–1.13) | 1.07 (1.03–1.11) | 1.07 (1.02–1.12) | 1.03 (1.01–1.04) | 1.11 (1.02–1.20) |
| ***Ill-defined or other*** | 1.17 (1.12–1.22) | 1.15 (1.10–1.21) | 1.14 (1.09–1.20) | 1.16 (1.10–1.22) | 1.05 (1.03–1.07) | 1.24 (1.12–1.36) |
| | 1.10 (1.03–1.18) | 1.09 (1.01–1.17) | 1.09 (1.01–1.16) | 1.08 (1.01–1.17) | 1.03 (1.00–1.06) | 1.12 (0.95–1.31) |
| | 1.22 (1.15–1.29) | 1.21 (1.14–1.28) | 1.20 (1.13–1.27) | 1.24 (1.16–1.33) | 1.07 (1.05–1.09) | 1.33 (1.17–1.50) |
| ***External*** | 1.07 (0.99–1.15) | 1.05 (0.97–1.13) | 1.05 (0.97–1.13) | 1.06 (0.98–1.15) | 1.02 (0.99–1.05) | 1.11 (0.94–1.30) |
| | 1.02 (0.93–1.13) | 1.01 (0.92–1.12) | 1.01 (0.92–1.12) | 1.03 (0.93–1.15) | 1.01 (0.97–1.04) | 1.00 (0.81–1.23) |
| | 1.14 (1.01–1.29) | 1.13 (0.99–1.27) | 1.11 (0.98–1.26) | 1.13 (0.97–1.30) | 1.04 (0.99–1.09) | 1.28 (1.00–1.64) |

[1]Socioeconomic status (SES) adjustments: education level (no formal education, primary, secondary, tertiary), district of residence (Iztapalapa or Coyoacán) and social development index as a continuous variable.

[2]Lifestyle adjustments: smoking (never, former, current), alcohol consumption (never, former, current) and level of physical activity (none, <3/week, ≥3/week).

[3]Number of self-reported chronic comorbidities, including diabetes, hypertension, heart attack, stroke, peripheral artery disease, chronic kidney disease, cirrhosis, peptic ulcer, emphysema, asthma, and any cancer.

#### TABLE S4. AnthropoAgeAccel added value by sex and level of adjustment

Likelihood ratio tests comparing CA alone vs CA + AnthropoAgeAccel Cox models to assess its added value. Log-likelihood ratios ($\chi^2$) and p-values for overall, male and female populations (white, blue and red rows) are shown, with progressive adjustments. Larger $\chi^2$ indicate greater improvement for AnthropoAgeAccel models.

| Cause | Adjusted by: CA | | + SES & lifestyle[1,2] | | + Comorbidities[3] | | + Waist-Hip Ratio | |
| --- | --- | --- | --- | --- | --- | --- | --- | --- |
| | $\chi^2$ | p-value | $\chi^2$ | p-value | $\chi^2$ | p-value | $\chi^2$ | p-value |
| ***All-cause*** | 902.66 | 2.6E-198 | 725.17 | 1E-159 | 569.79 | 6.2E-126 | 412.31 | 1.2E-91 |
| | 210.24 | 1.2E-47 | 179.97 | 4.9E-41 | 152.19 | 5.8E-35 | 113.75 | 1.5E-26 |
| | 767.77 | 5.5E-169 | 587.37 | 9.3E-130 | 446.66 | 3.9E-99 | 348.29 | 1E-77 |
| ***Cardiovascular*** | 210.33 | 1.2E-47 | 182.06 | 1.7E-41 | 136.51 | 1.5E-31 | 94.75 | 2.2E-22 |
| | 40.16 | 2.3E-10 | 38.21 | 6.4E-10 | 28.80 | 8E-08 | 16.50 | 4.9E-05 |
| | 198.67 | 4.1E-45 | 157.49 | 4E-36 | 120.18 | 5.8E-28 | 115.57 | 5.9E-27 |
| ***Renal*** | 203.89 | 3E-46 | 142.66 | 7E-33 | 82.27 | 1.2E-19 | 52.84 | 3.6E-13 |
| | 37.19 | 1.1E-09 | 30.13 | 4E-08 | 19.50 | 1E-05 | 19.41 | 1.1E-05 |
| | 189.17 | 4.8E-43 | 119.25 | 9.2E-28 | 64.66 | 8.9E-16 | 30.66 | 3.1E-08 |
| ***Acute diabetic crisis*** | 67.74 | 1.9E-16 | 48.35 | 3.6E-12 | 29.55 | 5.4E-08 | 17.84 | 2.4E-05 |
| | 20.73 | 5.3E-06 | 16.83 | 4.1E-05 | 12.31 | 4.5E-04 | 12.61 | 3.8E-04 |
| | 49.43 | 2.1E-12 | 32.62 | 1.1E-08 | 18.45 | 1.7E-05 | 6.96 | 0.008 |
| ***Hepatobiliary*** | 108.75 | 1.8E-25 | 81.99 | 1.4E-19 | 74.58 | 5.8E-18 | 35.97 | 2E-09 |
| | 50.08 | 1.5E-12 | 40.07 | 2.5E-10 | 38.76 | 4.8E-10 | 17.91 | 2.3E-05 |
| | 60.48 | 7.5E-15 | 44.82 | 2.2E-11 | 37.87 | 7.6E-10 | 23.18 | 1.5E-06 |
| ***Respiratory*** | 283.43 | 1.3E-63 | 237.76 | 1.2E-53 | 218.37 | 2.1E-49 | 173.08 | 1.6E-39 |
| | 73.02 | 1.3E-17 | 64.50 | 9.6E-16 | 61.21 | 5.1E-15 | 48.88 | 2.7E-12 |
| | 234.93 | 5E-53 | 191.27 | 1.7E-43 | 172.38 | 2.2E-39 | 145.69 | 1.5E-33 |
| ***Infective*** | 76.61 | 2.1E-18 | 60.37 | 7.9E-15 | 49.20 | 2.3E-12 | 37.58 | 8.8E-10 |
| | 23.59 | 1.2E-06 | 20.04 | 7.6E-06 | 17.98 | 2.2E-05 | 16.25 | 5.5E-05 |
| | 55.66 | 8.6E-14 | 40.67 | 1.8E-10 | 31.12 | 2.4E-08 | 21.77 | 3.1E-06 |
| ***Neoplastic*** | 11.86 | 5.7E-04 | 11.01 | 9E-04 | 9.01 | 0.003 | 7.35 | 0.007 |
| | 0.73 | 0.394 | 0.41 | 0.52 | 0.37 | 0.542 | 0.07 | 0.797 |
| | 13.55 | 2.3E-04 | 13.03 | 3.1E-04 | 9.76 | 0.002 | 6.90 | 0.009 |
| ***Ill-defined or other*** | 43.45 | 4.3E-11 | 35.68 | 2.3E-09 | 32.14 | 1.4E-08 | 31.64 | 1.9E-08 |
| | 6.88 | 0.009 | 5.14 | 0.023 | 4.90 | 0.027 | 4.22 | 0.04 |
| | 41.37 | 1.3E-10 | 36.69 | 1.4E-09 | 32.40 | 1.3E-08 | 35.40 | 2.7E-09 |
| ***External*** | 2.76 | 0.097 | 1.49 | 0.223 | 1.43 | 0.232 | 1.86 | 0.172 |
| | 0.23 | 0.634 | 0.05 | 0.822 | 0.08 | 0.78 | 0.41 | 0.521 |
| | 4.43 | 0.035 | 3.41 | 0.065 | 2.79 | 0.095 | 2.48 | 0.115 |

[1] Socioeconomic status (SES) adjustments: education level (no formal education, primary, secondary, tertiary), district of residence (Iztapalapa or Coyoacán) and social development index as a continuous variable.

[2] Lifestyle: smoking (never, former, current), alcohol intake (never, former, current) physical activity (none, <3, ≥3/week).

[3] Number of self-reported chronic comorbidities, including diabetes, hypertension, heart attack, stroke, peripheral artery disease, chronic kidney disease, cirrhosis, peptic ulcer, emphysema, asthma, and any cancer.

#### TABLE S5. New-onset of diseases at resurvey

Logistic regression models testing the associations between baseline AnthropoAgeAccel (per each 1-SD increase) and presence of diseases at resurvey, among participants who were free of disease at baseline interview to capture associations with **new-onset of disease.** All models are adjusted by baseline age, sex, district of residence, education level, social development index, smoking status, alcohol consumption and physical activity. Associations are presented as odds ratios (OR) with 95% confidence intervals (95% CI).

| Disease | N free at baseline | N cases at resurvey | Per 1-SD increase in AnthropoAgeAccel | | | |
| --- | --- | --- | --- | --- | --- | --- |
| | | | **OR** | **Lower-95%CI** | **Upper-95%CI** | **p-value** |
| **Hypertension** | 5,984 | 1,986 | 1.12 | 1.06 | 1.19 | 1.2E-04 |
| **Diabetes** | 6,677 | 1,686 | 1.39 | 1.31 | 1.47 | 5.8E-28 |
| **Cardiovascular Disease**[1] | 7,224 | 361 | 1.16 | 1.04 | 1.30 | 0.006 |
| **Chronic Kidney Disease** | 7,299 | 111 | 1.28 | 1.07 | 1.53 | 0.007 |
| **Cirrhosis** | 7,342 | 42 | 1.40 | 1.06 | 1.83 | 0.016 |
| **Chronic Respiratory Disease**[2] | 7,245 | 452 | 1.24 | 1.13 | 1.36 | 1.1E-05 |
| **Cancer**[3] | 7,270 | 220 | 0.91 | 0.78 | 1.06 | 0.208 |

[1]Cardiovascular disease definition includes participants with self-reported history of myocardial infarction (asked as heart attack at baseline interview) or stroke.

[2]Chronic respiratory disease definition includes self-reported history of asthma, chronic bronchitis, emphysema, or chronic obstructive pulmonary disease. Only self-reported history of asthma and emphysema were available at baseline.

[3]Cancer definition includes self-reported history of lung, cervical, breast, esophageal/stomach/intestinal, prostate, oral/nasal/throat, or other cancer

#### TABLE S6. Prevalent diseases at resurvey

Logistic regression models testing the association between baseline AnthropoAgeAccel (1-SD increase) and the presence of diseases at resurvey. These models include participants with complete covariate data, regardless of whether they were free of disease at baseline or not (prevalent disease). All models are adjusted by baseline age, sex, district of residence, education level, SDI, smoking, alcohol consumption and physical activity. Associations are presented as OR with 95% CIs.

| Disease | N | N cases resurvey | Per 1-SD increase in AnthropoAgeAccel | | | |
| --- | --- | --- | --- | --- | --- | --- |
| | | | **OR** | **Lower-CI** | **Upper-CI** | **p-value** |
| **Hypertension** | 7,346 | 3,162 | 1.20 | 1.14 | 1.26 | 3.7E-12 |
| **Diabetes** | 7,346 | 2,325 | 1.37 | 1.30 | 1.44 | 7.6E-31 |
| **Cardiovascular Disease**[1] | 7,346 | 407 | 1.14 | 1.03 | 1.26 | 0.013 |
| **Chronic Kidney Disease** | 7,346 | 113 | 1.25 | 1.05 | 1.50 | 0.014 |
| **Cirrhosis** | 7,346 | 43 | 1.42 | 1.09 | 1.85 | 0.010 |
| **Chronic Respiratory Disease**[2] | 7,346 | 518 | 1.22 | 1.12 | 1.34 | 9.3E-06 |
| **Cancer**[3] | 7,346 | 257 | 0.88 | 0.77 | 1.02 | 0.083 |
| **MMSE ≤24**[4] | | | | | | |
| Overall | 6,968 | 2,129 | 1.15 | 1.08 | 1.23 | 2.3E-05 |
| Women | 4,921 | 1,561 | 1.13 | 1.05 | 1.23 | 0.002 |
| Men | 2,047 | 568 | 1.19 | 1.05 | 1.34 | 0.006 |
| With some education[5] | 5,965 | 1,316 | 1.12 | 1.04 | 1.20 | 0.002 |

[1] Cardiovascular disease definition includes participants with self-reported history of myocardial infarction (asked as heart attack at baseline interview) or stroke.

[2] Chronic respiratory disease definition includes self-reported history of asthma, chronic bronchitis, emphysema, or chronic obstructive pulmonary disease. Only self-reported history of asthma and emphysema were available at baseline.

[3] Cancer definition includes self-reported history of lung, cervical, breast, esophageal/stomach/intestinal, prostate, oral/nasal/throat, or other cancer

[4] For the Mini-Mental State Examination (MMSE) ≤24 models, we excluded participants aged <50 or ≥100 years old, with a MMSE score of 0, or with a test duration of <1 minute or >30 minutes. In these models, we adjusted for education level at resurvey instead of at baseline.

[5] For this sensitivity analysis, we excluded participants who reported not having any formal education at resurvey, as this hinders their ability to complete the test.

**TABLE S7. Associations with accelerated aging (mixed logistic, n = 7,346)**

| Predictor | Category | Accelerated aging (AnthropoAgeAccel > 0) | | |
|---|---|---|---|---|
| | | **OR** | **95% CI** | **p-value** |
| **Years since baseline** | - | 1.00 | 1.00, 1.01 | 0.209 |
| **Age (years)** | - | **0.98** | **0.98, 0.99** | **9.5E-11** |
| **Sex** | Women | Ref. | - | |
| | Men | 1.01 | 0.89, 1.15 | 0.840 |
| **District of residence** | Coyoacán | Ref. | - | |
| | Iztapalapa | **1.39** | **1.26, 1.53** | **1.4E-10** |
| **Education level** | No formal education | Ref. | - | |
| | Primary | **0.67** | **0.58, 0.78** | **1.6E-07** |
| | Secondary | **0.45** | **0.37, 0.53** | **1.6E-19** |
| | Tertiary | **0.44** | **0.35, 0.54** | **1.1E-13** |
| **Social Development Index category** | Very low | Ref. | - | |
| | Low | **0.75** | **0.67, 0.85** | **2.1E-06** |
| | Medium | **0.78** | **0.66, 0.90** | **0.001** |
| | High | **0.53** | **0.39, 0.72** | **5.5E-05** |
| **Smoking** | Never | Ref. | - | |
| | Former | **0.85** | **0.75, 0.96** | **0.010** |
| | Current | 0.92 | 0.81, 1.06 | 0.239 |
| **Alcohol consumption** | Never | Ref. | - | |
| | Former | 1.07 | 0.91, 1.26 | 0.415 |
| | Current | 0.95 | 0.83, 1.09 | 0.447 |
| **Hours slept per night** | 6-8 h | Ref. | - | |
| | <6 h | 0.86 | 0.74, 1.01 | 0.051 |
| | >8 h | 1.11 | 0.97, 1.26 | 0.135 |
| **Physical activity** | None | Ref. | - | |
| | <3/week | **0.76** | **0.63, 0.91** | **0.003** |
| | +3/week | **0.58** | **0.51, 0.66** | **2.7E-16** |
| **Diabetes category** | Normoglycemia | Ref. | - | |
| | Prediabetes (IEC) | **1.60** | **1.32, 1.93** | **1.1E-06** |
| | Treated diabetes | **1.27** | **1.12, 1.45** | **2.1E-04** |
| | Untreated diabetes | **1.70** | **1.42, 2.04** | **7.9E-09** |
| **Hypertension category** | No hypertension | Ref. | - | |
| | Treated HT | **1.32** | **1.16, 1.50** | **2.2E-05** |
| | Untreated HT | **1.27** | **1.14, 1.43** | **2.6E-05** |
| **Other diseases** | None | Ref. | - | |
| | One or more | 1.04 | 0.93, 1.17 | 0.517 |

For detailed model description and variable definitions, see **Table 3** and **Supplementary methods**.

#### TABLE S8. Associations with baseline AnthropoAgeAccel (cross-sectional, n = 142,984)

| Predictor | Category | AnthropoAgeAccel | | |
| --- | --- | --- | --- | --- |
| | | **β** | **95% CI** | **p-value** |
| **Age (years)** | - | **-0.02** | **-0.03, -0.02** | **4.0E-292** |
| **Sex** | Women | Ref. | - | |
| | Men | **0.23** | **0.20, 0.27** | **9.5E-45** |
| **District of residence** | Coyoacán | Ref. | - | |
| | Iztapalapa | **0.23** | **0.20, 0.26** | **9.0E-52** |
| **Education level** | No formal education | Ref. | - | |
| | Primary | **-0.46** | **-0.50, -0.42** | **2.9E-95** |
| | Secondary | **-0.82** | **-0.87, -0.77** | **1.6E-209** |
| | Tertiary | **-1.00** | **-1.06, -0.94** | **4.1E-242** |
| **Social Development Index category** | Very low | Ref. | - | |
| | Low | **-0.05** | **-0.08, -0.01** | **0.007** |
| | Medium | **-0.06** | **-0.10, -0.01** | **0.011** |
| | High | **-0.19** | **-0.24, -0.14** | **9.6E-13** |
| **Smoking** | Never | Ref. | - | |
| | Former | -0.02 | -0.05, 0.02 | 0.394 |
| | Current | -0.03 | -0.06, 0.01 | 0.113 |
| **Alcohol consumption** | Never | Ref. | - | |
| | Former | **-0.21** | **-0.27, -0.14** | **4.6E-10** |
| | Current | **-0.11** | **-0.14, -0.07** | **2.5E-09** |
| **Hours slept per night** | 6-8 h | Ref. | - | |
| | <6 h | **0.08** | **0.04, 0.13** | **2.9E-04** |
| | >8 h | **0.23** | **0.19, 0.27** | **2.2E-26** |
| **Physical activity** | None | Ref. | - | |
| | <3/week | **-0.55** | **-0.60, -0.50** | **2.8E-98** |
| | +3/week | **-0.66** | **-0.70, -0.62** | **3.8E-235** |
| **Diabetes category** | Normoglycemia | Ref. | - | |
| | Prediabetes (IEC) | **0.86** | **0.80, 0.92** | **9.0E-180** |
| | Treated diabetes | **0.51** | **0.47, 0.56** | **5.0E-113** |
| | Untreated diabetes | **0.86** | **0.81, 0.91** | **1.5E-236** |
| **Hypertension category** | No hypertension | Ref. | - | |
| | Treated HT | **0.59** | **0.55, 0.63** | **1.9E-168** |
| | Untreated HT | **0.45** | **0.42, 0.49** | **3.0E-160** |
| **Other diseases** | None | Ref. | - | |
| | One or more | **0.07** | **0.03, 0.11** | **0.002** |

For detailed model description and variable definitions, see **Table 3** and **Supplementary methods**.

#### TABLE S9. Associations with resurvey AnthropoAgeAccel (prospective, n = 7,297)

| Predictor | Category | Resurvey AnthropoAgeAccel | | |
|---|---|---|---|---|
| | | **β** | **95% CI** | **p-value** |
| **Base AnthropoAgeAccel** | - | **0.50** | **0.48, 0.53** | **0.0E+00** |
| **Years since baseline** | - | **-0.13** | **-0.18, -0.09** | **6.1E-09** |
| **Age (years)** | - | 0.01 | -0.00, 0.01 | 0.071 |
| **Sex** | Women | Ref. | - | |
| | Men | 0.14 | -0.01, 0.29 | 0.075 |
| **District of residence** | Coyoacán | Ref. | - | |
| | Iztapalapa | **-0.21** | **-0.39, -0.03** | **0.025** |
| **Education level** | No formal education | Ref. | - | |
| | Primary | -0.19 | -0.39, 0.02 | 0.072 |
| | Secondary | **-0.45** | **-0.69, -0.22** | **1.9E-04** |
| | Tertiary | **-0.45** | **-0.72, -0.17** | **0.001** |
| **Social Development Index category** | Very low | Ref. | - | |
| | Low | **-0.22** | **-0.37, -0.08** | **0.002** |
| | Medium | **-0.25** | **-0.43, -0.06** | **0.010** |
| | High | **-0.57** | **-0.93, -0.21** | **0.002** |
| **Baseline smoking** | Never | Ref. | - | |
| | Former | -0.13 | -0.30, 0.05 | 0.155 |
| | Current | 0.00 | -0.15, 0.15 | 0.971 |
| **Baseline alcohol consumption** | Never | Ref. | - | |
| | Former | -0.20 | -0.48, 0.08 | 0.169 |
| | Current | -0.03 | -0.19, 0.13 | 0.710 |
| **Hours slept per night** | 6-8 h | Ref. | - | |
| | <6 h | 0.11 | -0.10, 0.32 | 0.295 |
| | >8 h | -0.07 | -0.27, 0.12 | 0.462 |
| **Baseline physical activity** | None | Ref. | - | |
| | <3/week | -0.12 | -0.35, 0.11 | 0.296 |
| | +3/week | **-0.19** | **-0.36, -0.01** | **0.037** |
| **Baseline diabetes category** | Normoglycemia | Ref. | - | |
| | Prediabetes (IEC) | **-0.30** | **-0.55, -0.05** | **0.020** |
| | Treated diabetes | 0.13 | -0.10, 0.37 | 0.268 |
| | Untreated diabetes | **-0.25** | **-0.48, -0.02** | **0.035** |
| **Baseline hypertension category** | No hypertension | Ref. | - | |
| | Treated HT | -0.14 | -0.33, 0.06 | 0.168 |
| | Untreated HT | -0.01 | -0.15, 0.13 | 0.868 |
| **Other diseases (baseline)** | None | Ref. | - | |
| | One or more | -0.04 | -0.21, 0.14 | 0.680 |

For detailed model description and variable definitions, see **Table 3** and **Supplementary methods**.

#### TABLE S10. Resurvey body composition across AnthropoAgeAccel groups (N = 7,346)

Means with standard deviation are shown, p-values were obtained with one-way analysis of means (not assuming equal variance). Medians with IQRs are shown for post-resurvey follow-up time, and n (%) for deaths. BMI: Body Mass Index, WHtR: Waist-to-Height Ratio, WHR: Waist-Hip Ratio, FMI: Fat Mass Index, VFI: Visceral Fat Index, FMR: Fat-to-Muscle Ratio, LMI: Lean Mass Index.

| Measure<br>N = 7,346 | Men | | | | | | Women | | | | | |
|---|---|---|---|---|---|---|---|---|---|---|---|---|
| | **Overall<br>N = 2,135** | **N-to-N<br>N = 915** | **A-to-N<br>N = 369** | **N-to-A<br>N = 322** | **A-to-A<br>N = 529** | **p-value** | **Overall<br>N = 5,211** | **N-to-N<br>N = 2040** | **A-to-N<br>N = 819** | **N-to-A<br>N = 832** | **A-to-A<br>N = 1520** | **p-value** |
| **Height (cm)** | 163<br>(7) | 164<br>(6) | 162<br>(6) | 162<br>(6) | 161<br>(7) | 2.4E-21 | 150<br>(6) | 152<br>(6) | 150<br>(6) | 149<br>(6) | 148<br>(6) | 2.9E-81 |
| **Weight (kg)** | 72<br>(13) | 74<br>(9) | 73<br>(9) | 67<br>(14) | 70<br>(18) | 1.9E-19 | 65<br>(13) | 63<br>(9) | 64<br>(10) | 62<br>(15) | 70<br>(16) | 7.9E-49 |
| **BMI ($kg/m^2$)** | 27.2<br>(4.2) | 27.5<br>(2.6) | 27.9<br>(2.9) | 25.6<br>(4.8) | 27.0<br>(6.3) | 2.5E-12 | 28.9<br>(5.2) | 27.4<br>(3.3) | 28.6<br>(3.5) | 27.8<br>(5.8) | 31.8<br>(6.5) | 3.5E-117 |
| **WHtR (cm/cm)** | 0.61<br>(0.06) | 0.59<br>(0.04) | 0.61<br>(0.05) | 0.61<br>(0.07) | 0.63<br>(0.09) | 2.7E-14 | 0.66<br>(0.08) | 0.61<br>(0.05) | 0.64<br>(0.05) | 0.68<br>(0.07) | 0.73<br>(0.08) | 0.0E+00 |
| **WHR (cm/cm)** | 0.98<br>(0.06) | 0.97<br>(0.05) | 0.97<br>(0.05) | 0.99<br>(0.07) | 0.99<br>(0.07) | 2.3E-15 | 0.93<br>(0.06) | 0.90<br>(0.05) | 0.91<br>(0.05) | 0.96<br>(0.06) | 0.96<br>(0.06) | 3.6E-208 |
| **FMI ($kg/m^2$)** | 7.39<br>(2.86) | 7.46<br>(1.95) | 7.86<br>(2.22) | 6.58<br>(3.18) | 7.42<br>(4.04) | 1.0E-07 | 11.0<br>(4.0) | 10.0<br>(2.6) | 10.8<br>(2.8) | 10.1<br>(4.4) | 12.8<br>(4.9) | 1.1E-84 |
| **Fat mass (kg)** | 20<br>(8) | 20<br>(6) | 21<br>(6) | 17<br>(9) | 19<br>(11) | 1.3E-08 | 25<br>(9) | 23<br>(7) | 24<br>(7) | 23<br>(11) | 28<br>(12) | 9.5E-54 |
| **Fat %** | 26<br>(7) | 27<br>(5) | 28<br>(6) | 25<br>(8) | 26<br>(9) | 8.0E-09 | 37<br>(8) | 36<br>(6) | 37<br>(6) | 34<br>(10) | 39<br>(9) | 1.6E-30 |
| **VFI** | 15<br>(4) | 15<br>(3) | 15<br>(4) | 14<br>(4) | 15<br>(5) | 3.0E-04 | 10<br>(3) | 9<br>(2) | 10<br>(2) | 10<br>(3) | 11<br>(4) | 4.1E-78 |
| **FMR (kg/kg)** | 0.39<br>(0.14) | 0.39<br>(0.11) | 0.42<br>(0.12) | 0.36<br>(0.16) | 0.39<br>(0.18) | 4.3E-06 | 0.64<br>(0.20) | 0.61<br>(0.15) | 0.64<br>(0.16) | 0.59<br>(0.23) | 0.70<br>(0.24) | 2.6E-45 |
| **LMI ($kg/m^2$)** | 19.78<br>(2.12) | 20.08<br>(1.60) | 20.02<br>(1.77) | 19.00<br>(2.33) | 19.56<br>(2.77) | 2.1E-14 | 17.97<br>(1.96) | 17.37<br>(1.39) | 17.86<br>(1.49) | 17.72<br>(1.97) | 18.99<br>(2.38) | 2.3E-109 |
| **Muscle mass (kg)** | 50<br>(7) | 51<br>(6) | 50<br>(6) | 47<br>(7) | 48<br>(8) | 6.9E-28 | 38.3<br>(4.7) | 38.0<br>(3.7) | 38.1<br>(3.8) | 37.3<br>(5.0) | 39.5<br>(5.7) | 1.6E-23 |
| **Bone mass (kg)** | 2.65<br>(0.33) | 2.73<br>(0.27) | 2.67<br>(0.29) | 2.52<br>(0.33) | 2.56<br>(0.40) | 1.1E-28 | 2.06<br>(0.24) | 2.04<br>(0.19) | 2.05<br>(0.20) | 2.01<br>(0.26) | 2.12<br>(0.30) | 2.3E-21 |
| **Water %** | 52.1<br>(4.5) | 51.5<br>(3.4) | 51.4<br>(3.7) | 53.3<br>(5.4) | 53.1<br>(5.6) | 1.4E-12 | 43.3<br>(4.8) | 43.8<br>(3.9) | 43.1<br>(3.7) | 44.4<br>(5.9) | 42.1<br>(5.4) | 8.8E-29 |
| ***Follow-up (years)*** | ***5.1<br>(4.2, 6.2)*** | ***4.9<br>(4.2, 6)*** | ***5.1<br>(4.2, 6.1)*** | ***5.3<br>(4.4, 6.7)*** | ***5.2<br>(4.1, 6.3)*** | - | ***5.2<br>(4.3, 6.4)*** | ***5.2<br>(4.3, 6.5)*** | ***4.9<br>(4.1, 6)*** | ***5.3<br>(4.3, 6.4)*** | ***5.4<br>(4.3, 6.5)*** | - |
| ***Deaths*** | ***365<br>(17%)*** | ***144<br>(16%)*** | ***58<br>(16%)*** | ***59<br>(18%)*** | ***104<br>(20%)*** | - | ***468<br>(9.0%)*** | ***112<br>(5.5%)*** | ***80<br>(9.8%)*** | ***88<br>(11%)*** | ***188<br>(12%)*** | - |

### SUPPLEMENTARY FIGURES

#### FIGURE S1. Flowchart of MCPS baseline cohort.

**Men p0.1-p99.9**: Height 134.1-189 cm, Weight 42-135 kg, Waist 62-154 cm, BMI 16.5-52.1 $kg/m^2$, WHtR 0.4-0.9, WHR 0.6-1.5.

**Women p0.1-p99.9**: Height 128-176 cm, Weight 35-125 kg, Waist 59-147 cm, BMI 16.5-55.3 $kg/m^2$, WHtR 0.4-1, WHR 0.6-1.3.

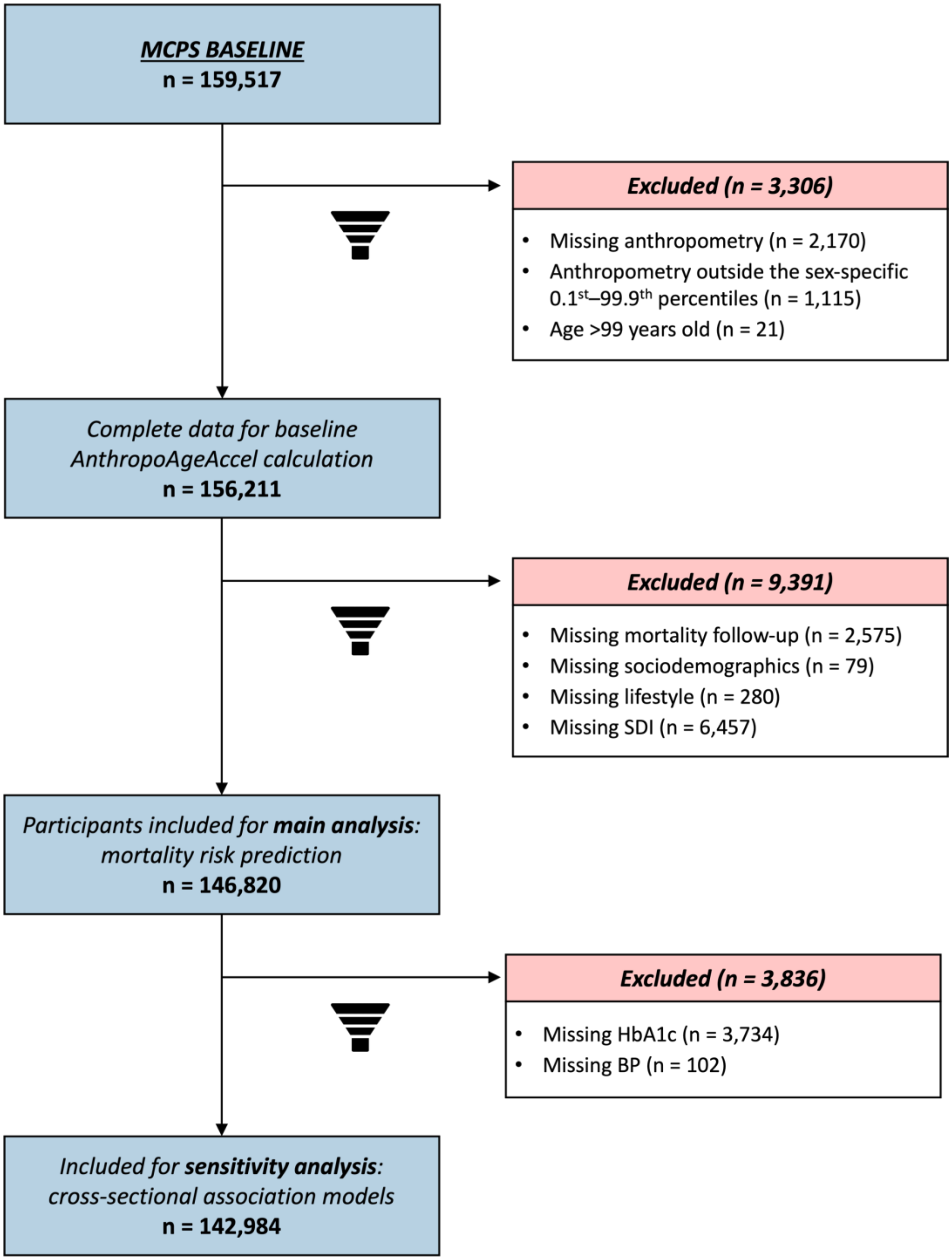

#### FIGURE S2. Flowchart of MCPS resurvey cohort.

Resurvey analyses were restricted to participants with AnthropoAgeAccel at both baseline and resurvey, with at least one non-missing measurement for each predictor across interviews, i.e., participants with missing values at both baseline and resurvey for any variable were excluded (e.g., missing data in both baseline and resurvey income were removed, but income available only at baseline or only at resurvey was allowed).

**Men p0.1-p99.9**: Height 135-184 cm, Weight 36.9-122.6 kg, Waist 64-141 cm, BMI 14.6-45.2 $kg/m^2$, WHtR 0.4-0.9, WHR 0.7-1.4.

**Women p0.1-p99.9**: Height 124-171 cm, Weight 30-118.8 kg, Waist 58-145 cm, BMI 13-53.8 $kg/m^2$, WHtR 0.4-1, WHR 0.6-1.3.

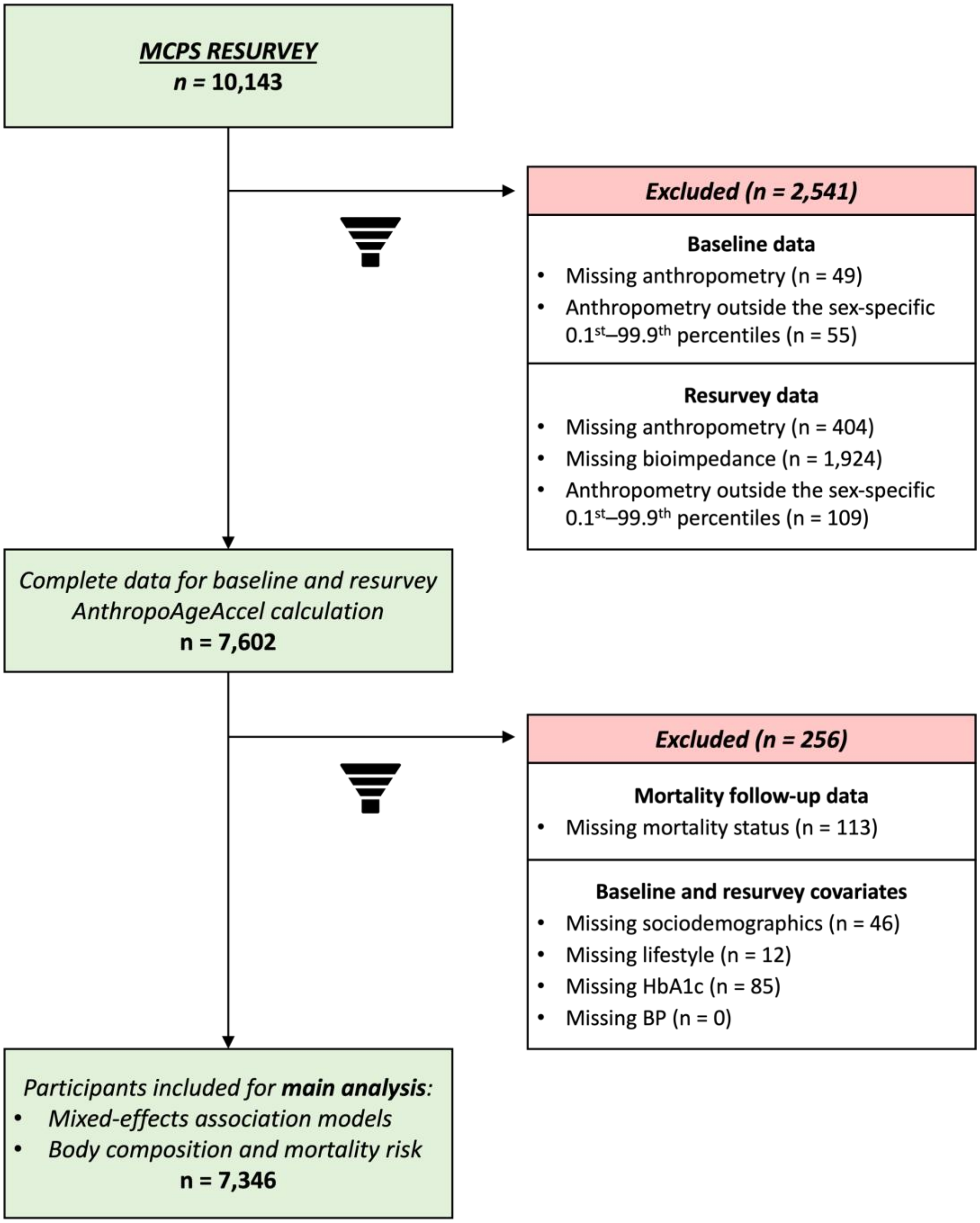

#### FIGURE S3. Risk estimates for cardiovascular causes of death

Hazard ratios (HR) with 95% CIs for **cardiovascular causes of death** per 1-SD increases in AnthropoAgeAccel. Cox models were adjusted for age, socioeconomic status, lifestyle and comorbidities. Number of events and risk estimates are shown for the overall, male and female population.

| Cause of death | Sex | No. deaths | HR (95% CI) |
|---|---|---|---|
| **Ischemic heart disease** | Men | 2604 | 1.07 (1.04–1.11) |
| | Women | 3172 | 1.13 (1.09–1.17) |
| | **Overall** | **5776** | **1.10 (1.07–1.12)** |
| **Other cardiac** | Men | 429 | 1.19 (1.10–1.29) |
| | Women | 847 | 1.28 (1.20–1.36) |
| | **Overall** | **1276** | **1.24 (1.18–1.31)** |
| **ANY CARDIAC** | Men | 3033 | 1.09 (1.06–1.12) |
| | Women | 4019 | 1.16 (1.12–1.20) |
| | **Overall** | **7052** | **1.12 (1.10–1.15)** |
| **Cerebrovascular** | Men | 739 | 1.04 (0.98–1.12) |
| | Women | 1249 | 1.12 (1.06–1.19) |
| | **Overall** | **1988** | **1.09 (1.05–1.14)** |
| **Peripheral artery disease** | Men | 118 | 1.01 (0.86–1.20) |
| | Women | 85 | 1.05 (0.84–1.30) |
| | **Overall** | **203** | **1.03 (0.90–1.17)** |
| **Thromboembolism and other** | Men | 141 | 1.13 (0.98–1.31) |
| | Women | 264 | 1.37 (1.22–1.53) |
| | **Overall** | **405** | **1.27 (1.17–1.39)** |
| **ALL CARDIOVASCULAR** | Men | 4031 | 1.08 (1.05–1.11) |
| | Women | 5617 | 1.16 (1.13–1.19) |
| | **Overall** | **9648** | **1.12 (1.10–1.14)** |

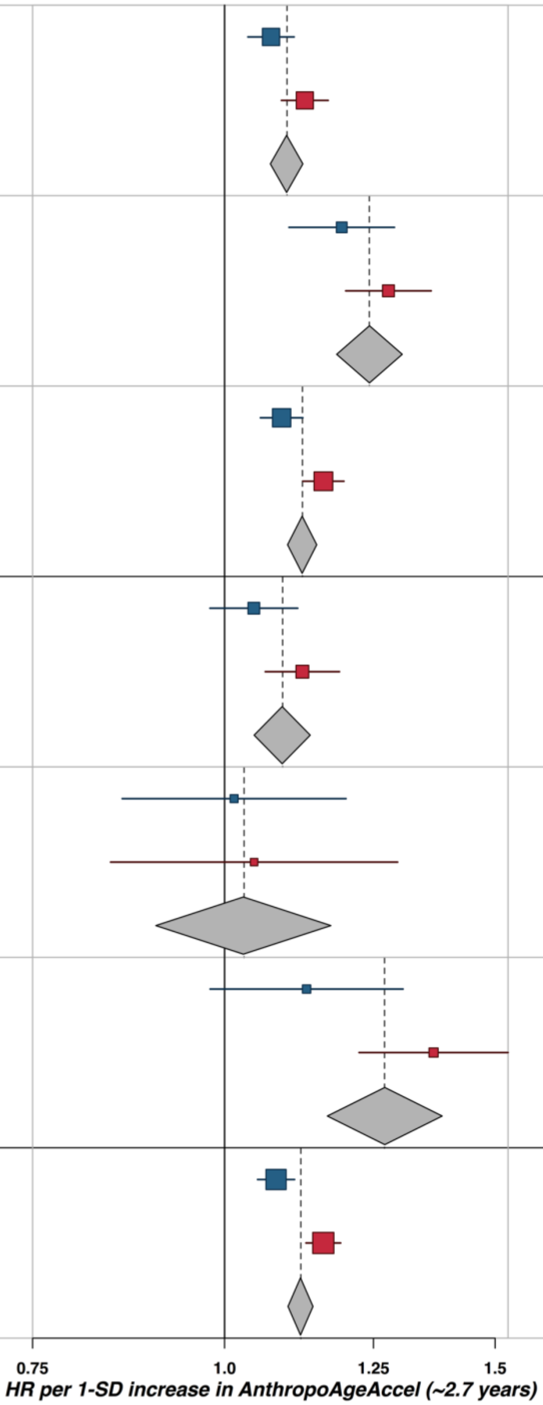

#### FIGURE S4. Risk estimates for hepatobiliary and respiratory causes of death

HRs (95% CIs) for **hepatobiliary and pulmonary causes of death** per 1-SD increases in AnthropoAgeAccel. Cox models were adjusted for age, socioeconomic status, lifestyle and comorbidities. Number of events and risk estimates are shown for the overall, male and female population.

| Cause of death | Sex | No. deaths | HR (95% CI) |
| --- | --- | --- | --- |
| **Liver disease** | Men | 737 | 1.24 (1.17–1.31) |
| | Women | 650 | 1.22 (1.13–1.31) |
| | **Overall** | **1387** | **1.23 (1.17–1.28)** |
| **Gallstone, biliary or pancreatic** | Men | 113 | 1.00 (0.84–1.19) |
| | Women | 178 | 1.28 (1.12–1.47) |
| | **Overall** | **291** | **1.16 (1.04–1.29)** |
| **ANY HEPATOBILIARY** | Men | 850 | 1.21 (1.14–1.28) |
| | Women | 828 | 1.23 (1.16–1.32) |
| | **Overall** | **1678** | **1.21 (1.16–1.27)** |
| **COPD** | Men | 592 | 1.25 (1.17–1.33) |
| | Women | 666 | 1.43 (1.33–1.54) |
| | **Overall** | **1258** | **1.33 (1.27–1.39)** |
| **Pneumonia** | Men | 1480 | 1.10 (1.05–1.15) |
| | Women | 1778 | 1.25 (1.19–1.30) |
| | **Overall** | **3258** | **1.17 (1.13–1.20)** |
| **Other respiratory** | Men | 218 | 1.23 (1.10–1.37) |
| | Women | 273 | 1.17 (1.04–1.32) |
| | **Overall** | **491** | **1.20 (1.11–1.30)** |
| **ANY RESPIRATORY** | Men | 2290 | 1.16 (1.12–1.20) |
| | Women | 2717 | 1.28 (1.24–1.33) |
| | **Overall** | **5007** | **1.22 (1.19–1.25)** |

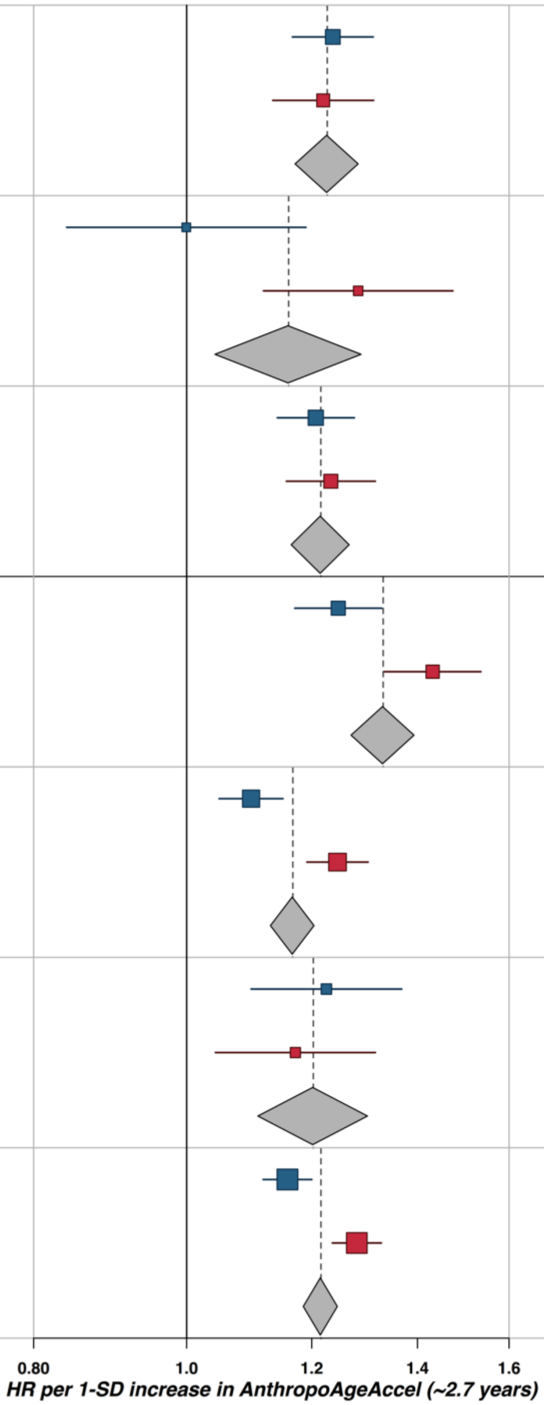

#### FIGURE S5. Risk estimates for neoplastic causes of death

HRs (95% CIs) for **neoplastic causes of death** per 1-SD increases in AnthropoAgeAccel. Cox models were adjusted for age, socioeconomic status, lifestyle and comorbidities. Breast, uterine, cervical and other gynecological cancers were assessed in 98,597 women, while prostate cancer was assessed in 48,223 men.

| Cause of death | No. deaths | HR (95% CI) |
| --- | --- | --- |
| **Upper aerodigestive** | 83 | 1.16 (0.96–1.41) |
| **Lung** | 290 | 1.01 (0.90–1.13) |
| **Oesophageal/stomach** | 384 | 1.00 (0.90–1.10) |
| **Pancreatic** | 222 | 1.19 (1.05–1.34) |
| **Hepatobiliary** | 456 | 1.14 (1.04–1.24) |
| **Other gastrointestinal** | 291 | 1.05 (0.94–1.18) |
| **Breast** | 328/98,597 | 1.01 (0.97–1.06) |
| **Uterine** | 52/98,597 | 1.00 (0.90–1.11) |
| **Cervical** | 176/98,597 | 1.01 (0.95–1.07) |
| **Other gynaecological (not uterus/cervix)** | 163/98,597 | 1.00 (0.94–1.07) |
| **Prostate** | 275/48,223 | 1.00 (0.96–1.04) |
| **Urinary tract** | 197 | 0.99 (0.86–1.13) |
| **Haematological** | 336 | 0.96 (0.86–1.08) |
| **Ill-defined** | 199 | 1.14 (1.00–1.30) |
| **Other defined** | 377 | 1.05 (0.95–1.16) |
| **ANY NEOPLASTIC** | **3830** | **1.05 (1.02–1.08)** |

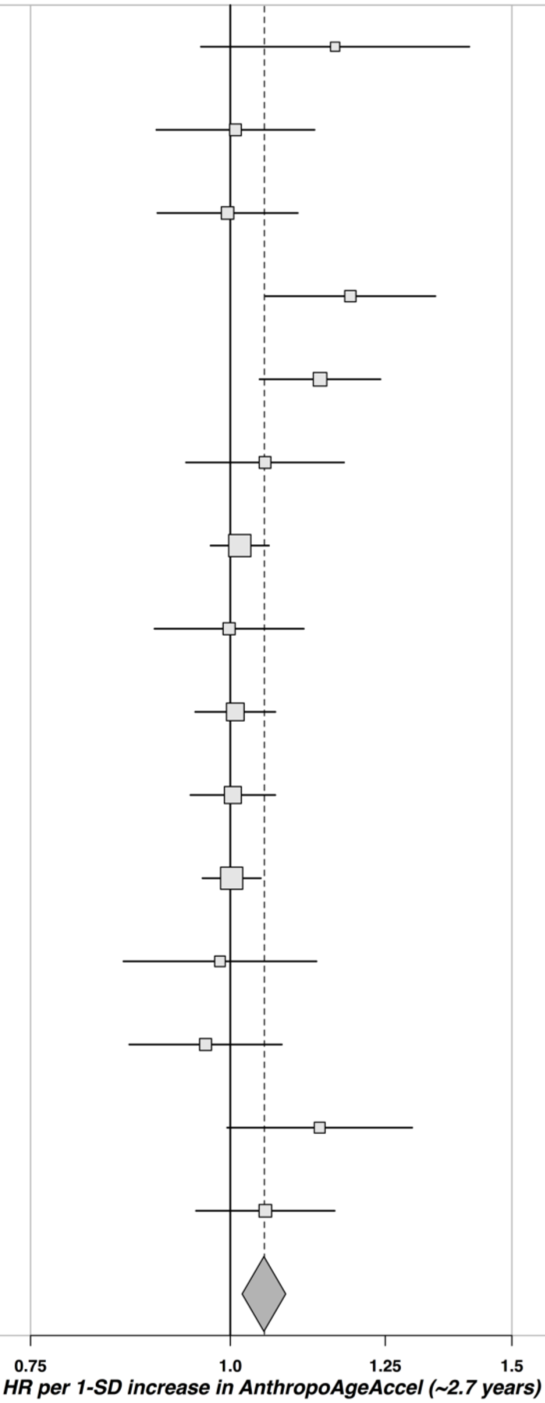

#### FIGURE S6. Mortality risk estimates stratified by baseline age

HRs (95% CIs) for **cause-specific mortality risk** per 1-SD increases in AnthropoAgeAccel. Cox models were adjusted for age, socioeconomic status, lifestyle and comorbidities. Number of events and risk estimates are shown for the overall population and for participants aged 35-59, 60-74 and 75-99 years old at baseline.

| Cause of death | Baseline age | No. deaths | HR (95% CI) |
| --- | --- | --- | --- |
| **All-cause** | 35-59 y | 11530 | 1.20 (1.19–1.22) |
| | 60-74 y | 5963 | 1.12 (1.10–1.14) |
| | 75-99 y | 11605 | 1.07 (1.04–1.09) |
| | **Overall** | **29098** | **1.14 (1.13–1.15)** |
| **Cardiovascular** | 35-59 y | 2851 | 1.22 (1.18–1.26) |
| | 60-74 y | 2601 | 1.11 (1.07–1.14) |
| | 75-99 y | 4196 | 1.05 (1.02–1.10) |
| | **Overall** | **9648** | **1.12 (1.10–1.14)** |
| **Renal** | 35-59 y | 1753 | 1.18 (1.14–1.23) |
| | 60-74 y | 479 | 1.13 (1.07–1.18) |
| | 75-99 y | 1458 | 1.06 (0.97–1.16) |
| | **Overall** | **3690** | **1.15 (1.12–1.18)** |
| **Acute diabetic crisis** | 35-59 y | 496 | 1.25 (1.16–1.34) |
| | 60-74 y | 170 | 1.11 (1.02–1.21) |
| | 75-99 y | 469 | 1.07 (0.92–1.24) |
| | **Overall** | **1135** | **1.16 (1.10–1.23)** |
| **Hepatobiliary** | 35-59 y | 920 | 1.29 (1.22–1.36) |
| | 60-74 y | 146 | 1.13 (1.05–1.22) |
| | 75-99 y | 612 | 1.11 (0.95–1.30) |
| | **Overall** | **1678** | **1.21 (1.16–1.27)** |
| **Respiratory** | 35-59 y | 2120 | 1.28 (1.23–1.32) |
| | 60-74 y | 1092 | 1.22 (1.17–1.27) |
| | 75-99 y | 1795 | 1.09 (1.03–1.15) |
| | **Overall** | **5007** | **1.22 (1.19–1.25)** |
| **Infective** | 35-59 y | 680 | 1.24 (1.16–1.32) |
| | 60-74 y | 409 | 1.14 (1.07–1.22) |
| | 75-99 y | 743 | 1.06 (0.97–1.17) |
| | **Overall** | **1832** | **1.17 (1.12–1.22)** |
| **Neoplastic** | 35-59 y | 1838 | 1.07 (1.03–1.12) |
| | 60-74 y | 548 | 1.02 (0.97–1.08) |
| | 75-99 y | 1444 | 1.08 (0.99–1.17) |
| | **Overall** | **3830** | **1.05 (1.02–1.08)** |
| **Ill-defined or other** | 35-59 y | 584 | 1.22 (1.13–1.31) |
| | 60-74 y | 411 | 1.13 (1.05–1.21) |
| | 75-99 y | 663 | 1.05 (0.96–1.16) |
| | **Overall** | **1658** | **1.14 (1.09–1.20)** |
| **External** | 35-59 y | 288 | 1.04 (0.92–1.16) |
| | 60-74 y | 107 | 1.05 (0.92–1.19) |
| | 75-99 y | 225 | 1.08 (0.90–1.29) |
| | **Overall** | **620** | **1.05 (0.97–1.13)** |

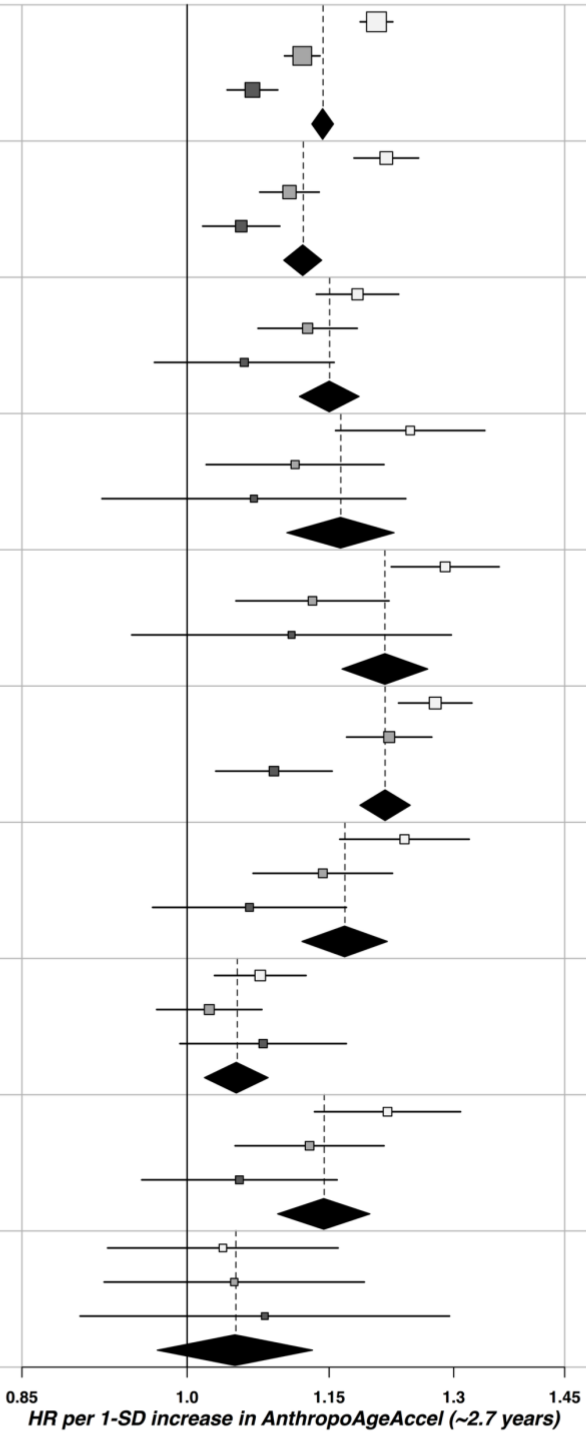

#### FIGURE S7. Non-linear associations with mortality risk

Associations between AnthropoAgeAccel and cause-specific mortality using restricted cubic splines Cox models with 4 knots at the 5th, 35th, 65th, 95th percentiles of AnthropoAgeAccel (with respect to zero) using the *plotRCS* R package. Models were adjusted for age, sex, socioeconomic status, lifestyle and comorbidities. Horizontal and vertical dotted lines indicate HR = 1 and AnthropoAgeAccel = 0, respectively.

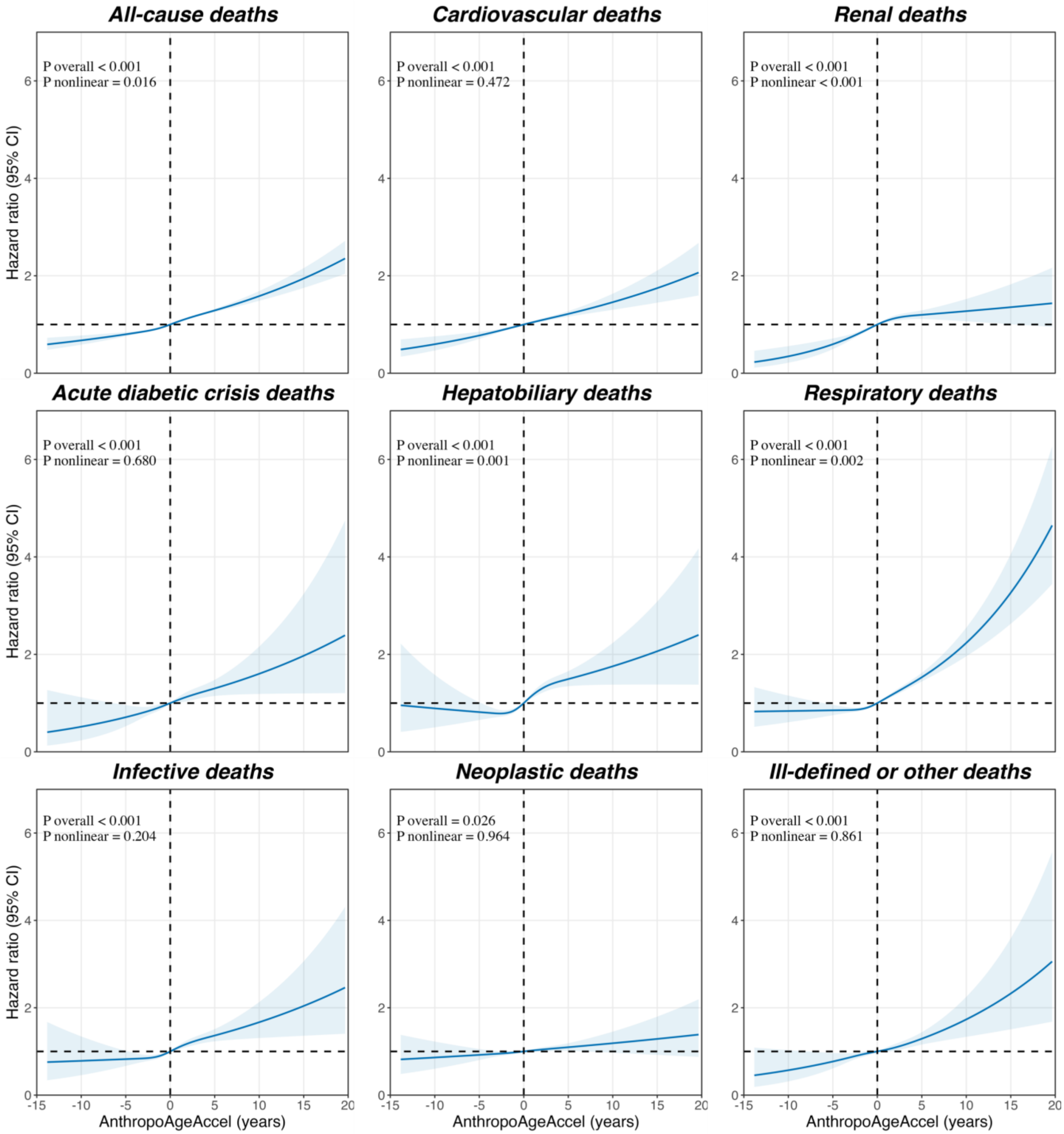

#### FIGURE S8. Predictive performance by subgroups

Uno’s C-statistics (95% CI) to predict mortality risk in nested Cox models: CA vs. CA + AnthropoAgeAccel. Models were adjusted for socioeconomic status (SES). Comparisons are stratified by CA quartiles, sex, education, district, social development index (SDI), comorbidities, BMI ($kg/m^2$) and WHtR quartiles. Apparent C-statistics not corrected for optimism were used. Numbers above the bars represent the absolute increase in C-statistic after adding AnthropoAgeAccel (delta C-statistic).

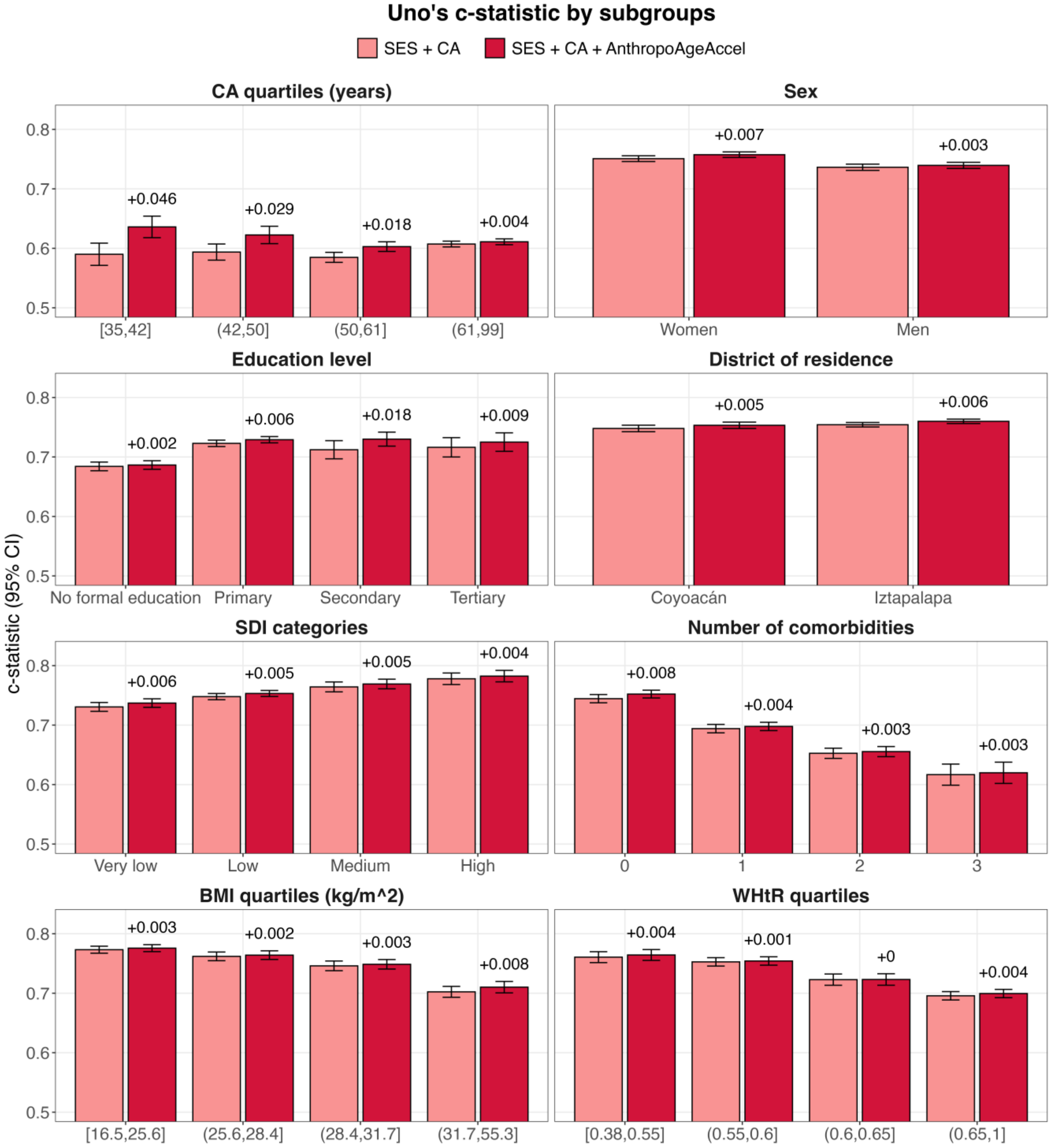

#### FIGURE S9. Time-dependent discrimination of AnthropoAgeAccel

Time-dependent area under curve (tAUC) with 95% CIs for all-cause mortality prediction over a 24-year follow-up period using the *riskRegression* R package. Results are derived from unadjusted, sex-stratified, nested Cox models: 1) CA alone, 2) CA + BMI + WHtR + WHR, and 3) CA + BMI + WHtR + WHR + AAA.

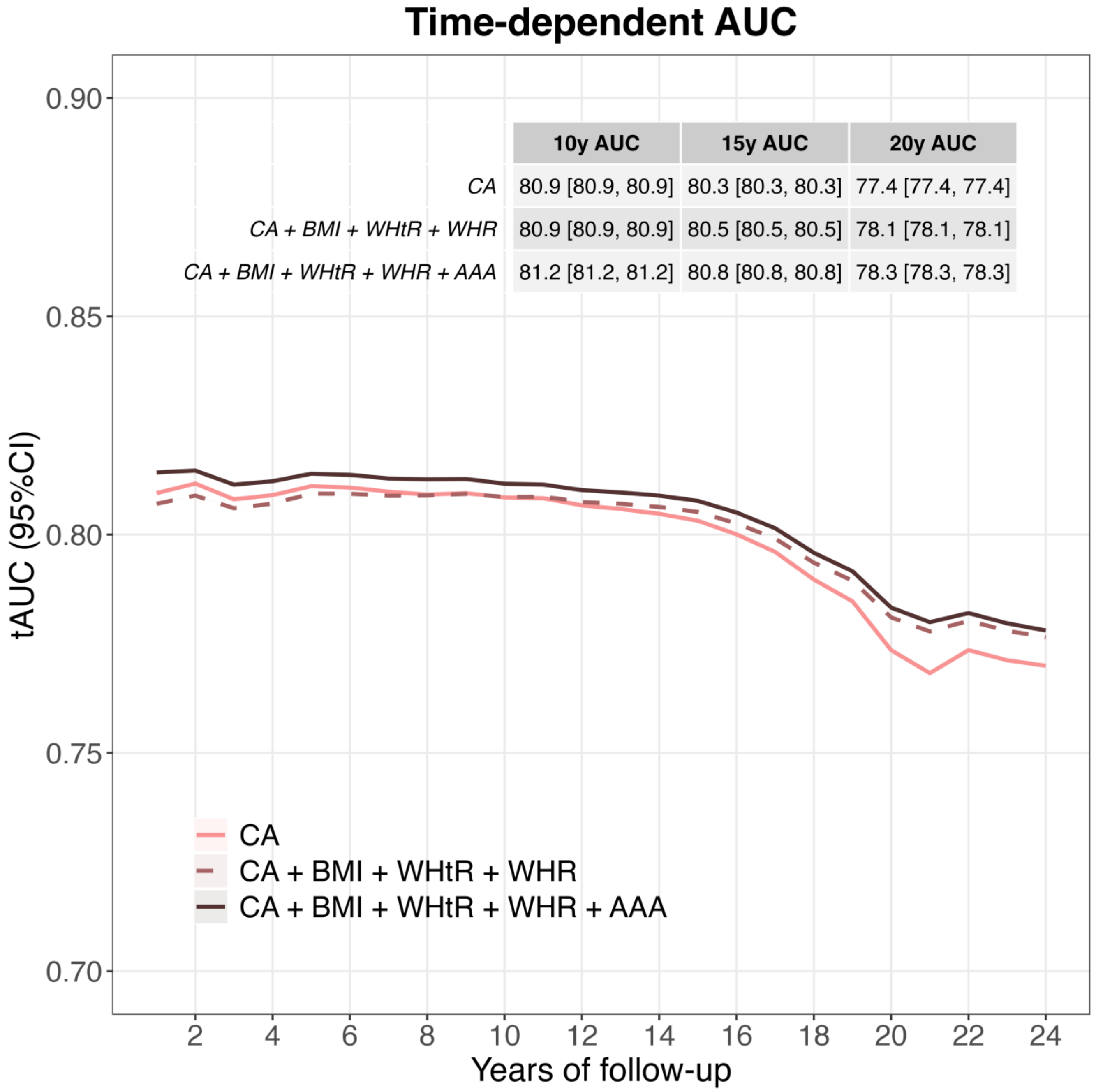



| | 10y AUC | 15y AUC | 20y AUC |
|---|---|---|---|
| *CA* | 80.9 [80.9, 80.9] | 80.3 [80.3, 80.3] | 77.4 [77.4, 77.4] |
| *CA + BMI + WHtR + WHR* | 80.9 [80.9, 80.9] | 80.5 [80.5, 80.5] | 78.1 [78.1, 78.1] |
| *CA + BMI + WHtR + WHR + AAA* | 81.2 [81.2, 81.2] | 80.8 [80.8, 80.8] | 78.3 [78.3, 78.3] |

#### FIGURE S10. MMSE by AnthropoAge and AnthropoAgeAccel quintiles

District-standardized mean Mini-Mental State Examination (MMSE) scores (**A**) and prevalence estimates of cognitive impairment (**B**) by sex and quintiles of age, AnthropoAge and AnthropoAgeAccel at resurvey. Estimates obtained from 5,965 participants (4,137 women, 1,828 men) aged 50-99 years at resurvey who reported having some level of education, a test duration between 1-30 minutes, and a MMSE score >0. Cognitive impairment was defined as a score ≤24 points. Coyoacán and Iztapalapa estimates where averaged to obtain uniformly district-standardized estimates for each age group.

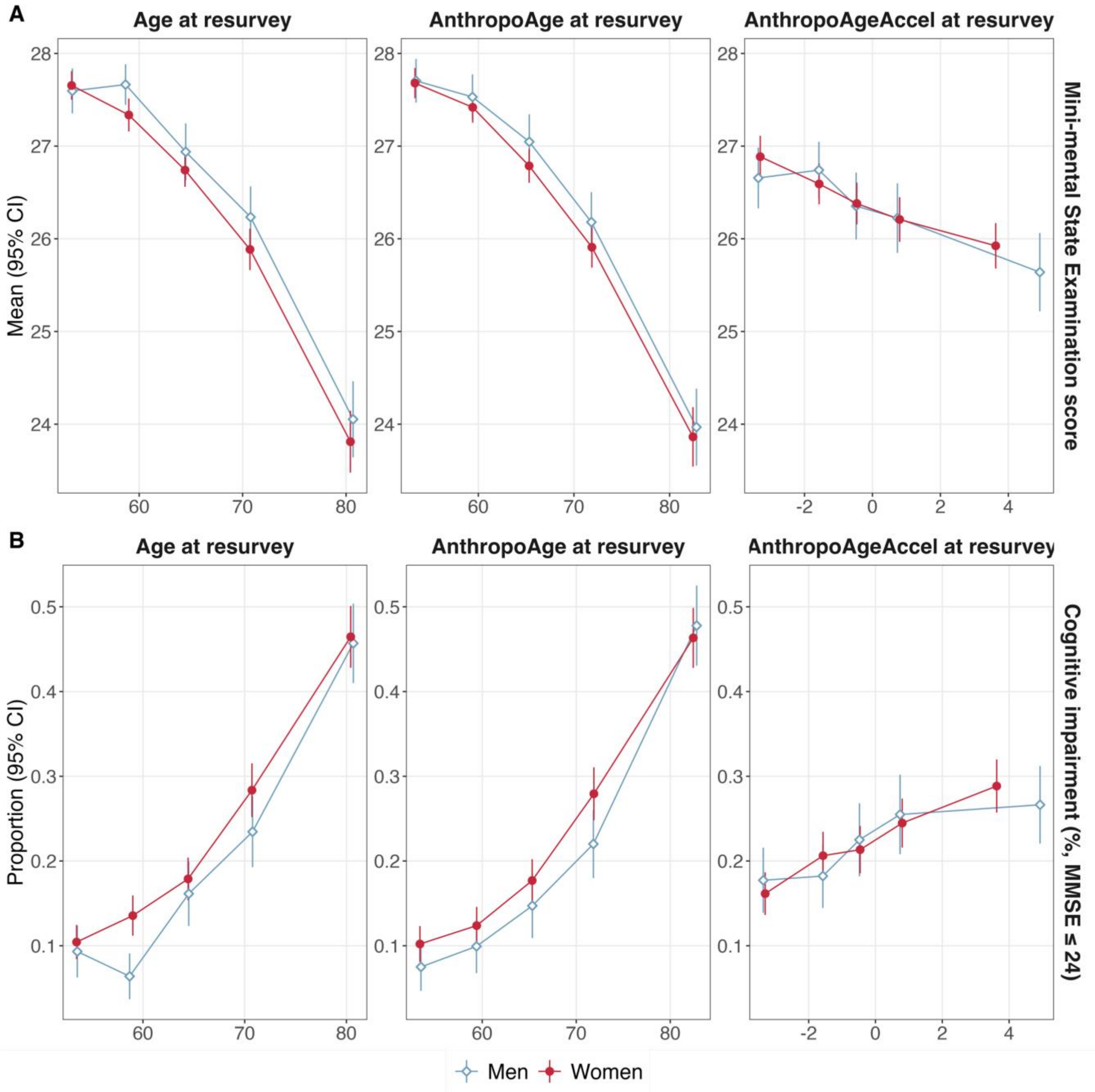

#### FIGURE S11. MMSE by accelerated aging and adiposity markers

District- and sex-standardized mean MMSE score by quintiles of age at resurvey. Estimates are stratified by resurvey BMI <30 or ≥30 $kg/m^2$ (**A**), by resurvey fat-mass above sex-specific median (≥18.8 men, ≥24.1 women) (**B**), by resurvey WHtR above sex-specific median (≥0.6 men, ≥0.65 women) (**C**), and by non-accelerated or accelerated aging (AnthropoAgeAccel >0) at resurvey (**D**). Standardized means were obtained by averaging estimates for men, women, Iztapalapa and Coyoacán residents in each age group.

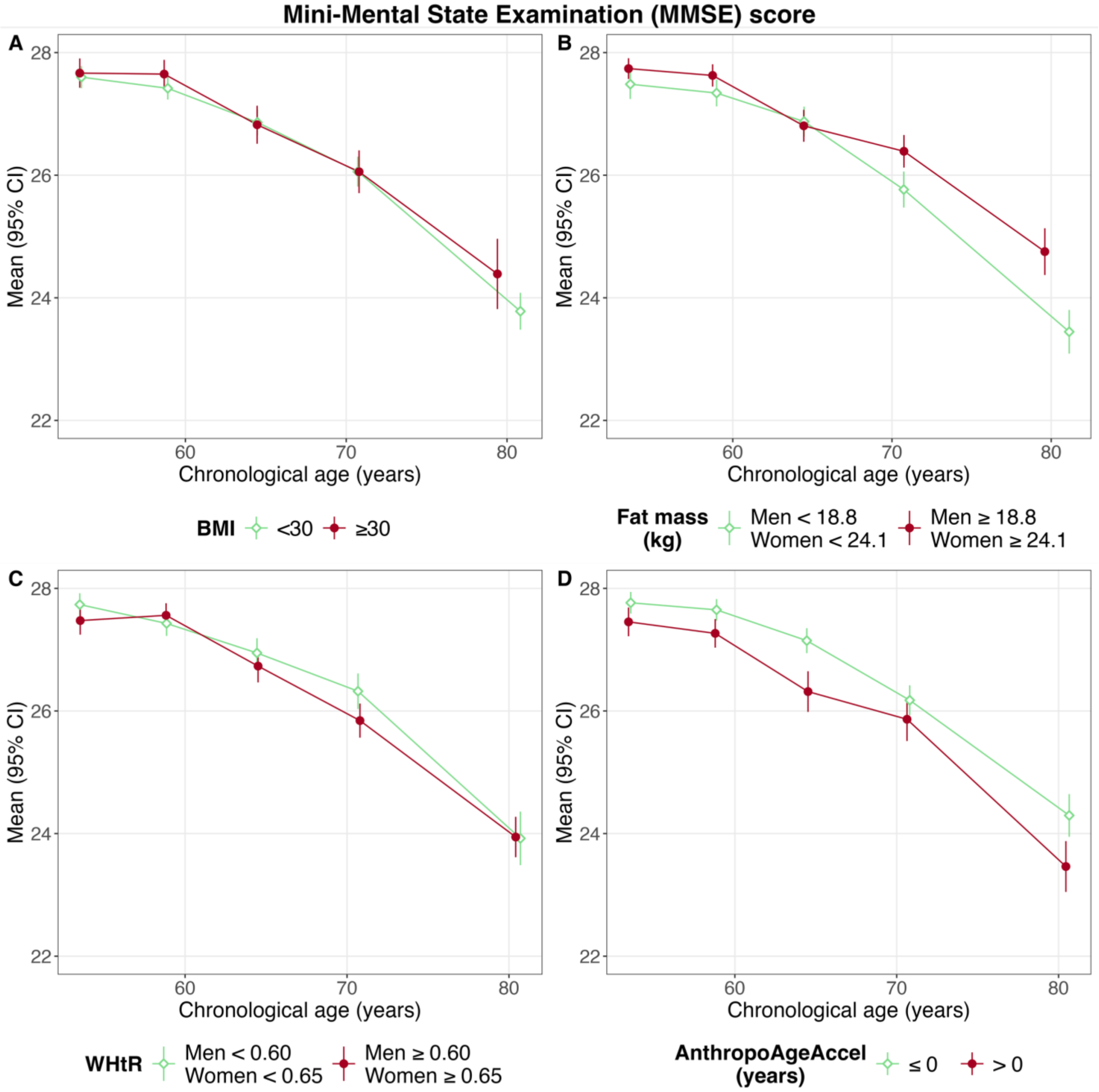

#### FIGURE S12. Factors associated with AnthropoAgeAccel at baseline

Mean AnthropoAgeAccel values (with 95% confidence interval) at baseline, by different levels of selected baseline sociodemographic, lifestyle and disease-related factors. Estimates obtained from 142,984 participants with complete data at baseline.

AnthropoAgeAccel across men and women is zero because it is calculated as the residuals of sex-stratified models (**Supplementary Methods**). Median (IQR): for men -0.37 (-1.68, 1.20), for women -0.27 (-1.70, 1.37).

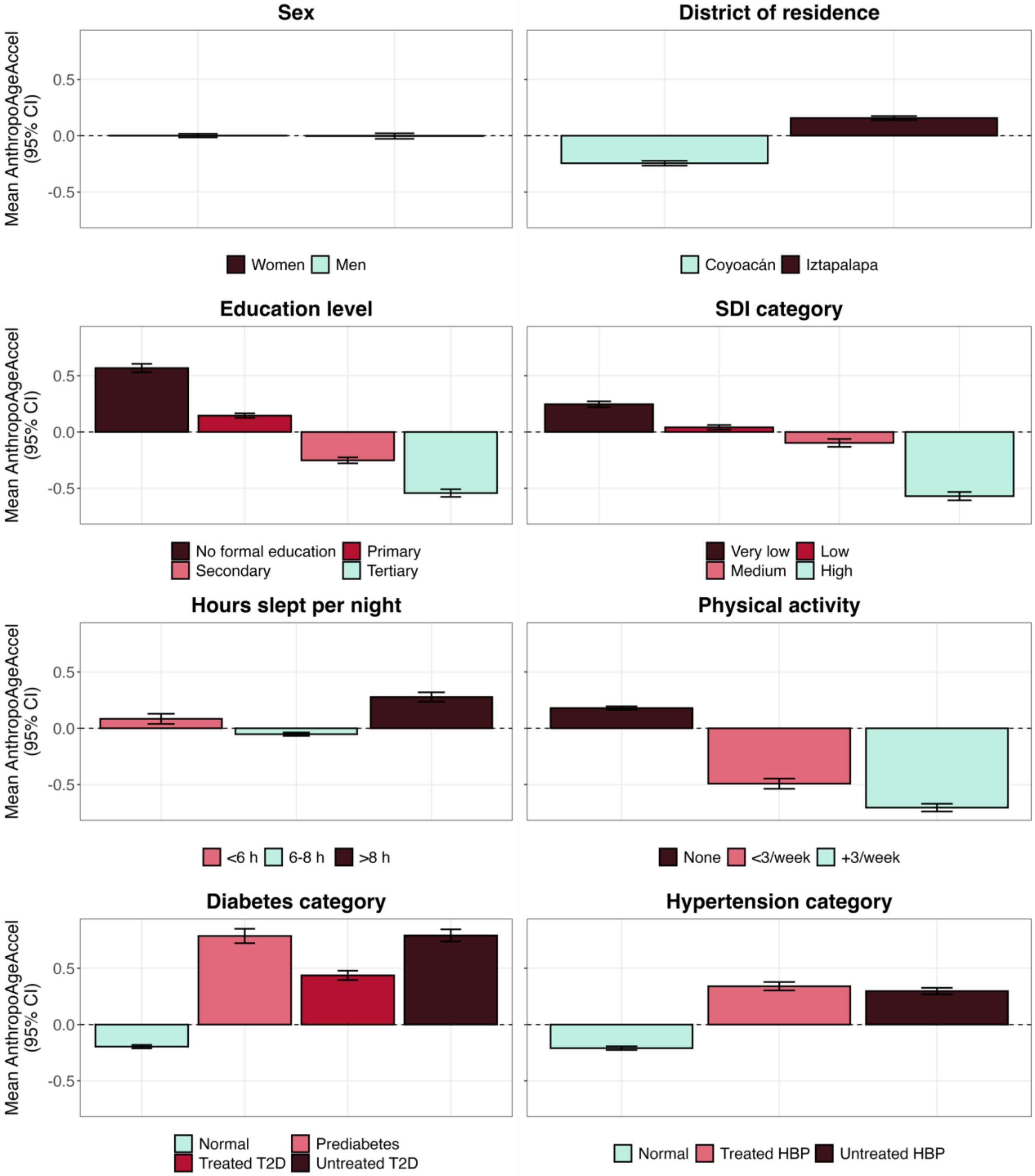

#### FIGURE S13. AnthropoAgeAccel association with income and health care provider

Mean AnthropoAgeAccel (95% CI) by monthly individual income (**A**: cross-sectional, **B**: prospective) and health care provider (**C**: cross-sectional, **D**: prospective). For details regarding data availability, variable definitions and inflation-adjustment see **Supplementary Methods**.

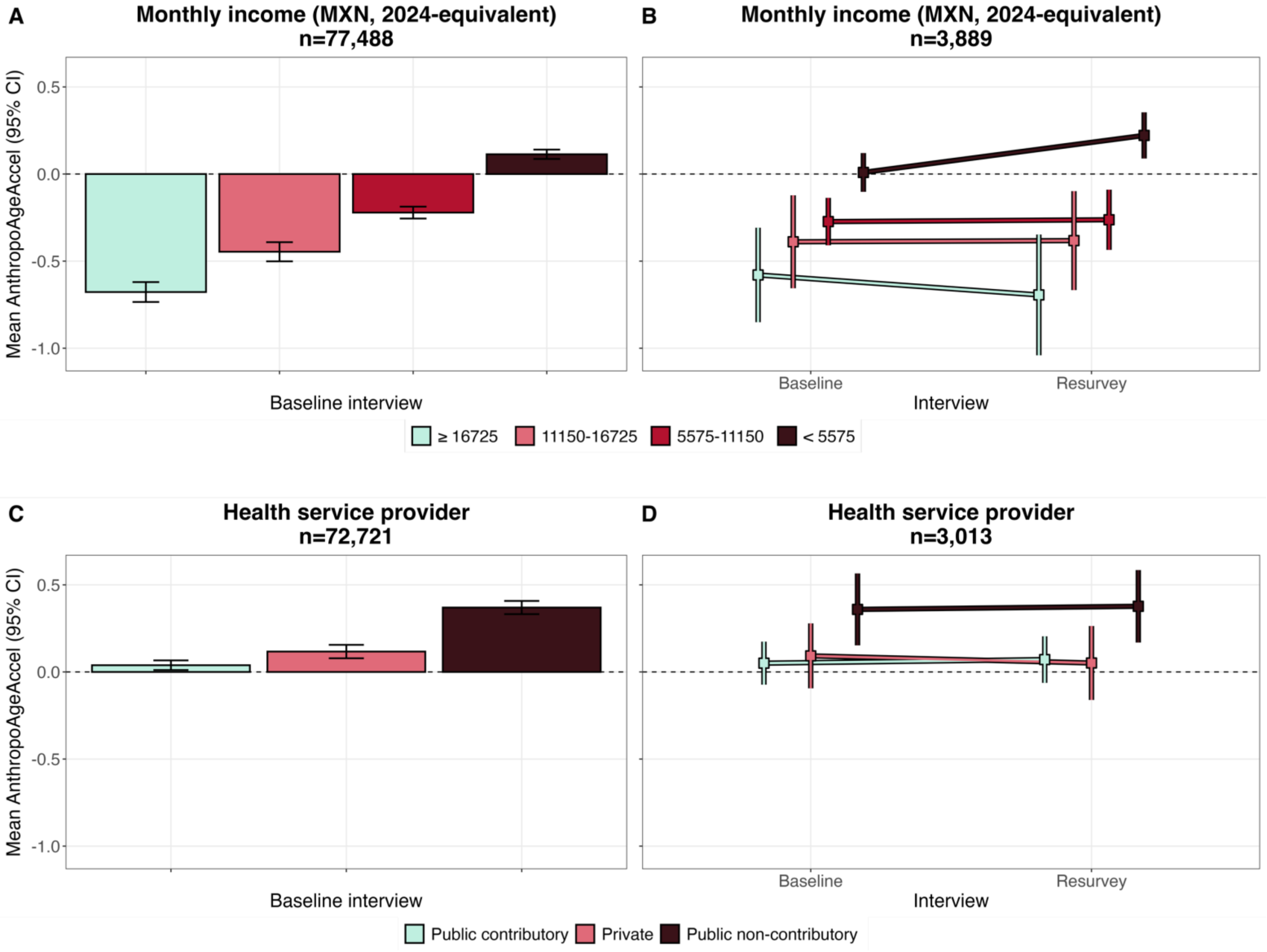

#### FIGURE S14. Correlation between baseline and resurvey AnthropoAgeAccel

Scatter plots showing baseline (x-axis) against resurvey (y-axis) AnthropoAgeAccel, stratified by sex. These plots showcase how baseline levels of AnthropoAgeAccel correlate with AnthropoAgeAccel after 15 years. Pearson’s correlation tests with 95% confidence intervals are shown. Dotted lines represent AnthropoAgeAccel = 0. *N-to-N: Non-Accelerated at both interviews; A-to-N: Accelerated only at baseline; N-to-A: Accelerated only at resurvey; A-to-A: Accelerated at both interviews (persistently accelerated).*

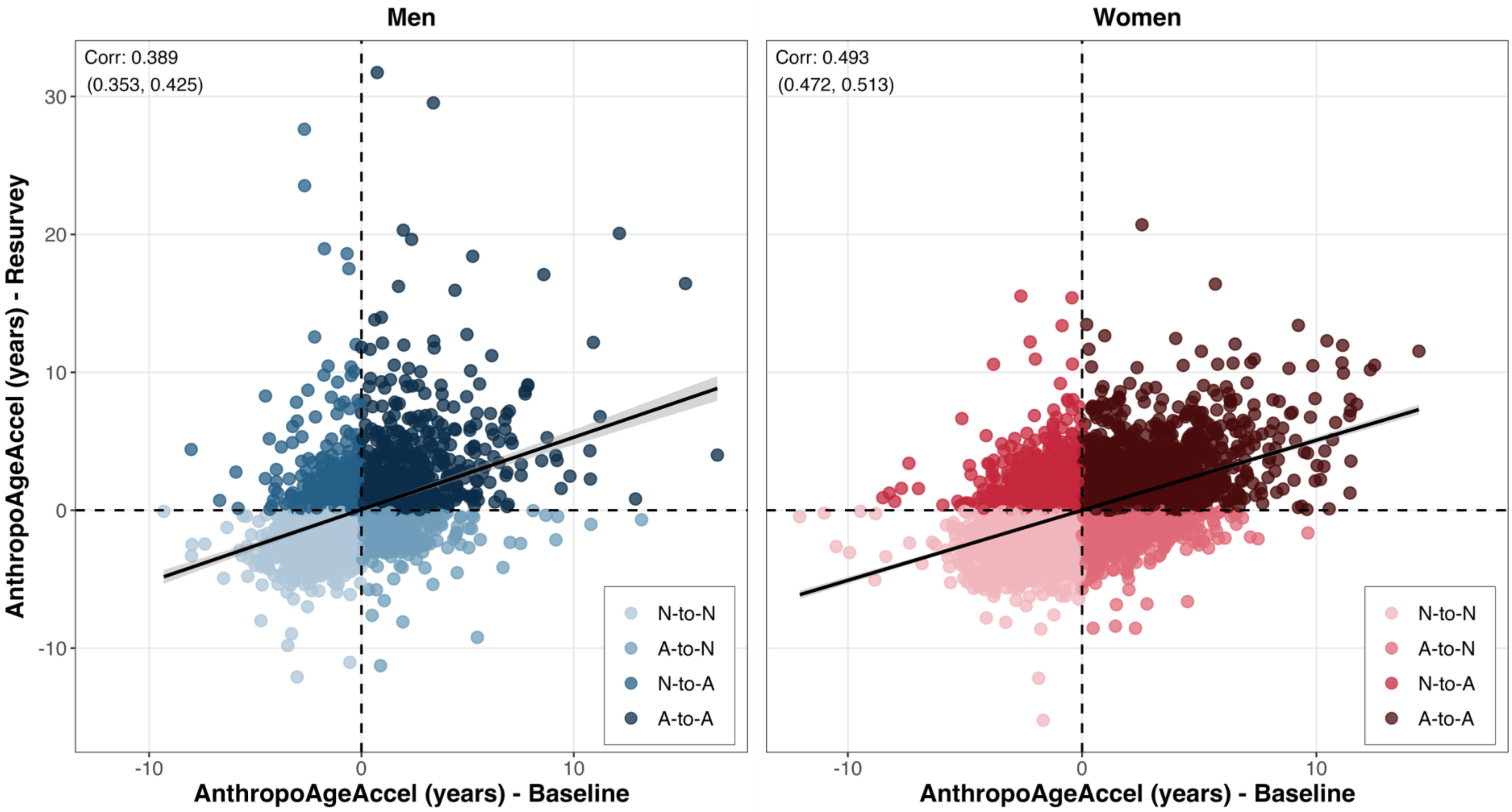

#### FIGURE S15. Baseline AnthropoAgeAccel vs Resurvey body composition

Scatter plots showing baseline AnthropoAgeAccel (x-axis) against resurvey anthropometric and bioimpedance measurements (y-axis), stratified by sex. These plots showcase how baseline levels of AnthropoAgeAccel correlate with body composition after 15 years. Pearson’s correlation tests with 95% confidence intervals are shown. Vertical dotted lines represent AnthropoAgeAccel = 0, while horizontal dotted lines represent the sex-specific mean of each body composition variable. *BMI: Body Mass Index; WHtR: Waist-to-Height Ratio; WHR: Waist-Hip Ratio; FMI: Fat Mass Index; LMI: Lean Mass Index; FMR: Fat-to-Muscle Ratio; VFI: Visceral Fat Index.*

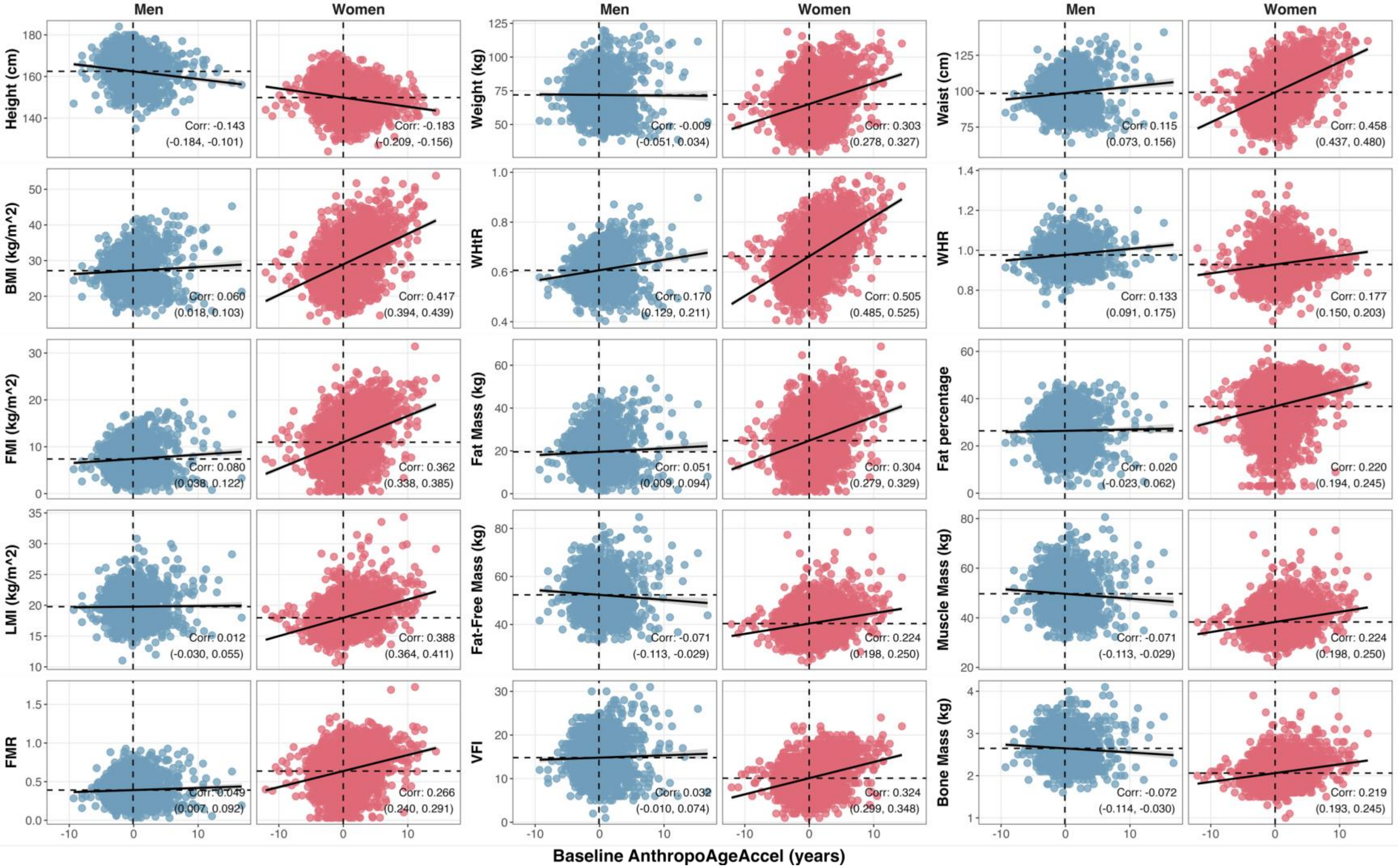

#### FIGURE S16. Resurvey body composition vs Resurvey AnthropoAgeAccel

Scatter plots showing resurvey anthropometric/bioimpedance measurements (x-axis) vs. resurvey AnthropoAgeAccel (y-axis), by sex. These plots showcase the non-linear associations between body composition and AnthropoAgeAccel at resurvey. Non-linearity was plotted using LOESS regression, and its significance was assessed through linear models with restricted cubic splines (4 knots). Vertical dotted lines represent sex-specific means for each variable, while horizontal ones represent AnthropoAgeAccel = 0. *BMI: Body Mass Index; WHtR: Waist-to-Height Ratio; WHR: Waist-Hip Ratio; FMI: Fat Mass Index; LMI: Lean Mass Index; FMR: Fat-to-Muscle Ratio; VFI: Visceral Fat Index.*

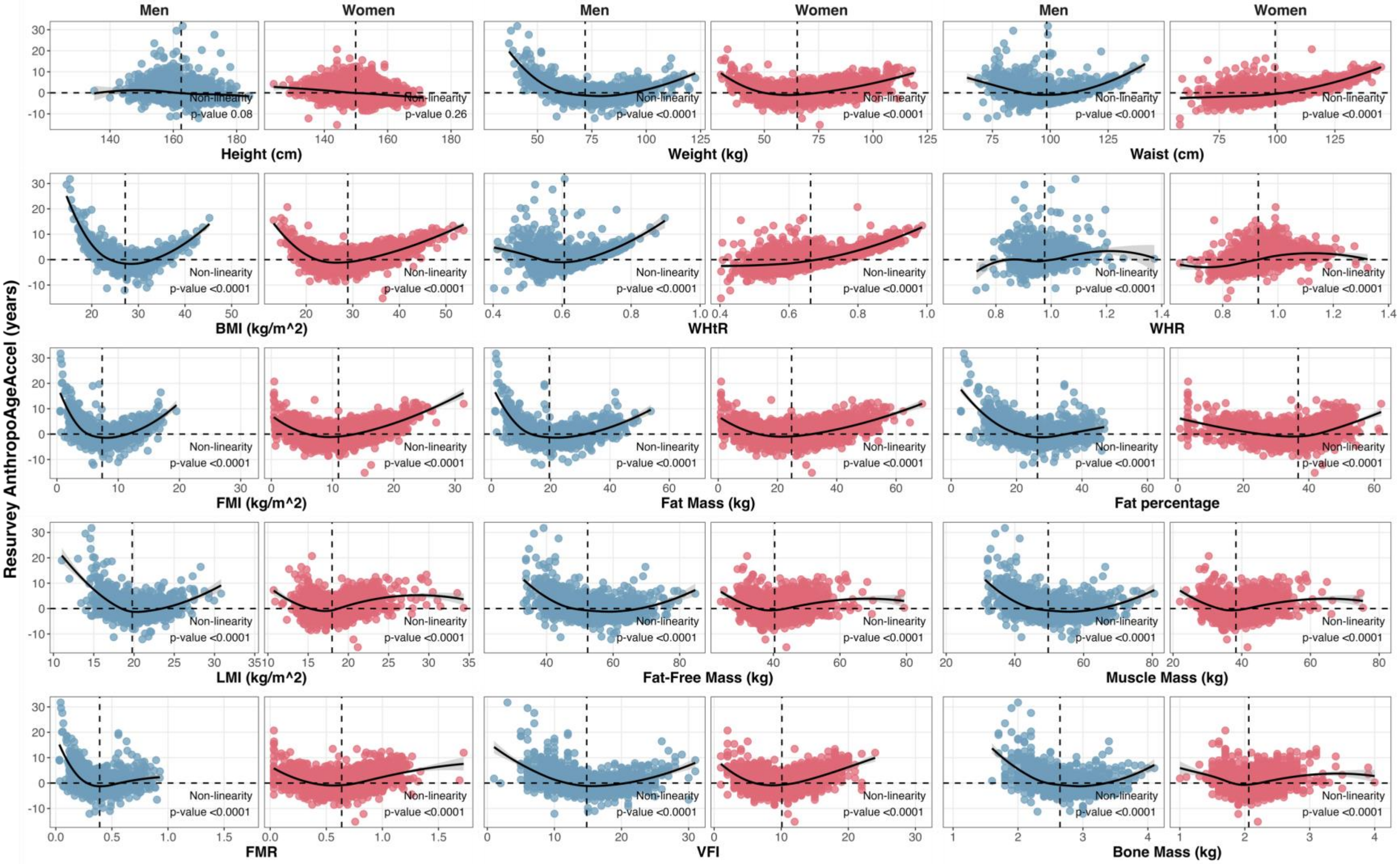
